# How much of the Black–White mortality gap Phenotypic Age accounts for in race-specific linear Cox models depends on fewer than 100 adults with extreme scores

**DOI:** 10.64898/2026.12.18.26370933

**Authors:** Michael J. Ireland

## Abstract

**Purpose:** Black Americans had 1.63 million excess deaths in 1999–2020, and studies credit part of the gap to biological ageing by adding clocks to mortality models, sometimes with race-specific (interaction) slopes. How far do extreme scores drive it?

**Methods:** In 18,927 non-Hispanic Black and White adults in the National Health and Nutrition Examination Survey 1999–2010, survey-weighted Cox models entered the Phenotypic Age marker score as common or race-specific lines or curves, refitted without the top 0.1% to 2.5% of scores.

**Results:** Of an age- and sex-standardised 10-year difference of 24.6 deaths per 1,000, race-specific lines left 13.7 and curves 2.4, a paired shape contrast of 11.3 (95% interval 6.9, 14.9). Removing the 19 highest scores halved it to 5.5 (2.4, 8.3), and removing 95 cut it to 2.5 (1.4, 4.0), while common lines barely moved. Logistic models gave 3.0 (1.0, 5.5), but held-out fit favoured Cox curves. Without the red cell distribution width term, curves removed 27% rather than 90%. Two short-tailed clocks gave −0.9 and −0.1.

**Conclusions:** In race-specific linear Cox models, fewer than 100 adults set how much of the gap Phenotypic Age accounts for. Investigators and reviewers should report the paired shape contrast with an influence series.

## Introduction

Black Americans had 1.63 million excess deaths relative to White Americans between 1999 and 2020 [1], and closing the excess risk would add an estimated 0.48 years to US life expectancy for women and 0.77 years for men [2]. One proposed explanation is accelerated biological ageing, the weathering account in which cumulative adversity wears down many body systems at once [3]. In the Third National Health and Nutrition Examination Survey (NHANES III), Levine and Crimmins reported that adding a 10-marker Klemera–Doubal biological age moved the Black–White mortality hazard ratio from 1.46 to 0.97, which they read as accelerated ageing accounting for the excess [4]. In the Health and Retirement Study, blood-chemistry measures of biological ageing mediated 60% to 95% of the Black–White difference in mortality risk, 60% for blood-chemistry PhenoAge [5]. In linear interaction models a 22-marker biological age was less strongly associated with health outcomes in non-Hispanic Black than in White adults, which its authors read as resilience or as markers missing group-specific risk [6], and in NHANES each year of Phenotypic Age carried a mortality hazard ratio of 1.07 in Black against 1.09 in White adults [7]. Evidence reviewers weighing explanations for the excess deaths can take the percentage a model removes for the share that faster ageing explains, and a shallower slope for a weaker clock.

Graf and colleagues also showed that these percentages depend on an assumption. When the association between biological age and the outcome was allowed to differ between Black and White adults, mediation estimates fell by between almost nothing and as much as half [5]. A separate straight line for each group still assumes that each further score year carries the same increment in log hazard across the whole score range. If mortality rises more steeply at some scores than at others, a fitted slope depends on where each group’s scores lie and how far their upper tail extends, so two groups with similar underlying curves can return different slopes, an omitted nonlinear effect appearing as an interaction [8]. In NHANES adults seropositive for herpes simplex virus, Phenotypic Age acceleration had hazard ratios per 5 years of 1.14 below and 1.68 above a turning point [9]. Regression-based estimates of disparity reduction perform best only when their linearity assumption holds [10]. Nonparametric decompositions avoid assuming a functional form [11], but they still separate group differences in a factor’s distribution from group differences in its effect, so whether a clock’s association differs by race remains a modelling choice. Recent NHANES mediation analyses of epigenetic clocks entered the clocks as linear terms only [12], and the share a clock accounts for also depends on the reference population, the index-number problem of decomposition [13–18].

Phenotypic Age, a clinical clock built from nine routine blood tests [7, 19], suits this question. Its markers include creatinine and glucose, whose distributions have long right tails, and some of its markers differ by race for reasons other than ageing, such as creatinine at a given kidney function [20, 21] and red and white cell indices with iron status and ancestry-linked traits [22, 23].

This study estimated how much the Black–White 10-year mortality difference remaining after adjustment for the Phenotypic Age marker score depends on fitting lines rather than curves, whether the adults with the most extreme scores drive that dependence, and whether clocks whose scores lack a long tail show it.

Replacing race-specific lines with curves moved the remaining difference from 13.7 to 2.4 deaths per 1,000, a paired shape contrast of 11.3 (6.9, 14.9). Removing the 19 highest scores halved that contrast and removing 95 cut it to 2.5, while common lines barely moved. Most of what the curves removed ran through the red cell distribution width and creatinine terms, and two short-tailed clocks in the same adults gave paired shape contrasts within 1 per 1,000 of zero. The mechanism, an omitted nonlinearity read as an interaction, is known [8], and this study measures what it does to a published practice and turns it into a reporting check.

## Methods

### Study population

Public NHANES files for 1999–2010 were linked to the National Center for Health Statistics (NCHS) 2019 public-use mortality file. The primary population comprised 18,927 non-Hispanic Black and non-Hispanic White adults aged 20 years or over, examined, not recorded as pregnant, with all nine Phenotypic Age markers and eligible for mortality linkage (Supplementary Tables A1 to A3). Race and Hispanic origin were self-reported, and race here marks social position and exposure. Estimates used combined examination weights with the survey strata and primary sampling units. Follow-up ran from examination to death or 120 months. NHANES protocols were approved by the NCHS Research Ethics Review Board, and participants gave written informed consent. This analysis of de-identified public data needed no further approval.

### Clock and score

Phenotypic Age combines albumin, creatinine, glucose, log C-reactive protein, lymphocyte percentage, mean cell volume, red cell distribution width, alkaline phosphatase and white cell count with fixed published weights, the corrected glucose coefficient and the divisor 0.09165 printed in the 2019 correction [7, 19, 24]. The marker score is the sum of the nine marker terms, in years, without the constant and age term, and age enters every model separately. With a common score term this fit is the same as for Phenotypic Age or its acceleration. Race-specific terms on the age-inclusive clock also carry a race × age term, so that clock was analysed separately.

### Mortality models

The estimand is the marginal standardised 10-year risk difference, Black minus White, in deaths per 1,000. Every model was a survey-weighted Cox model with a baseline hazard for each race and age and sex terms. The common linear model added one score term, and the race-specific linear model added score × Black. The flexible models replaced the score term with a second-degree fractional polynomial, entered once (common flexible) or with each term × Black (race-specific flexible). Risks for every adult under each race’s baseline and score function were averaged over the whole sample, Black adults and White adults, and each model’s percentage of the age- and sex-standardised difference removed was computed under each standard. The paired shape contrast is the race-specific linear minus the race-specific flexible remaining difference, computed within each bootstrap replicate. Equality of the race-specific linear slopes and of the flexible curves was tested with Wald tests using the bootstrap covariance of the coefficients. No analysis was pre-registered. The influence series and the score-composition, link and follow-up-period analyses were added to explain the paired shape contrast.

### Flexible form, influence and other clocks

The flexible family was chosen on held-out log loss, predicting each 1999–2008 cycle from models fitted to the others with fractional polynomial powers re-chosen in each training set, against restricted cubic splines with six or seven knots and splines on the log or rank-normal score (Supplementary Table E10). The primary powers were then chosen by partial likelihood in the whole 1999–2010 sample. The same scheme compared Cox models with 10-year binary models under logit and complementary log–log links. To measure the influence of extreme scores, the highest 0.1%, 0.5%, 1% and 2.5% of scores were removed in turn from fitting and averaging with the flexible terms fixed, and the highest 1% from fitting or averaging alone. Each marker term was also dropped from the score in turn. Eight-marker Klemera–Doubal age (its marker sum without the age term) and homeostatic dysregulation (the log distance of the same markers from a young reference group) were trained in NHANES III and analysed by the same procedure in the same 1999–2010 adults [25]. Adults with estimated glomerular filtration rate (eGFR) below 15 mL/min/1.73 m², from creatinine recalibrated as NCHS recommends [20], were excluded in a sensitivity analysis. The score uses creatinine as released, the form the public files supply, and recalibrated creatinine was a further sensitivity analysis. Survey-weighted logistic and complementary log–log models for death within 10 years in 1999–2008, when every survivor had complete follow-up, were compared with Cox models in the same adults. Further diagnostics varied tie handling, age adjustment and follow-up period, tested proportional hazards and omitted each primary sampling unit in turn (Supplementary Tables A4 and E9). As a boundary, the models were refitted in NHANES III for the Levine–Crimmins 10-marker Klemera–Doubal age (Table 3, Supplementary Tables C1, C2 and E3) [4].

### Statistics

Intervals are 2.5th and 97.5th percentiles of 2,000 survey bootstrap replicates that resample primary sampling units within strata with the Rao–Wu rescaling, paired across models, with every model refitted in each replicate. For prediction, the replicates resample the held-out losses with the fitted models fixed. Analyses used R 4.5.3, and the programs in the supplementary code run end to end from the public files.

## Results

### Participants

Of 21,614 eligible Black and White adults interviewed in 1999–2010, 20,459 were examined and 18,927 formed the primary population, 5,226 Black adults with 715 deaths within 10 years and 13,701 White adults with 2,623 deaths (Table 1). Black adults were younger, and their weighted Kaplan–Meier 10-year risk was 98 deaths per 1,000 against 114 for White adults (Supplementary Table A3).

**Table 1.**
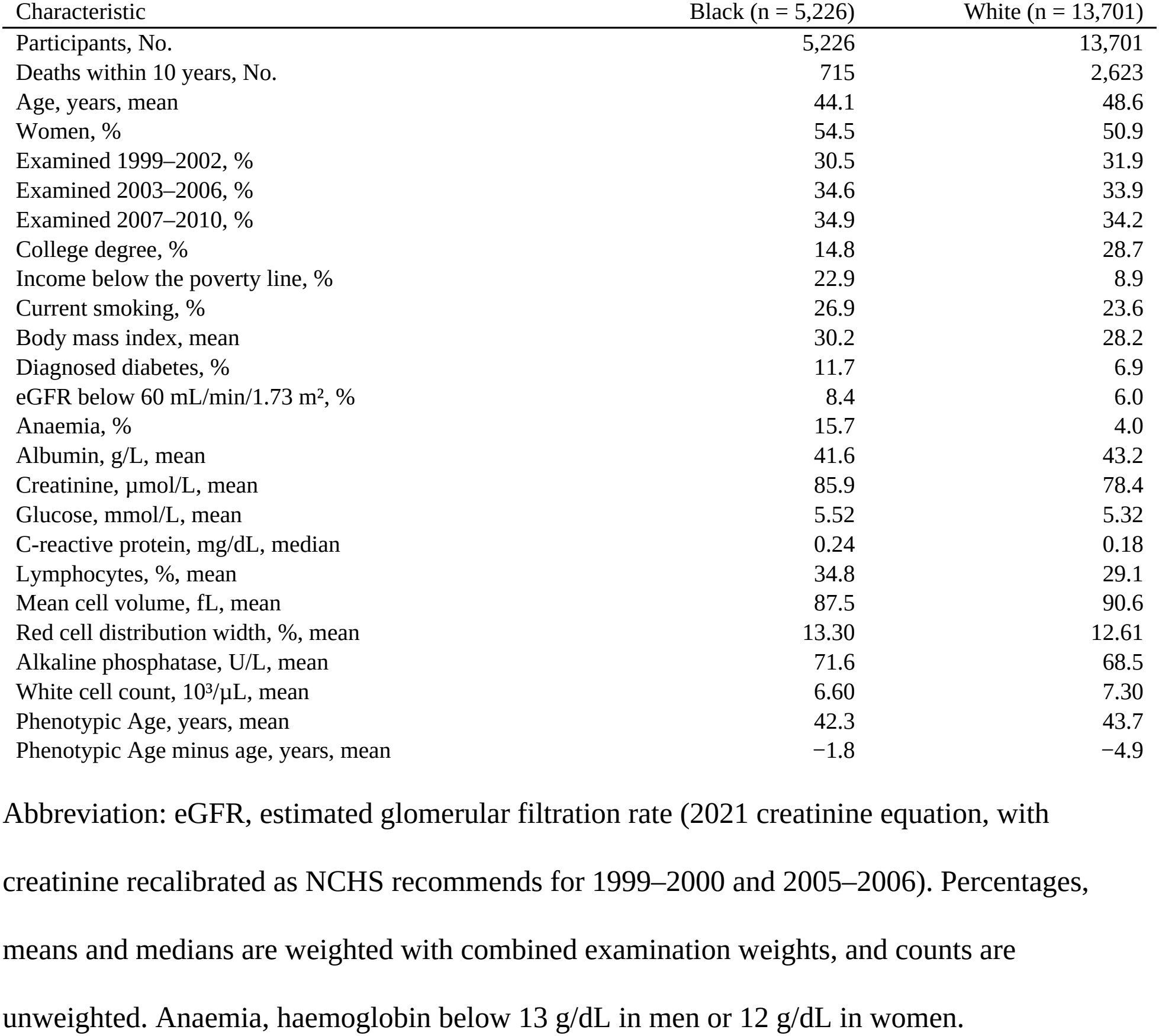
Characteristics of 18,927 Non-Hispanic Black and Non-Hispanic White Adults by Race, US National Health and Nutrition Examination Survey, 1999–2010.

### Remaining Black–White difference

Standardising for age and sex reversed the crude difference to a 10-year Black–White risk difference of 24.6 (16.0, 34.9) deaths per 1,000 (Table 2, Fig. 1a). With common associations, lines left −1.7 (−10.8, 7.9) and curves −2.6 (−10.8, 5.8). With race-specific associations, lines left 13.7 (3.6, 23.7), removing 45% (29, 79) of the age- and sex-standardised difference, and curves left 2.4 (−6.5, 12.2), removing 90% (63, 138). The paired shape contrast was 11.3 (6.9, 14.9). Standardised to Black adults it was 5.4 (2.0, 7.7) and to White adults 12.2 (7.2, 16.2). The fitted linear slope was 0.022 log hazard per score year in Black and 0.045 in White adults (difference −0.023 (−0.032, −0.012)), whereas the race-specific curves differed less clearly (P = 0.056). With each of the nine marker terms dropped in turn, the red cell distribution width term stood out (Supplementary Table E12). Without it, race-specific curves left 17.9 (9.1, 27.4) (27% removed), against 7.9 (68%) without creatinine, the next largest, and at most 5.7 (77%) without any other term. Without both, they left 26.7 (18.4, 36.4) (−8% removed).

**Fig. 1.**
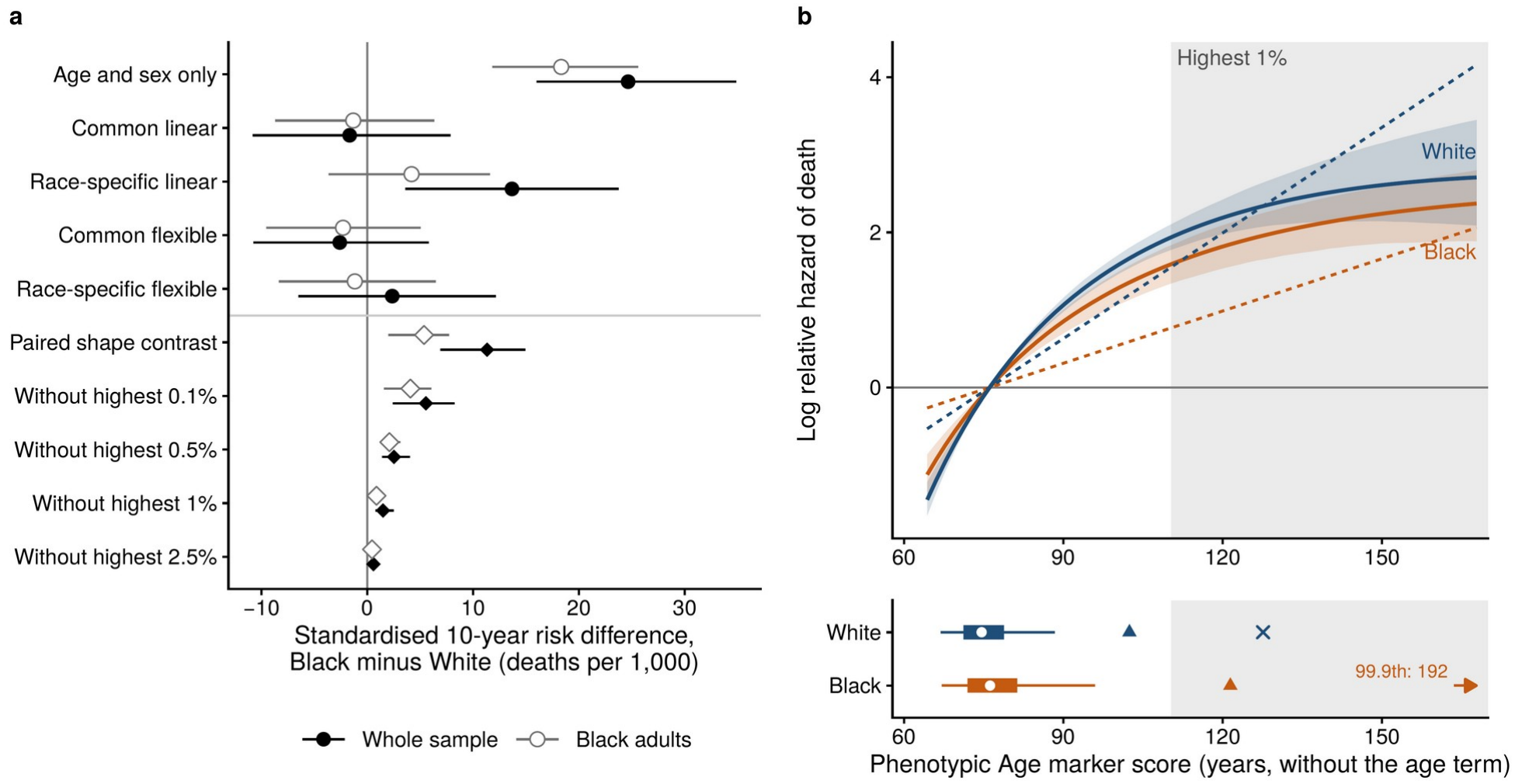
Phenotypic Age marker score and the Black–White 10-year mortality difference, US National Health and Nutrition Examination Survey, 1999–2010. **a** Standardised risk difference remaining after age and sex alone and after four score models, standardised to the whole sample and to Black adults, and the paired shape contrast (race-specific lines minus race-specific curves, diamonds) with all adults and with the highest 0.1% to 2.5% of scores removed from fitting and averaging. **b** Fitted log relative hazard of death by race in the race-specific fractional polynomial model (solid) and the race-specific linear model (dashed), relative to the median score and drawn from the 1st to the 99.9th percentile of the pooled score, with the highest 1% shaded and the score distribution by race beneath (median, interquartile range, 5th to 95th percentiles, 99th percentile as a triangle and 99.9th as a cross or, beyond the axis, an arrow). Bars and bands are 95% intervals from 2,000 paired survey bootstrap replicates

**Table 2.** Black–White 10-Year Risk Difference Remaining After Adjustment for the Phenotypic Age Marker Score in Five Survey-Weighted Cox Models, by Reference Population, Non-Hispanic Black and Non-Hispanic White Adults, US National Health and Nutrition Examination Survey, 1999–2010.

| Model | Whole sample: remaining per 1,000 | Whole sample: removed, % | Black adults: remaining per 1,000 | Black adults: removed, % | White adults: remaining per 1,000 | White adults: removed, % |
|---|---|---|---|---|---|---|
| Age and sex only | 24.6 (16.0, 34.9) |  | 18.3 (11.8, 25.6) |  | 25.6 (16.6, 36.1) |  |
| Common linear | −1.7 (−10.8, 7.9) | 107 (76, 166) | −1.3 (−8.7, 6.3) | 107 (74, 170) | −1.7 (−11.1, 8.1) | 107 (76, 165) |
| Race-specific linear | 13.7 (3.6, 23.7) | 45 (29, 79) | 4.2 (−3.6, 11.6) | 77 (52, 129) | 15.1 (4.5, 25.6) | 41 (27, 74) |
| Common flexible | −2.6 (−10.8, 5.8) | 111 (82, 164) | −2.3 (−9.6, 5.0) | 113 (79, 176) | −2.6 (−11.0, 5.9) | 110 (82, 163) |
| Race-specific flexible | 2.4 (−6.5, 12.2) | 90 (63, 138) | −1.2 (−8.4, 6.5) | 106 (74, 168) | 2.9 (−6.4, 13.0) | 89 (62, 136) |
| **Paired contrasts** |  |  |  |  |  |  |
| Race-specific minus common, linear | 15.3 (8.6, 19.5) |  | 5.5 (2.7, 7.7) |  | 16.8 (9.4, 21.4) |  |
| Race-specific minus common, flexible | 5.0 (1.0, 9.5) |  | 1.1 (0.2, 2.3) |  | 5.5 (1.1, 10.6) |  |
| Difference between those two contrasts | 10.4 (3.8, 14.5) |  | 4.4 (1.8, 6.2) |  | 11.3 (4.0, 15.7) |  |
| Paired shape contrast | 11.3 (6.9, 14.9) |  | 5.4 (2.0, 7.7) |  | 12.2 (7.2, 16.2) |  |
| **Wald tests** | χ<sup>2</sup> (df) | P |  |  |  |  |
| Equal linear slopes | 18.5 (1) | <0.001 |  |  |  |  |
| Equal flexible curves | 5.8 (2) | 0.056 |  |  |  |  |

Deaths per 1,000, Black minus White, standardised to the stated population. Removed, the reduction from the age-and-sex model as a percentage of its risk difference. Every model has a baseline hazard for each race and terms for age and sex. Linear models enter the marker score as one term and flexible models as a second-degree fractional polynomial. Race-specific models add the score terms × Black. Paired shape contrast, race-specific linear minus race-specific flexible. Wald tests use the bootstrap covariance of the coefficients. Intervals (95%) are percentiles of 2,000 paired survey bootstrap replicates.

### Influence of the highest scores

Removing the 19 adults with the highest 0.1% of scores halved the paired shape contrast to 5.5 (2.4, 8.3), and removing the highest 0.5% (95 adults), 1% (190) and 2.5% (474) left 2.5 (1.4, 4.0), 1.5 (0.8, 2.5) and 0.6 (0.1, 1.1) (Table 3, Supplementary Table E2). Across these cuts race-specific lines fell from 13.7 to 4.3, while common lines stayed between −1.9 and 0.5 and race-specific curves between 2.4 and 3.7. Removing the highest 1% from averaging alone left 12.2 (7.3, 16.0). Most of the highest 1% had eGFR below 15 or red cell distribution width of 15% or more (Supplementary Table E2). Excluding the 57 adults with eGFR below 15 left a paired shape contrast of 4.6 (1.8, 7.0). Without the highest 1% the linear slope difference was −0.018 (−0.029, −0.008), and the race-specific curves differed (P = 0.023).

**Table 3.** Influence of the Highest Scores, Other Clocks, Kidney Function and Link: the Paired Shape Contrast, US National Health and Nutrition Examination Survey.

| Analysis and quantity | Whole sample | Black adults |
|---|---|---|
| **a. 1999–2010, highest scores removed from fitting and averaging** |  |  |
| All adults | 11.3 (6.9, 14.9) | 5.4 (2.0, 7.7) |
| Highest 0.1% removed (19 adults) | 5.5 (2.4, 8.3) | 4.1 (1.6, 6.1) |
| Highest 0.5% removed (95 adults) | 2.5 (1.4, 4.0) | 2.1 (1.2, 3.1) |
| Highest 1% removed (190 adults) | 1.5 (0.8, 2.5) | 0.9 (0.3, 1.5) |
| Highest 2.5% removed (474 adults) | 0.6 (0.1, 1.1) | 0.4 (0.1, 0.9) |
| Highest 1% removed from averaging only | 12.2 (7.3, 16.0) | 8.3 (5.3, 10.2) |
| Highest 1% removed from fitting only (extrapolation) | 1.1 (−0.3, 3.0) | −0.7 (−4.3, 3.6) |
| **b. 1999–2010, three clocks in the same adults** (n = 18,117; 3,147 deaths) |  |  |
| Phenotypic Age marker score: paired shape contrast | 10.8 (6.3, 14.6) | 5.2 (2.0, 7.4) |
| Phenotypic Age marker score: without its highest 1% | 1.4 (0.7, 2.3) | 0.9 (0.4, 1.5) |
| Klemera–Doubal marker sum: paired shape contrast | −0.9 (−1.7, −0.3) | 0.0 (−0.4, 0.5) |
| Klemera–Doubal marker sum: without its highest 1% | 0.0 (−0.6, 0.8) | −0.1 (−0.4, 0.2) |
| Homeostatic dysregulation (log): paired shape contrast | −0.1 (−1.6, 1.0) | 0.9 (−0.2, 2.0) |
| Homeostatic dysregulation (log): without its highest 1% | −0.2 (−0.5, 0.2) | 0.2 (0.0, 0.6) |
| **c. 1999–2010, excluding 57 adults with creatinine-based eGFR below 15** (n = 18,870) |  |  |
| Race-specific linear, remaining | 7.3 (−1.4, 16.5) | 1.3 (−6.0, 8.7) |
| Race-specific flexible, remaining | 2.7 (−6.4, 12.9) | −1.0 (−8.3, 6.5) |
| Paired shape contrast | 4.6 (1.8, 7.0) | 2.3 (0.8, 3.6) |
| **d. 1999–2010, age-inclusive Phenotypic Age as the score** (n = 18,927) |  |  |
| Paired shape contrast | 8.8 (4.0, 11.6) | 6.5 (3.6, 8.8) |
| Without its highest 1% | −1.4 (−3.1, 0.3) | −0.2 (−1.0, 0.6) |
| **e. 1999–2008, same adults, paired shape contrast by model** (n = 15,243; 2,767 deaths) |  |  |
| Cox | 11.8 (6.3, 15.9) | 5.9 (1.9, 8.4) |
| Complementary log–log, death within 10 years | 11.6 (4.8, 15.8) | 3.8 (−1.5, 6.7) |
| Logistic, death within 10 years | 3.0 (1.0, 5.5) | −1.2 (−2.7, 0.4) |
| Complementary log–log minus logistic | 8.6 (3.3, 11.4) | 5.0 (0.0, 7.3) |
| Cox minus complementary log–log | 0.2 (−0.4, 3.1) | 2.1 (0.4, 6.6) |
| **f. NHANES III, rebuilt 10-marker Klemera–Doubal age** (n = 7,984; 1,633 deaths) |  |  |
| Paired shape contrast | 0.1 (−3.1, 2.8) | −0.5 (−2.3, 2.0) |
| **g. 1999–2008, leave-one-cycle-out prediction of 10-year death** (n = 15,243) | Log loss × 1,000 | Brier score × 1,000 |
| Race-specific flexible minus race-specific linear | −3.52 (−5.45, −1.75) | −0.365 (−0.750, 0.027) |
| Race-specific flexible minus common flexible | 0.06 (−0.10, 0.22) | 0.014 (−0.035, 0.063) |
| Complementary log–log minus logit, race-specific lines | 2.17 (0.57, 3.98) |  |
| Complementary log–log minus logit, race-specific curves | −0.67 (−1.75, 0.39) |  |

Abbreviation: eGFR, estimated glomerular filtration rate (mL/min/1.73 m<sup>2</sup>). Blocks a to f are deaths per 1,000, Black minus White, defined as in Table 2. Highest scores are above the stated unweighted percentile, and removed scores leave the flexible terms unchanged. In block g negative differences favour the first model, and the link rows use 10-year binary models. Intervals (95%) are percentiles of 2,000 paired survey bootstrap replicates (block g with the fitted models held fixed).

### Flexible forms

The fractional polynomial had the lowest held-out log loss, −0.20 (−0.69, 0.29) × 10^−3^ against the six-knot spline, and every flexible form beat race-specific lines (Supplementary Table E10). Above the 99th percentile, observed 10-year risk in 1999–2008 was 550 deaths per 1,000 for 86 Black adults, against withheld-cycle predictions of 386 with lines and 487 with the fractional polynomial. Across the five flexible forms the paired shape contrast ranged from 11.3 to 11.8, with 11.7 to 11.8 for the four spline forms, and from 1.5 to 2.2 without the highest 1%.

### Other clocks and creatinine

In the 18,117 adults with all markers of three clocks, the Phenotypic Age marker score had a long right tail (skewness 3.7), unlike Klemera–Doubal age (1.0) and homeostatic dysregulation (0.5). The paired shape contrast was 10.8 (6.3, 14.6) for Phenotypic Age, −0.9 (−1.7, −0.3) for Klemera–Doubal age and −0.1 (−1.6, 1.0) for homeostatic dysregulation (Table 3, Supplementary Table E11). With curves, Klemera–Doubal age left 16.4 and homeostatic dysregulation 11.6 of the 24.7 deaths per 1,000, against 4.0 for Phenotypic Age. For the age-inclusive Phenotypic Age the contrast was 8.8 (4.0, 11.6), and −1.4 (−3.1, 0.3) without its highest 1%. With recalibrated creatinine in the Phenotypic Age score the paired shape contrast was 11.4 (7.1, 15.0).

### Link function and prediction

In 15,243 adults examined in 1999–2008, the paired shape contrast was 11.8 (6.3, 15.9) with Cox models, 11.6 (4.8, 15.8) with complementary log–log models of death within 10 years and 3.0 (1.0, 5.5) with logistic models (Table 3). On held-out log loss the logit link beat the complementary log–log link with race-specific lines (complementary log–log minus logit 2.17 (0.57, 3.98) × 10⁻³) but not with race-specific curves (−0.67 (−1.75, 0.39)), and Cox curves had the lowest loss of all (Supplementary Table E5). Common and race-specific curves predicted equally well (0.06 (−0.10, 0.22) × 10⁻³) yet in the same adults left gaps 5.1 (0.2, 10.4) per 1,000 apart. Schoenfeld tests flagged age in both race-specific models and the curves’ common score terms, but not the score × Black terms (Supplementary Table A4). With every coefficient allowed to differ between years 0–5 and 5–10 the contrast was 10.9, and it stayed between 9.4 and 12.2 across tie handling, splines, race-varying age and sex terms and each primary sampling unit omitted (Supplementary Tables A4 and E9).

## Discussion

Accounts of the 1.63 million excess Black deaths that invoke accelerated ageing rest on how much of the gap a clock-adjusted model removes and on whether the clock’s slope differs by race. In these adults, race-specific (interaction) lines left 13.7 deaths per 1,000 of the 10-year difference and race-specific curves 2.4, 45% against 90% removed. The 19 adults with the highest scores accounted for half of the paired shape contrast and fewer than 100 for most of it, through their pull on the fitted lines rather than on the average. Common lines, the practice Levine and Crimmins used [4], barely moved without those adults, so the problem belongs to race-specific linear terms. Most of the highest scorers had kidney-failure-range eGFR or very high red cell distribution width, which may reflect illness rather than faster ageing.

The shallower linear slope in Black adults, which Liu and colleagues’ subgroup hazard ratios also show [7], remained without the highest 1%, and the race-specific curves differed more clearly without those adults (P = 0.023) than with them (P = 0.056). The racial difference in association is not a tail artefact, but the tail sets how far a straight line misstates the gap, so readings of race-specific slopes as resilience or missing risk [6] need the flexible check first. Fig. 1b shows how: log hazard rose steeply at low and middle scores and flattened at high scores, where Black adults were overrepresented, so a line fitted to each group bent towards those adults and credited the score with less of the gap.

What the curves removed ran mostly through the red cell distribution width term and next through creatinine, two markers that differ by race for reasons other than ageing [20, 22], and in these surveys creatinine and cystatin C disagreed about Black adults’ kidney function (Supplementary Table B1). Without the red cell distribution width term the curves removed 27% of the gap rather than 90%, far less than without any other single term, and without that term and creatinine they removed none of it. A reviewer who reads a Phenotypic Age percentage as accelerated ageing is therefore reading red cell indices and kidney function in large part.

Klemera–Doubal age and homeostatic dysregulation gave paired shape contrasts within 1 per 1,000 of zero. Neither score has Phenotypic Age’s long right tail, and with curves both left more of the gap than Phenotypic Age did. These decompositions are descriptive, and the percentages are not the disparity reductions that changing clock markers would produce [13, 14].

Prediction could not choose between common and race-specific curves, yet that choice moved the standardised difference by 5.1 per 1,000. Held-out prediction scores each adult under their own group’s model, whereas standardisation applies both fitted functions to the whole population, so predictive accuracy cannot select the disparity estimate. It can select the link among the flexible models, where Cox and complementary log–log models fitted held-out deaths better than the logit, which won only with race-specific lines, a further sign that the lines misfit. Proportional hazards failed for the curves’ score terms (Supplementary Table A4), but letting every coefficient differ between years 0–5 and 5–10 left the contrast at 10.9.

Markers were measured once, race was self-reported, and the analysis covers non-Hispanic Black and White US adults.

A procedure fixed in advance follows, and it has been tested here on three clocks only. (1) Before fitting, fix the flexible form with its knot or power rule and the standard (the whole sample, with each group beside it), and choose the link on held-out fit of the flexible models. (2) Fit common and race-specific models with lines and that form, and report the paired shape contrast with its interval (the supplementary R function paired_shape_contrast() computes it from replicate estimates). (3) Report an influence series that removes the highest 0.1% to 2.5% of scores, and describe who is in it. (4) Evidence reviewers should extract the starting difference, the remaining difference, the reference population, the model and link, the time horizon and the influence series (Supplementary Table E8).

Explanations for the 1.63 million excess deaths among Black Americans increasingly lean on clock-based percentages and race-specific slopes. For Phenotypic Age with race-specific lines, fewer than 100 very sick adults decide what the model reports, and the influence series shows reviewers how much of a clock-based percentage to set aside before weighing accelerated ageing against other explanations.

## Supporting information

Analysis Code

## Acknowledgements

None.

## CRediT authorship contribution statement

Michael J. Ireland: Conceptualization, Methodology, Software, Formal analysis, Data curation, Visualization, Writing – original draft, Writing – review and editing.

## Data availability

NHANES and NHANES III data are public. The supplementary code holds the R programs, input checksums and aggregate outputs that reproduce every estimate.

## Declaration of generative AI and AI-assisted technologies in the manuscript preparation process

Claude (Anthropic) was used to assist with R coding and with checking formatting, writing and reported values. The author reviewed all output and takes full responsibility for the content.

