## Supplementary Material for "How much of the Black–White mortality gap Phenotypic Age accounts for in race-specific linear Cox models depends on fewer than 100 adults with extreme scores"

*Annals of Epidemiology*


Michael J. Ireland

Corresponding author: Michael J. Ireland, School of Health, Psychological, and Medical Sciences, University of Southern Queensland, Ipswich, Queensland, Australia. michael.ireland@unisq.edu.au


Contents. Section A, population, score, bootstrap and models, with eligibility and missingness (Table A1), participant flow (Table A2), analytic samples with follow-up and crude risks (Table A3) and proportional-hazards tests (Table A4). Section B, creatinine and cystatin C (Table B1). Section C, the NHANES III Klemera–Doubal rebuild (Tables C1 and C2). Section D, STROBE checklist (Table D1). Section E, the shape of the score’s association with mortality (Tables E1 to E12). The supplementary code holds the R programs that produce every table.

#### Section A. Population, score, bootstrap and models

##### Phenotypic Age and its marker score

Phenotypic Age is $141.50225 + \ln(-0.00553 \times \ln(1 - M)) / 0.09165$, where $M = 1 - \exp(-\exp(xb) (\exp(120\gamma) - 1) / \gamma)$, $\gamma = 0.0076927$ and $xb = -19.9067 + \Sigma b_j x_j + 0.0804 \times age$. Substituting $M$ gives $\ln(1 - M) = -\exp(xb) (\exp(120\gamma) - 1) / \gamma$, so Phenotypic Age = constant + $(\Sigma b_j x_j + 0.0804 \times age) / 0.09165$, with constant $-74.75$. Each marker’s weight in years per unit is $b_j$ / 0.09165. The divisor 0.09165 is the value printed in the 2019 correction to the Phenotypic Age paper (Liu et al., PLoS Med 2019;16:e1002760). Glucose uses the corrected coefficient 0.1953 per mmol/L. The marker score is $\Sigma\ b_j\ x_j\ /\ 0.09165$, Phenotypic Age without its constant and age term. Because age enters every model, a common score term gives the same fit whether the score is the marker score, Phenotypic Age or Phenotypic Age acceleration (the residual of Phenotypic Age on age). Race-specific score terms differ: a race × Phenotypic Age term carries a race × age term with it, so Table E7 reports the age-inclusive clock separately.

#### Population, weights and follow-up

The primary population (18,927 adults, 3,338 deaths within 10 years) used combined examination weights: four-year weights × 4/12 for 1999–2002 and two-year weights × 2/12 thereafter. Ten-year follow-up was censored at 120 months, and four participants with zero months of follow-up were given half a month.

#### Bootstrap

Every interval comes from 2,000 replicates that resample primary sampling units within strata with the Rao–Wu rescaling. In a stratum with $n_h$ units, $n_h - 1$ units are drawn with replacement, and each unit’s weight is multiplied by the number of times it was drawn times $n_h/(n_h - 1)$. With two units per stratum, one unit is drawn and its weight doubled. Every 1999–2010 stratum holds at least two units. Models compared within a sample share replicates, so contrasts between them are paired. Two NHANES III pseudo-strata held a single pseudo-unit among the analytic adults and were merged with the adjacent stratum.

#### Models

The five Cox models, the standardisation and the paired shape contrast are defined in the main text. Each race’s baseline cumulative hazard at 120 months is a weighted Breslow estimate from that race’s adults with their own linear predictor, after a fit with Efron’s tie correction (Table E9, panel d, refits with consistent tie handling). The Levine–Crimmins specification is a Cox model with race as a covariate and one baseline hazard, age, sex and the score, in NHANES III over 216 months with accidental deaths censored.

**Table A1. Eligibility and Missingness by Race, Non-Hispanic Black and Non-Hispanic White Adults, NHANES 1999–2010**

| Step or item | Black | White | All |
|---|---:|---:|---:|
| Black or White, aged 20 or over, not recorded as pregnant, interviewed 1999–2010, No. | 6,207 | 15,407 | 21,614 |
| Examined (positive examination weight), No. | 5,944 | 14,515 | 20,459 |
| All nine Phenotypic Age markers, No. | 5,230 | 13,718 | 18,948 |

| Step or item | Black | White | All |
| --- | ---: | ---: | ---: |
| Eligible for mortality linkage (primary population), No. | 5,226 | 13,701 | 18,927 |
| Missing among examined, %: albumin | 11.3 | 5.1 | 6.9 |
| Missing among examined, %: creatinine | 11.3 | 5.1 | 6.9 |
| Missing among examined, %: glucose | 11.3 | 5.1 | 6.9 |
| Missing among examined, %: C-reactive protein | 10.3 | 4.5 | 6.2 |
| Missing among examined, %: lymphocyte % | 9.7 | 4.2 | 5.8 |
| Missing among examined, %: mean | 9.0 | 4.0 | 5.4 |

| Step or item | Black | White | All |
| --- | ---: | ---: | ---: |
| cell volume | | | |
| Missing among examined, %: red cell distribution width | 9.0 | 4.0 | 5.4 |
| Missing among examined, %: alkaline phosphatase | 11.3 | 5.1 | 6.9 |
| Missing among examined, %: white cell count | 9.0 | 4.0 | 5.4 |
| Missing among examined, %: any of the nine markers | 12.0 | 5.5 | 7.4 |
| Not eligible among those with all markers, %: mortality linkage | 0.1 | 0.1 | 0.1 |
| Missing in primary population, %: | 0.2 | 0.1 | 0.1 |

| Step or item | Black | White | All |
| :--- | ---: | ---: | ---: |
| education | | | |
| Missing in primary population, %: income-to-poverty ratio | 8.2 | 6.4 | 6.9 |
| Missing in primary population, %: smoking status | 0.2 | 0.1 | 0.1 |
| Missing in primary population, %: body mass index | 2.3 | 2.2 | 2.2 |

Counts are unweighted. Covariates with missing values describe the sample in Table 1 and do not enter the mortality models.

**Table A2. Flow of Participants Into the Analytic Samples by Race, and Adults of Other Race and Ethnicity Groups Excluded**

| Sample | Step | Black | White | All |
| :--- | :--- | ---: | ---: | ---: |
| NHANES 1999–2010 primary | Black or White, aged 20 or over, not recorded as | 6,207 | 15,407 | 21,614 |

| Sample | Step | Black | White | All |
| --- | --- | ---: | ---: | ---: |
| | pregnant, interviewed | | | |
| NHANES 1999–2010 primary | Examined | 5,944 | 14,515 | 20,459 |
| NHANES 1999–2010 primary | All nine Phenotypic Age markers | 5,230 | 13,718 | 18,948 |
| NHANES 1999–2010 primary | Eligible for mortality linkage | 5,226 | 13,701 | 18,927 |
| Cystatin C 1999–2002 | Primary population 1999–2002 | 1,538 | 4,077 | 5,615 |
| Cystatin C 1999–2002 | Cystatin C measured with positive weight | 726 | 2,256 | 2,982 |
| NHANES III | Black or White, aged 30–89, in the laboratory | 3,569 | 6,106 | 9,675 |

| Sample | Step | Black | White | All |
| --- | --- | ---: | ---: | ---: |
| | file | | | |
| NHANES III | Positive examination weight | 3,510 | 5,808 | 9,318 |
| NHANES III | Eligible for mortality linkage | 3,508 | 5,804 | 9,312 |
| NHANES III | All 10 Klemera-Doubal markers | 2,853 | 5,131 | 7,984 |

| Survey | Excluded group | Adults |
| --- | --- | ---: |
| NHANES 1999–2010 | Mexican American | 6,189 |
| NHANES 1999–2010 | Other Hispanic | 2,078 |
| NHANES 1999–2010 | Other race, including multiracial | 1,289 |
| NHANES III | Mexican American | 3,175 |
| NHANES III | Other | 515 |
| NHANES 1999–2010 | All excluded groups | 9,556 |

| Survey | Excluded group | Adults |
| --- | --- | ---: |
| NHANES III | All excluded groups | 3,690 |

Excluded counts are interviewed adults aged 20 or over and not recorded as pregnant in 1999–2010, and adults aged 30–89 in the NHANES III laboratory file. The 1999–2002 cystatin C sample appears in Table B1.

**Table A3. Every Analytic Sample: Adults, Black Adults, Deaths Within 10 Years, Follow-up and Crude Risks**

| Sample | Adults | Black adults | Deaths | Deaths, Black adults | Used in |
| --- | ---: | ---: | ---: | ---: | --- |
| 1999–2010 primary population | 18,927 | 5,226 | 3,338 | 715 | Tables 1 to 3, Fig. 1, Tables A1, A4, E1, E2, E5 and E7 to E11 |
| 1999–2008, complete 10-year follow-up | 15,243 | 4,281 | 2,767 | 615 | Table 3, Tables E4 to E6 and E8 |
| 1999–2002 | 2,955 | 720 | 869 | 173 | Table B1 |

| Sample | Adults | Black adults | Deaths | Deaths, Black adults | Used in |
| --- | ---: | ---: | ---: | ---: | --- |
| with cystatin C and iron markers | | | | | |
| NHANES III, Klemera-Doubal sample (10 markers and forced vital capacity) | 7,984 | 2,853 | 1,633 | 450 | Table 3, Tables A4, C1, C2 and E3 |
| NHANES III with cystatin C and iron markers | 4,344 | 1,385 | 1,361 | 349 | Table B1 |

| Sample | Person-years | Crude 10-year risk per 1,000, Black adults | Crude 10-year risk per 1,000, White adults | Crude risk difference per 1,000 |
| --- | ---: | ---: | ---: | ---: |
| 1999–2010 | 173,014 | 98 (90, 107) | 114 (108, 121) | −16.5 (−26.3, −6.9) |
| NHANES III, Klemera-Doubal sample | 72,462 | 131 (117, 144) | 126 (108, 142) | 5.3 (−17.2, 29.0) |

Deaths are within 10 years of examination. Crude risks are survey-weighted Kaplan–Meier estimates without age or sex adjustment. In each sample the median follow-up of survivors was 120 months. Intervals are percentiles of 2,000 survey bootstrap replicates.

**Table A4. Weighted Schoenfeld Tests of Proportional Hazards, P Values**

| Sample and model | Age | Female | Score | Score × Black | Global |
| --- | ---: | ---: | ---: | ---: | ---: |
| 1999–2010, age and sex only, Black adults | 0.902 | 0.964 | | | 0.992 |
| 1999–2010, age and sex | 0.021 | 0.023 | | | 0.009 |

| Sample and model | Age | Female | Score | Score × Black | Global |
| --- | ---: | ---: | ---: | ---: | ---: |
| only, White adults | | | | | |
| 1999–2010, race-specific linear model, Phenotypic Age marker score | 0.007 | 0.101 | 0.701 | 0.757 | 0.051 |
| NHANES III, race-specific linear model, Klemera–Doubal marker sum | 0.009 | <0.001 | 0.789 | 0.924 | <0.001 |
| 1999–2010, race-specific flexible model, Phenotypic | 0.002 | 0.042 | <0.001, <0.001 | 0.450, 0.494 | <0.001 |

| Sample and model | Age | Female | Score | Score × Black | Global |
| --- | --- | --- | --- | --- | --- |
| Age marker score | | | | | |

Tests use the Kaplan–Meier time transform in Cox models with survey weights and a robust variance, without strata, primary sampling units or the bootstrap. The race-specific models have a baseline hazard for each race. Score, the marker score or marker sum (for the flexible model, its two fractional polynomial terms). Table E9 lets every coefficient differ between years 0–5 and 5–10 of follow-up.

#### Section B. Creatinine and cystatin C

##### Methods for Section B

Cystatin C. Stored-serum cystatin C (SSCYST_A and SSCYST_B, 1999–2002, and SSCYSTAT, NHANES III) was calibrated to the IFCC reference as 1.12 × (reported − 0.12) for 1999–2002 and 1.12 × (0.022 + 0.80 × reported) for NHANES III (Selvin et al., Am J Kidney Dis 2013). eGFR from cystatin C used the 2012 CKD-EPI equation, $133 \times \min(\text{Scys}/0.8, 1)^{-0.499} \times \max(\text{Scys}/0.8, 1)^{-1.328} \times 0.996^{\text{age}} \times 0.932$ (if female). Cystatin-equivalent creatinine solves the 2021 creatinine equation, $142 \times \min(\text{Scr}/\kappa, 1)^{\alpha} \times \max(\text{Scr}/\kappa, 1)^{-1.200} \times 0.9938^{\text{age}} \times 1.012$ (if female), with $\kappa$ 0.7 (women) or 0.9 (men) and $\alpha$ −0.241 or −0.302, for the creatinine that returns the cystatin C eGFR. With r the ratio of that eGFR to $142 \times 0.9938^{\text{age}} \times 1.012$ (if female), $\text{Scr} = \kappa \times r^{1/\alpha}$ when $r \geq 1$ and $\kappa \times r^{-1/1.2}$ otherwise. The result was returned to each survey’s reported creatinine scale (1999–2000, standard = 1.013 × reported + 0.147 mg/dL; NHANES III, standard

= 0.960 × reported − 0.184 mg/dL; 2001–2002 needed no correction) and entered the clock with the published creatinine weight. The cystatin samples used their own weights (WTSCY4YR and WTCYPEX6). Sampling covered everyone aged 60 years or over, a random quarter of younger participants and all with high creatinine, and the weights restore the parent populations’ age structure, so each survey’s estimates refer to its own population. The two surveys were analysed separately.

**Table B1. Creatinine Term of Phenotypic Age and Estimated Glomerular Filtration Rate With Creatinine and With Cystatin C, NHANES 1999–2002 and NHANES III**

| Quantity | 1999–2002 | NHANES III, aged 30–89 |
| --- | ---: | ---: |
| Creatinine term, measured creatinine, years | 0.97 (0.52, 1.44) | 1.08 (0.80, 1.38) |
| Creatinine term, cystatin-equivalent creatinine, years | −0.02 (−0.61, 0.55) | −0.11 (−0.41, 0.21) |
| Paired change in the creatinine term, years | −0.99 (−1.33, −0.65) | −1.18 (−1.39, −0.99) |
| eGFR from creatinine, mL/min/1.73 $m^2$ | −4.7 (−6.6, −2.8) | −6.9 (−8.2, −5.7) |
| eGFR from cystatin C, mL/min/1.73 $m^2$ | 4.8 (2.9, 6.7) | 2.7 (1.0, 4.4) |
| Paired difference, cystatin | 9.5 (6.7, 12.3) | 9.6 (7.9, 11.3) |

| Quantity | 1999–2002 | NHANES III, aged 30–89 |
| --- | --- | --- |
| minus creatinine eGFR, mL/min/1.73 $m^2$ | | |

Black minus White differences adjusted for age and sex, with the cystatin C weights of each survey, in 2,955 and 4,344 adults. Paired quantities are computed within each of 2,000 survey bootstrap replicates.

#### Section C. NHANES III Klemera–Doubal rebuild

##### Methods for Section C

Non-Hispanic Black and White adults aged 30–89 years, examined, eligible for mortality linkage and with all 10 Klemera–Doubal markers, used examination weights (WTPFEX6), pseudo-strata and pseudo-units. The markers follow Levine and Crimmins, with systolic blood pressure the average of household and examination readings, FEV1 in mL from the examination spirometry and cytomegalovirus IgG serostatus (positive 1, negative 0, indeterminate missing), and the clock was trained once in the analytic sample. The Levine–Crimmins specification used follow-up to 216 months from examination with accidental deaths (leading cause code 4) censored. The shape analyses (Table E3) used 10-year follow-up with all deaths, as in 1999–2010. Forced vital capacity (SPPFVC) entered Cox models in litres in place of a score.

**Table C1. Klemera–Doubal Training Parameters, 7,984 Black and White Adults Aged 30–89 Years, NHANES III**

| Marker (unit) | Intercept | Age slope | Root mean squared error | Correlation with age | Weight (years per unit) |
| --- | ---: | ---: | ---: | ---: | ---: |
| C-reactive protein (ln mg/dL) | −1.335 | 0.004293 | 0.7349 | 0.097 | 0.5307 |
| Creatinine (µmol/L) | 80.71 | 0.3569 | 36.04 | 0.162 | 0.01834 |
| Glycated haemoglobin (%) | 4.879 | 0.0138 | 1.118 | 0.201 | 0.7368 |
| Systolic blood pressure (mm Hg) | 94.6 | 0.6406 | 16.99 | 0.531 | 0.1482 |
| Albumin (g/L) | 42.84 | −0.03458 | 3.417 | −0.166 | −0.1977 |
| Total | 176.4 | 0.6617 | 42.88 | 0.249 | 0.02403 |

| Marker (unit) | Intercept | Age slope | Root mean squared error | Correlation with age | Weight (years per unit) |
| --- | ---: | ---: | ---: | ---: | ---: |
| cholesterol (mg/dL) | | | | | |
| Cytomegalovirus IgG seropositive (0/1) | 0.4455 | 0.006125 | 0.4002 | 0.247 | 2.553 |
| Alkaline phosphatase (U/L) | 64.18 | 0.4018 | 33.77 | 0.194 | 0.02352 |
| FEV1 (mL) | 4442 | −31.24 | 747.4 | −0.571 | −0.003734 |
| Urea nitrogen (mg/dL) | 7.032 | 0.1472 | 5.474 | 0.408 | 0.328 |

Klemera–Doubal age = −2.517 + Σ weight × marker + 0.6734 × age; $s^2_{BA}$ = 99.14. Each marker regressed on age by unweighted least squares in the analytic sample.

**Table C2. Black–White Hazard Ratios in the Levine–Crimmins Specification, NHANES III, Black and White Adults Aged 30–89 Years**

| Model | Hazard ratio for Black adults |
| --- | ---: |
| Age and sex only | 1.41 (1.24, 1.59) |
| Klemera–Doubal age, 10 markers | 1.03 (0.92, 1.17) |
| Without the cytomegalovirus term | 1.08 (0.95, 1.21) |
| FEV1 term alone | 1.09 (0.97, 1.21) |
| Forced vital capacity, L | 1.03 (0.91, 1.17) |
| Race × marker sum, log hazard per year of the marker sum | −0.030 (−0.047, −0.011) |

Abbreviation: FEV1, forced expiratory volume in 1 second. Survey-weighted Cox models with race as a covariate (one baseline hazard), age, sex and the stated score, over 216 months with accidental deaths censored (7,984 adults, 2,902 deaths), the specification in which Levine and Crimmins reported hazard ratios of 1.46 and 0.97. The score is the Klemera–Doubal marker sum without its age term. Intervals are percentiles of 2,000 paired survey bootstrap replicates.

### Section D. STROBE checklist

**Table D1. STROBE Checklist for Cohort Studies**

| Item | Recommendation | Location |
| --- | --- | --- |
| 1 | Design in title or abstract; informative abstract | Title; Abstract |
| 2 | Background and rationale | Introduction, paragraphs 1 to 3 |
| 3 | Objectives | Introduction, paragraph 4 |
| 4 | Study design | Methods, Study population and Mortality models |
| 5 | Setting, dates, follow-up | Methods, Study population; Supplementary Section A |
| 6 | Participants and eligibility | Methods, Study population; Tables A1 to A3 |
| 7 | Variables | Methods, Clock and score, Mortality models; Supplementary Sections A and E |
| 8 | Data sources and | Methods; Supplementary |

| Item | Recommendation | Location |
| --- | --- | --- |
| | measurement | Sections A to C |
| 9 | Bias | Methods, Flexible form, influence and other clocks; Tables E1, E2, E9, E10 and E12 |
| 10 | Study size | Tables A2 and A3 |
| 11 | Quantitative variables | Methods, Clock and score; Supplementary Sections A and E |
| 12 | Statistical methods, missing data, sampling design, sensitivity analyses | Methods; Supplementary Sections A and E; Tables E1 to E12 |
| 13 | Participants at each stage | Results, Participants; Tables A2 and A3 |
| 14 | Descriptive data, missingness and follow-up (person-years) | Table 1; Results, Participants; Tables A1 and A3 |
| 15 | Outcome data | Results, Participants; Table A3 |

| Item | Recommendation | Location |
| --- | --- | --- |
| 16 | Unadjusted (crude risks, Table A3) and adjusted estimates with precision | Tables 2 and 3; Fig. 1; Tables E1 to E12 |
| 17 | Other analyses | Tables A4, B1, C1 and C2 |
| 18 | Key results | Discussion, paragraph 1 |
| 19 | Limitations | Discussion, paragraph 5 |
| 20 | Interpretation | Discussion |
| 21 | Generalisability | Discussion, paragraph 5 |
| 22 | Funding | Funding |

#### Section E. Shape of the score’s association with mortality

##### Methods for Section E

Flexible score functions. The primary flexible form is a second-degree fractional polynomial of the score divided by 100, with powers from {−2, −1, −0.5, 0, 0.5, 1, 2, 3} (0 meaning the logarithm, and a repeated power entering as $u^p$ and $u^p \log u$) chosen by the partial likelihood of the common-curve Cox model and then fixed across replicates. The powers chosen in the primary population (−1, −0.5) were kept for the marker score in its eGFR and 1999–2008 subsamples, and other scores had powers chosen in their own sample by the same rule. In withheld-cycle prediction the powers were re-chosen within each set of training cycles, where they varied (−2, 3 without 1999–2000; −1, 0.5 without 2001–2002; −2, 3 without 2003–2004; −2, −2 without 2005–2006; −2, 3 without 2007–2008). Four other forms were compared (Table E10): a restricted cubic spline with knots at the 1st, 25th, 50th, 75th, 95th and 99th unweighted percentiles, the same with an extra knot at the 99.5th percentile, and that knot rule on the log of the score minus its minimum plus 1 or on normal scores of its ranks. The fractional polynomial had the lowest withheld-cycle log loss for both flexible models and became the primary form. Scores that are not all positive (the Klemera–Doubal marker sum) were shifted to start just above zero and divided by a power of 10.

Standardisation and contrasts. Risk differences are standardised with each race’s own score function and baseline. The paired shape contrast is race-specific lines minus race-specific curves within each replicate. Wald tests use the covariance of the coefficients across the bootstrap replicates and a chi-square reference. The eGFR below 15 exclusion uses the 2021 creatinine equation with creatinine recalibrated for 1999–2000 (1.013 × reported + 0.147 mg/dL) and 2005–2006 (0.978 × reported − 0.016 mg/dL), as in Table 1, while the score uses creatinine as released.

Prediction and link. For prediction, each 1999–2008 cycle was held out in turn, the score models were fitted to the other cycles with their flexible terms chosen in those cycles, and each held-out adult’s 10-year risk was taken from the fitted model for their own race. The logistic and complementary log–log models use death within 10 years in 1999–2008, when every survivor had complete 10-year follow-up, and the Cox models of Table E6 were fitted to the same adults with the same replicates. With the complementary log–log link a binary model for death by a fixed time is the grouped-time form of a proportional hazards model. Table E5 (panel b) compares the links on held-out log loss: the binary models were fitted with each link in the same training cycles and scored on the same held-out adults as the Cox models.

Influence of the highest scores. The influence series (Table 3, block a, and Table E2) gives the highest 0.1%, 0.5%, 1% and 2.5% of scores, above the unweighted percentile, zero weight in fitting and averaging, with the primary flexible terms and the same replicates as Table 2, so every cut and every difference between cuts is paired. The cuts were added after the primary estimates to describe how the paired shape contrast depends on the highest scores. The highest 1% was also removed from fitting or averaging alone (Table 3, block a), and a fit without them applied to the whole sample extrapolates beyond its fitting range. Table E9 (panel e) refits the score without its red cell distribution width term, its creatinine term or both, and with creatinine recalibrated as for eGFR. As a benchmark, Table E12 drops each of the nine marker terms in turn, with full-sample point estimates. The follow-up-period rows split each adult’s follow-up at 60 months and let the stated coefficients differ between the two periods, with one baseline hazard for each race across both.

Same-cohort clocks (Table E11). The eight-marker Klemera–Doubal age (albumin, alkaline phosphatase, urea nitrogen, creatinine, log C-reactive protein, glycated haemoglobin, systolic blood pressure and total cholesterol) was trained in NHANES III adults aged 30–75 years as in the BioAge implementation and projected onto the 1999–2010 adults with all eight markers, and its score is the marker sum without the age term. Homeostatic dysregulation is the log Mahalanobis distance of the same eight markers from a NHANES III reference of 1,319 adults aged 20–30 years, not recorded as pregnant, with every marker except C-reactive protein in its clinical reference range (albumin 35–50 g/L, alkaline phosphatase 37–98 U/L, urea nitrogen 2–21 mg/dL, creatinine 53–115 µmol/L, glycated haemoglobin 4.0–5.6%, systolic blood pressure

90–119 mm Hg, total cholesterol 100–199 mg/dL). C-reactive protein in 1999–2010 was floored at the NHANES III lower reporting limit for this score. The Phenotypic Age marker score, the Klemera–Doubal marker sum and log homeostatic dysregulation went through the same procedure in the same 18,117 adults: the five Cox models with the primary flexible form, the whole-sample standard, 2,000 paired replicates and the refit without each score’s highest 1%.

Reporting function. The function paired_shape_contrast() in paired_shape_contrast.R computes the paired shape contrast, the starting difference, both remaining differences and the percentages removed from any models’ replicate estimates. Applied to shape_primary_replicates.csv it returns 11.3 (6.9, 14.9).

**Table E1. Five Models Excluding Adults With Creatinine-Based eGFR Below 15, NHANES 1999–2010**

| Model | Whole sample: remaining per 1,000 | Whole sample: removed, % | Black adults: remaining per 1,000 | Black adults: removed, % | White adults: remaining per 1,000 | White adults: removed, % |
| --- | ---: | ---: | ---: | ---: | ---: | ---: |
| Age and sex only | 21.9 (12.7, 32.3) | | 16.2 (9.4, 23.6) | | 22.7 (13.2, 33.5) | |
| Common linear | −2.2 (−11.3, 7.5) | 110 (76, 183) | −1.8 (−9.4, 6.2) | 111 (72, 193) | −2.2 (−11.6, 7.7) | 110 (76, 182) |
| Race- | 7.3 (−1.4, | 67 (46, | 1.3 (−6.0, | 92 (61, | 8.2 (−0.9, | 64 (44, |

| Model | Whole sample: remaining per 1,000 | Whole sample: removed, % | Black adults: remaining per 1,000 | Black adults: removed, % | White adults: remaining per 1,000 | White adults: removed, % |
| --- | --- | --- | --- | --- | --- | --- |
| specific linear | 16.5) | 111) | 8.7) | 161) | 17.8) | 107) |
| Common flexible | −2.7 (−10.9, 5.9) | 112 (81, 180) | −2.3 (−9.6, 5.0) | 114 (78, 195) | −2.7 (−11.1, 6.0) | 112 (81, 178) |
| Race-specific flexible | 2.7 (−6.4, 12.9) | 88 (58, 146) | −1.0 (−8.3, 6.5) | 106 (71, 184) | 3.3 (−6.2, 13.7) | 86 (57, 142) |
| **Paired contrasts** | | | | | | |
| Race-specific minus common, linear | 9.5 (3.9, 14.3) | | 3.1 (1.1, 4.8) | | 10.4 (4.3, 15.7) | |
| Race- | 5.4 (1.8, | | 1.3 (0.4, | | 6.0 (2.0, | |

| Model | Whole sample: remaining per 1,000 | Whole sample: removed, % | Black adults: remaining per 1,000 | Black adults: removed, % | White adults: remaining per 1,000 | White adults: removed, % |
| --- | ---: | ---: | ---: | ---: | ---: | ---: |
| specific minus common, flexible | 9.4) | | 2.3) | | 10.4) | |
| Difference between those two contrasts | 4.1 (−0.2, 7.7) | | 1.8 (0.3, 3.2) | | 4.4 (−0.3, 8.4) | |
| Paired shape contrast | 4.6 (1.8, 7.0) | | 2.3 (0.8, 3.6) | | 4.9 (1.8, 7.6) | |
| **Wald tests** | $\chi^2$ (df) | P | | | | |
| Equal linear slopes | 14.0 (1) | <0.001 | | | | |
| Equal | 8.1 (2) | 0.017 | | | | |

| Model | Whole sample: remaining per 1,000 | Whole sample: removed, % | Black adults: remaining per 1,000 | Black adults: removed, % | White adults: remaining per 1,000 | White adults: removed, % |
| --- | ---: | ---: | ---: | ---: | ---: | ---: |
| flexible curves | | | | | | |

| Excluded, eGFR below 15 | Adults | Deaths within 10 years |
| --- | ---: | ---: |
| Black adults | 38 | 26 |
| White adults | 19 | 16 |
| All | 57 | 42 |

eGFR as in Table 1. Definitions as in Table 2. Intervals are percentiles of 2,000 paired survey bootstrap replicates.

**Table E2. Influence Series: the Five Models With the Highest Scores Removed From Fitting and Averaging, NHANES 1999–2010**

**a. Influence series**

| Highest scores removed | Adults removed (Black, deaths) | Common lines, remaining | Race-specific lines, remaining | Common curves, remaining | Race-specific curves, remaining | Paired shape contrast | Race-specific slope difference | Equal race-specific curves, P |
|---|---:|---:|---:|---:|---:|---:|---:|---:|
| None | 0 | −1.7 (−10.8, 7.9) | 13.7 (3.6, 23.7) | −2.6 (−10.8, 5.8) | 2.4 (−6.5, 12.2) | 11.3 (6.9, 14.9) | −0.023 (−0.032, −0.012) | 0.056 |
| 0.1% (above 167.8) | 19 (15, 12) | 0.2 (−10.4, 10.3) | 8.1 (−1.6, 18.0) | −2.5 (−10.7, 6.0) | 2.5 (−6.4, 12.6) | 5.5 (2.4, 8.3) | −0.013 (−0.025, −0.001) | 0.035 |
| 0.5% (above 119.8) | 95 (64, 63) | −0.6 (−9.2, 8.3) | 5.2 (−3.7, 15.0) | −2.2 (−10.4, 6.5) | 2.7 (−6.3, 12.8) | 2.5 (1.4, 4.0) | −0.014 (−0.024, −0.005) | 0.031 |
| 1% (above 110.3) | 190 (105, 127) | −1.9 (−9.9, 6.8) | 4.5 (−4.4, 14.3) | −2.1 (−10.0, 6.6) | 3.0 (−5.9, 13.0) | 1.5 (0.8, 2.5) | −0.018 (−0.029, −0.008) | 0.023 |
| 2.5% (above 100.2) | 474 (223, 296) | 0.5 (−7.5, 9.3) | 4.3 (−4.4, 14.0) | 0.3 (−7.6, 9.0) | 3.7 (−5.1, 13.7) | 0.6 (0.1, 1.1) | −0.016 (−0.031, −0.001) | 0.041 |

**b. The highest 1% of scores and the full-sample linear slopes**

| Quantity | Value |
| --- | ---: |
| Adults in the highest 1% (Black) | 190 (105) |
| Weighted share of Black and of White adults, % | 1.7 and 0.4 |
| Adults with creatinine-based eGFR below 15: in the highest 1%, of all | 53 of 57 |
| eGFR below 15 or red cell distribution width of 15% or more | 120 of 190 |
| Race-specific linear slope, Black adults (log hazard per score year) | 0.022 (0.018, 0.032) |
| Race-specific linear slope, White adults (log hazard per score year) | 0.045 (0.041, 0.055) |

Panel a: deaths per 1,000, Black minus White, standardised to the whole sample of the analysis (log hazard per score year for the slope difference). Thresholds are unweighted percentiles of the marker score, and the fractional polynomial terms are those of the primary analysis. Each cut was refitted in the same 2,000 survey bootstrap replicates as Table 2, so differences between rows are paired.

**Table E3. Five Models for the Rebuilt Klemera–Doubal Age (Marker Sum), NHANES III, Black and White Adults Aged 30–89 Years, 10-Year Follow-up**

| Model | Whole sample: remaining per 1,000 | Whole sample: removed, % | Black adults: remaining per 1,000 | Black adults: removed, % | White adults: remaining per 1,000 | White adults: removed, % |
|---|---|---|---|---|---|---|
| Age and sex only | 43.3 (26.2, 62.1) | | 34.0 (20.5, 47.9) | | 44.4 (26.9, 64.0) | |
| Common linear | 11.9 (−5.1, 30.2) | 72 (49, 119) | 11.0 (−4.8, 27.4) | 68 (41, 122) | 12.0 (−5.2, 30.5) | 73 (50, 119) |
| Race-specific linear | 26.1 (7.1, 46.4) | 40 (18, 74) | 15.2 (−1.2, 32.4) | 55 (30, 106) | 27.4 (7.8, 48.2) | 38 (16, 71) |
| Common flexible | 11.8 (−4.9, 29.5) | 73 (50, 117) | 11.1 (−4.5, 27.5) | 67 (41, 120) | 11.9 (−4.9, 29.9) | 73 (51, 117) |
| Race-specific flexible | 26.0 (6.2, 47.4) | 40 (17, 77) | 15.7 (−0.5, 32.4) | 54 (29, 102) | 27.2 (7.0, 49.3) | 39 (15, 75) |
| **Paired contrasts** | | | | | | |

| Model | Whole sample: remaining per 1,000 | Whole sample: removed, % | Black adults: remaining per 1,000 | Black adults: removed, % | White adults: remaining per 1,000 | White adults: removed, % |
|---|---:|---:|---:|---:|---:|---:|
| Race-specific minus common, linear | 14.2 (6.1, 22.3) | | 4.2 (1.8, 7.0) | | 15.3 (6.6, 24.2) | |
| Race-specific minus common, flexible | 14.2 (5.8, 23.5) | | 4.6 (2.1, 7.2) | | 15.3 (6.3, 25.5) | |
| Difference between those two contrasts | 0.0 (−3.4, 2.6) | | −0.4 (−2.1, 1.0) | | 0.0 (−3.6, 2.8) | |
| Paired shape contrast | 0.1 (−3.1, 2.8) | | −0.5 (−2.3, 2.0) | | 0.2 (−3.3, 3.0) | |

| Model | Whole sample: remaining per 1,000 | Whole sample: removed, % | Black adults: remaining per 1,000 | Black adults: removed, % | White adults: remaining per 1,000 | White adults: removed, % |
|---|---:|---:|---:|---:|---:|---:|
| **Wald tests** | $\chi^2$ (df) | P | | | | |
| Equal linear slopes | 13.3 (1) | <0.001 | | | | |
| Equal flexible curves | 15.1 (2) | <0.001 | | | | |

Definitions as in Table 2, with the Klemera–Doubal marker sum in place of the Phenotypic Age marker score and its fractional polynomial powers chosen in these adults. Intervals are percentiles of 2,000 paired survey bootstrap replicates.

**Table E4. Direct 10-Year Survey-Weighted Logistic Models, NHANES 1999–2008 (Complete 10-Year Follow-up)**

| Model or contrast | Whole sample | Black adults |
|---|---:|---:|
| Age and sex only | 32.4 (21.9, 44.8) | 24.9 (17.0, 34.3) |
| Common linear | 2.8 (−7.3, 14.6) | 2.5 (−6.3, 12.3) |

| Model or contrast | Whole sample | Black adults |
| --- | ---: | ---: |
| Race-specific linear | 9.7 (−0.7, 21.8) | 0.0 (−9.3, 10.1) |
| Common flexible | 2.4 (−7.2, 13.5) | 2.2 (−6.5, 11.7) |
| Race-specific flexible | 6.7 (−3.4, 18.1) | 1.2 (−7.8, 10.9) |
| Race-specific minus common, linear | 6.9 (3.6, 10.3) | −2.5 (−4.1, −1.2) |
| Race-specific minus common, flexible | 4.3 (0.9, 7.9) | −1.0 (−2.8, 0.4) |
| Paired shape contrast | 3.0 (1.0, 5.5) | −1.2 (−2.7, 0.4) |
| Common linear, removed, % | 91 (67, 133) | 90 (63, 137) |
| Race-specific linear, removed, % | 70 (49, 103) | 100 (69, 151) |
| Common flexible, removed, % | 92 (69, 132) | 91 (64, 137) |
| Race-specific flexible, removed, % | 79 (57, 115) | 95 (67, 145) |

Deaths within 10 years per 1,000, Black minus White, from logistic models with race, age, sex and the stated score terms, standardised by setting race to Black and to White for every adult.

Removed, the reduction from the age-and-sex model as a percentage of its risk difference. Intervals are percentiles of 2,000 paired survey bootstrap replicates.

**Table E5. Leave-One-Cycle-Out Prediction of 10-Year Death by Model and Link, NHANES 1999–2008**

**a. Cox models**

| Quantity | Common linear | Race-specific linear | Common flexible | Race-specific flexible |
| --- | ---: | ---: | ---: | ---: |
| Log loss, all | 0.2304 | 0.2294 | 0.2258 | 0.2258 |
| Log loss, Black adults | 0.2375 | 0.2386 | 0.2312 | 0.2311 |
| Log loss, White adults | 0.2294 | 0.2280 | 0.2250 | 0.2251 |
| Brier score, all | 0.0663 | 0.0659 | 0.0655 | 0.0655 |
| Log loss, 1999–2000 held out | 0.2238 | 0.2261 | 0.2225 | 0.2224 |
| Log loss, 2001–2002 held out | 0.2567 | 0.2538 | 0.2508 | 0.2506 |
| Log loss, 2003–2004 held out | 0.2099 | 0.2076 | 0.2023 | 0.2023 |

| Quantity | Common linear | Race-specific linear | Common flexible | Race-specific flexible |
|---|---:|---:|---:|---:|
| Log loss, 2005–2006 held out | 0.2215 | 0.2203 | 0.2171 | 0.2171 |
| Log loss, 2007–2008 held out | 0.2389 | 0.2380 | 0.2352 | 0.2358 |

Each cycle was predicted from Cox models fitted to the other four cycles, with flexible terms chosen in the training cycles. Lower values are better. Losses are weighted by examination weights.

**b. Link: held-out log loss × 1,000 of Cox models and 10-year binary models with logit and complementary log–log links**

| Model | Common linear | Race-specific linear | Common flexible | Race-specific flexible |
|---|---:|---:|---:|---:|
| Cox | 230.44 (219.38, 242.38) | 229.35 (217.73, 241.50) | 225.77 (214.57, 237.85) | 225.84 (214.63, 237.93) |
| Logit | 227.83 (216.27, 240.06) | 227.53 (215.99, 239.82) | 226.64 (215.20, 238.88) | 226.75 (215.14, 239.06) |
| Complementary log–log | 230.17 (219.10, 242.13) | 229.70 (217.72, 242.12) | 225.79 (214.63, 237.83) | 226.08 (214.98, 238.17) |

| Model | Common linear | Race-specific linear | Common flexible | Race-specific flexible |
|---|---|---|---|---|
| Complementary log–log minus logit | 2.34 (0.69, 3.88) | 2.17 (0.57, 3.98) | −0.84 (−1.60, −0.07) | −0.67 (−1.75, 0.39) |
| Cox minus complementary log–log | 0.27 (0.09, 0.44) | −0.35 (−1.75, 0.63) | −0.02 (−0.10, 0.07) | −0.25 (−0.49, −0.01) |

Panel b: the binary models enter race, age, sex and the stated score terms as in Table E4, fitted in the same training cycles. Intervals (95%) resample the held-out losses over 2,000 survey bootstrap replicates with the fitted models held fixed.

**Table E6. Five Cox Models in the Adults of the Logistic Models, NHANES 1999–2008 (Complete 10-Year Follow-up)**

| Model | Whole sample: remaining per 1,000 | Whole sample: removed, % | Black adults: remaining per 1,000 | Black adults: removed, % | White adults: remaining per 1,000 | White adults: removed, % |
|---|---|---|---|---|---|---|
| Age and sex only | 28.4 (19.0, 39.8) | | 21.2 (14.3, 29.3) | | 29.5 (19.7, 41.1) | |
| Common | 2.4 (−6.9, | 92 (65, | 1.9 (−5.6, | 91 (63, | 2.5 (−7.1, | 92 (66, |

| Model | Whole sample: remaining per 1,000 | Whole sample: removed, % | Black adults: remaining per 1,000 | Black adults: removed, % | White adults: remaining per 1,000 | White adults: removed, % |
| --- | ---: | ---: | ---: | ---: | ---: | ---: |
| linear | 13.0) | 135) | 10.3) | 138) | 13.3) | 135) |
| Race-specific linear | 17.4 (6.2, 28.9) | 39 (25, 70) | 7.6 (−1.2, 16.0) | 64 (43, 108) | 18.8 (7.2, 30.7) | 36 (23, 66) |
| Common flexible | 0.6 (−8.0, 10.2) | 98 (73, 140) | 0.5 (−7.2, 8.9) | 98 (68, 148) | 0.6 (−8.2, 10.4) | 98 (73, 139) |
| Race-specific flexible | 5.7 (−3.9, 16.3) | 80 (55, 120) | 1.7 (−6.0, 10.3) | 92 (63, 140) | 6.2 (−3.6, 17.2) | 79 (54, 118) |
| **Paired contrasts** | | | | | | |
| Race-specific minus common, linear | 15.0 (7.0, 19.9) | | 5.7 (2.5, 8.2) | | 16.4 (7.7, 21.5) | |

| Model | Whole sample: remaining per 1,000 | Whole sample: removed, % | Black adults: remaining per 1,000 | Black adults: removed, % | White adults: remaining per 1,000 | White adults: removed, % |
| --- | ---: | ---: | ---: | ---: | ---: | ---: |
| Race-specific minus common, flexible | 5.1 (0.2, 10.4) | | 1.2 (0.2, 2.7) | | 5.6 (0.2, 11.5) | |
| Difference between those two contrasts | 9.9 (2.0, 14.8) | | 4.5 (1.3, 6.6) | | 10.7 (2.0, 16.0) | |
| Paired shape contrast | 11.8 (6.3, 15.9) | | 5.9 (1.9, 8.4) | | 12.6 (6.6, 17.5) | |
| **Wald tests** | $\chi^2$ (df) | P | | | | |
| Equal linear slopes | 13.4 (1) | $<0.001$ | | | | |

| Model | Whole sample: remaining per 1,000 | Whole sample: removed, % | Black adults: remaining per 1,000 | Black adults: removed, % | White adults: remaining per 1,000 | White adults: removed, % |
| --- | ---: | ---: | ---: | ---: | ---: | ---: |
| Equal flexible curves | 5.1 (2) | 0.078 | | | | |

Definitions as in Table 2, with fractional polynomial powers chosen in these adults. Replicates are paired with those of Table E4. Intervals are percentiles of 2,000 paired survey bootstrap replicates.

**Table E7. Five Models With the Age-Inclusive Phenotypic Age as the Score, NHANES 1999–2010**

| Model | Whole sample: remaining per 1,000 | Whole sample: removed, % | Black adults: remaining per 1,000 | Black adults: removed, % | White adults: remaining per 1,000 | White adults: removed, % |
| --- | ---: | ---: | ---: | ---: | ---: | ---: |
| Age and sex only | 24.6 (16.0, 34.9) | | 18.3 (11.8, 25.6) | | 25.6 (16.6, 36.1) | |
| Common linear | −1.7 (−10.8, | 107 (76, 166) | −1.3 (−8.7, 6.3) | 107 (74, 170) | −1.7 (−11.1, | 107 (76, 165) |

| Model | Whole sample: remaining per 1,000 | Whole sample: removed, % | Black adults: remaining per 1,000 | Black adults: removed, % | White adults: remaining per 1,000 | White adults: removed, % |
| --- | ---: | ---: | ---: | ---: | ---: | ---: |
| | 7.9) | | | | 8.1) | |
| Race-specific linear | 9.9 (−0.3, 19.6) | 60 (41, 102) | 7.3 (−1.0, 15.2) | 60 (37, 108) | 10.3 (−0.2, 20.3) | 60 (41, 101) |
| Common flexible | −3.9 (−12.5, 5.1) | 116 (84, 175) | −3.3 (−11.0, 4.3) | 118 (82, 187) | −3.9 (−12.8, 5.3) | 115 (84, 174) |
| Race-specific flexible | 1.1 (−7.7, 10.7) | 95 (68, 147) | 0.8 (−7.2, 9.1) | 96 (62, 159) | 1.2 (−7.8, 10.9) | 95 (68, 146) |
| **Paired contrasts** | | | | | | |
| Race-specific minus common, | 11.6 (7.1, 14.6) | | 8.6 (5.3, 11.2) | | 12.0 (7.3, 15.1) | |

| Model | Whole sample: remaining per 1,000 | Whole sample: removed, % | Black adults: remaining per 1,000 | Black adults: removed, % | White adults: remaining per 1,000 | White adults: removed, % |
| --- | ---: | ---: | ---: | ---: | ---: | ---: |
| linear | | | | | | |
| Race-specific minus common, flexible | 5.0 (2.0, 8.6) | | 4.1 (2.2, 6.3) | | 5.1 (1.9, 9.0) | |
| Difference between those two contrasts | 6.6 (1.9, 9.7) | | 4.5 (1.7, 6.6) | | 6.9 (1.9, 10.1) | |
| Paired shape contrast | 8.8 (4.0, 11.6) | | 6.5 (3.6, 8.8) | | 9.1 (4.0, 12.1) | |
| **Wald tests** | $\chi^2$ (df) | P | | | | |
| Equal linear | 23.6 (1) | <0.001 | | | | |

| Model | Whole sample: remaining per 1,000 | Whole sample: removed, % | Black adults: remaining per 1,000 | Black adults: removed, % | White adults: remaining per 1,000 | White adults: removed, % |
| --- | ---: | ---: | ---: | ---: | ---: | ---: |
| slopes | | | | | | |
| Equal flexible curves | 21.7 (2) | <0.001 | | | | |

Definitions as in Table 2, with Phenotypic Age including its age term in place of the marker score and its fractional polynomial powers chosen in these adults. Age and sex also enter every model. Without its highest 190 scores (top 1%) the paired shape contrast was −1.4 (−3.1, 0.3) in the whole sample. Intervals are percentiles of 2,000 paired survey bootstrap replicates.

**Table E8. Reporting Template: Starting and Remaining Black–White Differences, Percentages Removed and the Paired Shape Contrast, by Survival Model and Reference Population**

| Analysis | Reference population | Age and sex only | Race-specific lines, remaining | Race-specific curves, remaining | Lines, removed, % | Curves, removed, % | Paired shape contrast |
| --- | --- | ---: | ---: | ---: | ---: | ---: | ---: |
| Cox, 1999–2010 | Whole sample | 24.6 (16.0, 34.9) | 13.7 (3.6, 23.7) | 2.4 (−6.5, 12.2) | 45 (29, 79) | 90 (63, 138) | 11.3 (6.9, 14.9) |
| Cox, 1999–2010 | Black adults | 18.3 (11.8, 25.6) | 4.2 (−3.6, 11.6) | −1.2 (−8.4, 6.5) | 77 (52, 129) | 106 (74, 168) | 5.4 (2.0, 7.7) |
| Cox, 1999–2008 | Whole sample | 28.4 (19.0, 39.8) | 17.4 (6.2, 28.9) | 5.7 (−3.9, 16.3) | 39 (25, 70) | 80 (55, 120) | 11.8 (6.3, 15.9) |
| Cox, 1999–2008 | Black adults | 21.2 (14.3, 29.3) | 7.6 (−1.2, 16.0) | 1.7 (−6.0, 10.3) | 64 (43, 108) | 92 (63, 140) | 5.9 (1.9, 8.4) |
| Logistic, | Whole | 32.4 | 9.7 (−0.7, | 6.7 (−3.4, | 70 (49, | 79 (57, | 3.0 (1.0, |

| Analysis | Reference population | Age and sex only | Race-specific lines, remaining | Race-specific curves, remaining | Lines, removed, % | Curves, removed, % | Paired shape contrast |
| --- | --- | ---: | ---: | ---: | ---: | ---: | ---: |
| 1999–2008 | sample | (21.9, 44.8) | 21.8) | 18.1) | 103) | 115) | 5.5) |
| Logistic, 1999–2008 | Black adults | 24.9 (17.0, 34.3) | 0.0 (−9.3, 10.1) | 1.2 (−7.8, 10.9) | 100 (69, 151) | 95 (67, 145) | −1.2 (−2.7, 0.4) |
| Complementary log–log, 1999–2008 | Whole sample | 28.9 (19.1, 40.5) | 17.4 (4.6, 28.8) | 5.8 (−3.7, 16.8) | 40 (26, 78) | 80 (55, 118) | 11.6 (4.8, 15.8) |
| Complementary log–log, 1999–2008 | Black adults | 21.6 (14.3, 29.8) | 6.5 (−4.1, 14.7) | 2.7 (−5.1, 11.6) | 70 (46, 127) | 88 (60, 134) | 3.8 (−1.5, 6.7) |

Deaths per 1,000 over 10 years, Black minus White. Removed, the reduction from the age-and-sex difference as a percentage of it. The 1999–2008 Cox, logistic and complementary log–log rows use the same 15,243 adults with paired replicates. Intervals (95%) are percentiles of 2,000 paired survey bootstrap replicates.

#### Table E9. Diagnostics for the Paired Shape Contrast, NHANES 1999–2010 and 1999–2008

##### a. Fitting sample, averaging population, flexible form, adjustment, score composition and follow-up period (1999–2010, point estimates)

| Analysis | Adults fitted | Lines, remaining | Curves, remaining | Lines minus curves |
| --- | ---: | ---: | ---: | ---: |
| Primary analysis | 18,927 | 13.7 | 2.4 | 11.3 |
| Highest 0.1% of scores (19 adults) excluded from averaging only | 18,927 | 13.9 | 2.4 | 11.6 |
| Same 19 excluded from fitting and averaging, terms fixed | 18,908 | 8.1 | 2.5 | 5.5 |
| Same 19 excluded, powers re-chosen | 18,908 | 8.1 | 2.5 | 5.6 |
| Highest 1% of scores (190 adults) excluded from averaging only | 18,927 | 14.9 | 2.7 | 12.2 |

| Analysis | Adults fitted | Lines, remaining | Curves, remaining | Lines minus curves |
| --- | ---: | ---: | ---: | ---: |
| Same 190 excluded from fitting and averaging, terms fixed | 18,737 | 4.5 | 3.0 | 1.5 |
| Same 190 excluded, powers re-chosen | 18,737 | 4.5 | 2.8 | 1.7 |
| Spline, four knots (5th, 35th, 65th, 95th percentiles) | 18,927 | 13.7 | 3.0 | 10.7 |
| Spline, five knots (5th, 27.5th, 50th, 72.5th, 95th percentiles) | 18,927 | 13.7 | 2.9 | 10.8 |
| Spline, six knots (1st, 25th, 50th, 75th, 95th, 99th percentiles) | 18,927 | 13.7 | 1.8 | 11.8 |
| Age as a spline, with age and sex terms differing by race | 18,927 | 13.4 | 1.6 | 11.8 |
| Age and sex coefficients differing between years 0–5 and 5–10 | 18,927 | 13.9 | 2.5 | 11.4 |
| All coefficients differing between years 0–5 and 5–10 | 18,927 | 13.9 | 3.0 | 10.9 |
| Each of 180 primary sampling units | | | | 9.4 to 12.2 |

| Analysis | Adults fitted | Lines, remaining | Curves, remaining | Lines minus curves |
| --- | ---: | ---: | ---: | ---: |
| omitted in turn (range) | | | | |

**b. Direct 10-year models with a complementary log–log link, 1999–2008 (same adults as Tables E4 and E6)**

| Quantity | Whole sample | Black adults |
| --- | ---: | ---: |
| Age and sex only | 28.9 (19.1, 40.5) | 21.6 (14.3, 29.8) |
| Race-specific lines, remaining | 17.4 (4.6, 28.8) | 6.5 (−4.1, 14.7) |
| Race-specific curves, remaining | 5.8 (−3.7, 16.8) | 2.7 (−5.1, 11.6) |
| Race-specific lines, removed, % | 40 (26, 78) | 70 (46, 127) |
| Race-specific curves, removed, % | 80 (55, 118) | 88 (60, 134) |
| Lines minus curves | 11.6 (4.8, 15.8) | 3.8 (−1.5, 6.7) |
| Lines minus curves, Cox minus complementary log– | 0.2 (−0.4, 3.1) | 2.1 (0.4, 6.6) |

| Quantity | Whole sample | Black adults |
|---|---:|---:|
| log | | |
| Lines minus curves, complementary log–log minus logistic | 8.6 (3.3, 11.4) | 5.0 (0.0, 7.3) |

**c. Withheld-cycle calibration above the 99th percentile, 1999–2008**

| Group | Adults | Deaths | Observed | Common linear | Race-specific linear | Common flexible | Race-specific flexible |
|---|---:|---:|---:|---:|---:|---:|---:|
| Black adults | 86 | 53 | 550.5 | 452.8 | 385.5 | 523.8 | 486.6 |
| White adults | 70 | 54 | 684.6 | 606.9 | 707.0 | 695.6 | 703.4 |

**d. Tie handling, 1999–2010**

| Analysis | Lines, remaining | Curves, remaining | Lines minus curves |
|---|---:|---:|---:|
| Primary analysis (Efron ties in fitting, Breslow baseline) | 13.7 (3.6, 23.7) | 2.4 (−6.5, 12.2) | 11.3 (6.9, 14.9) |
| Breslow ties in fitting | 13.6 (3.5, 23.7) | 2.3 (−6.5, 12.1) | 11.3 (6.9, 14.9) |

| Analysis | Lines, remaining | Curves, remaining | Lines minus curves |
| --- | ---: | ---: | ---: |
| and baseline | | | |
| Efron ties in fitting and baseline | 13.6 (3.5, 23.8) | 2.3 (−6.6, 12.1) | 11.3 (6.9, 14.9) |

**e. Score composition and creatinine version, 1999–2010**

| Score | Lines, remaining | Curves, remaining | Curves, removed % | Lines minus curves |
| --- | ---: | ---: | ---: | ---: |
| Primary marker score | 13.7 (3.6, 23.7) | 2.4 (−6.5, 12.2) | 90 (63, 138) | 11.3 (6.9, 14.9) |
| Without the red cell distribution width term | 19.6 (10.3, 29.7) | 17.9 (9.1, 27.4) | 27 (16, 46) | 1.7 (−0.3, 3.9) |
| Without the creatinine term | 12.1 (3.7, 21.3) | 7.9 (−0.5, 17.3) | 68 (47, 103) | 4.2 (2.3, 6.3) |
| Without either term | 23.7 (15.4, 33.3) | 26.7 (18.4, 36.4) | −8 (−25, 1) | −3.0 (−4.8, −1.6) |
| Creatinine recalibrated as for eGFR | 13.6 (3.5, 23.6) | 2.1 (−6.7, 12.0) | 91 (64, 141) | 11.4 (7.1, 15.0) |

Lines and curves are the race-specific linear and flexible models. Panels a, b, d and e: deaths per 1,000, Black minus White, standardised to the whole sample. Panel a gives full-sample point estimates. Excluding scores from averaging only keeps the fitted models and drops those adults from the average. The jackknife reweights the other units in the omitted unit’s stratum. Panel b intervals are percentiles of 2,000 survey bootstrap replicates paired with Tables E4 and E6, and panel d and e intervals are paired with Table 2. Panel e scores have their own fractional polynomial powers. Panel c: 10-year deaths per 1,000 among adults scoring above the 99th percentile of the primary analysis (110.3 years), observed and predicted for each withheld cycle by models fitted to the other four.

#### Table E10. Flexible Specifications Compared: Withheld-Cycle Prediction, Calibration Above the 99th Percentile and the Paired Shape Contrast

##### a. Leave-one-cycle-out prediction and calibration, 1999–2008

| Specification | Log loss × 1,000, race-specific curves | Difference from the six-knot spline | Observed and predicted deaths per 1,000 above the 99th percentile: Black adults | White adults |
| --- | ---: | ---: | ---: | ---: |
| Observed | | | 550 | 685 |
| Race-specific lines | 229.35 (217.73, 241.50) | | 386 | 707 |

| Specification | Log loss × 1,000, race-specific curves | Difference from the six-knot spline | Observed and predicted deaths per 1,000 above the 99th percentile: Black adults | White adults |
| --- | ---: | ---: | ---: | ---: |
| Fractional polynomial, degree 2 (primary) | 225.84 (214.63, 237.93) | −0.20 (−0.69, 0.29) | 487 | 703 |
| Spline, six knots | 226.04 (214.73, 238.21) | | 455 | 683 |
| Spline, seven knots (extra knot at 99.5th percentile) | 226.27 (214.97, 238.41) | 0.23 (0.10, 0.35) | 457 | 685 |
| Spline on the log score | 225.96 (214.65, 238.14) | −0.08 (−0.31, 0.15) | 478 | 688 |

| Specification | Log loss × 1,000, race-specific curves | Difference from the six-knot spline | Observed and predicted deaths per 1,000 above the 99th percentile: Black adults | White adults |
| --- | ---: | ---: | ---: | ---: |
| Spline on the rank-normal score | 226.09 (214.85, 238.25) | 0.06 (−0.29, 0.40) | 481 | 685 |

**b. Remaining differences and the paired shape contrast, 1999–2010, with and without the highest 1% of scores**

| Specification | Race-specific curves, remaining | Paired shape contrast | Without the highest 1%: curves, remaining | Without the highest 1%: paired shape contrast |
| --- | ---: | ---: | ---: | ---: |
| Race-specific lines, remaining | 13.7 (3.6, 23.7) | | 4.5 (−4.4, 14.3) | |
| Fractional polynomial, degree 2 | 2.4 (−6.5, 12.2) | 11.3 (6.9, 14.9) | 3.0 (−5.9, 13.0) | 1.5 (0.8, 2.5) |

| Specification | Race-specific curves, remaining | Paired shape contrast | Without the highest 1%: curves, remaining | Without the highest 1%: paired shape contrast |
| --- | ---: | ---: | ---: | ---: |
| (primary) | | | | |
| Spline, six knots | 1.8 (−6.9, 11.7) | 11.8 (7.5, 15.5) | 2.2 (−6.5, 12.1) | 2.2 (0.8, 3.7) |
| Spline, seven knots (extra knot at 99.5th percentile) | 1.8 (−6.9, 11.7) | 11.8 (7.5, 15.5) | 2.2 (−6.5, 12.1) | 2.2 (0.8, 3.8) |
| Spline on the log score | 1.9 (−6.8, 11.8) | 11.7 (7.4, 15.4) | 2.4 (−6.4, 12.3) | 2.1 (0.7, 3.5) |
| Spline on the rank-normal score | 1.9 (−6.8, 11.8) | 11.8 (7.5, 15.5) | 2.3 (−6.5, 12.2) | 2.1 (0.8, 3.6) |

Panel a: each 1999–2008 cycle predicted from models fitted to the other four, with flexible terms chosen in those cycles. Difference, the specification minus the six-knot spline. The fractional polynomial’s powers were re-chosen in each training set. Calibration rows are weighted deaths per 1,000 among adults above the 99th percentile of the 1999–2010 score (86 Black adults with 53 deaths and 70 White adults with 54 deaths). Panel b: deaths per 1,000, Black minus White, whole-sample standard. Intervals (95%) are percentiles of 2,000 paired survey bootstrap replicates (panel a with the fitted models held fixed).

**Table E11. Three Clocks in the Same Adults: Tail of the Score, Remaining Differences, Race-Specific Slopes and the Paired Shape Contrast, With and Without Each Score’s Highest 1%, NHANES 1999–2010 (n = 18,117; 3,147 deaths)**

| Quantity | Phenotypic Age marker score | Klemera–Doubal marker sum | Homeostatic dysregulation (log) |
| --- | ---: | ---: | ---: |
| Skewness (weighted) | 3.7 | 1.0 | 0.5 |
| 99.9th percentile minus median, in interquartile ranges | 9.8 | 4.3 | 3.6 |
| Correlation with the Phenotypic Age marker score | 1.00 | 0.57 | 0.52 |
| **All adults** | | | |
| Age and sex only | 24.7 (15.2, 35.6) | 24.7 (15.2, 35.6) | 24.7 (15.2, 35.6) |
| Race-specific lines, remaining | 14.7 (3.9, 25.2) | 15.5 (5.7, 26.3) | 11.6 (1.9, 22.3) |

| Quantity | Phenotypic Age marker score | Klemera–Doubal marker sum | Homeostatic dysregulation (log) |
| --- | ---: | ---: | ---: |
| Race-specific curves, remaining | 4.0 (−5.6, 14.4) | 16.4 (6.6, 27.0) | 11.6 (1.9, 22.4) |
| Paired shape contrast | 10.8 (6.3, 14.6) | −0.9 (−1.7, −0.3) | −0.1 (−1.6, 1.0) |
| Race × score slope, log hazard per score unit | −0.023 (−0.033, −0.012) | −0.007 (−0.016, 0.002) | −0.078 (−0.298, 0.134) |
| Equal flexible curves, P | 0.059 | 0.034 | 0.311 |
| **Without the score’s highest 1%** | | | |
| Age and sex only | 20.3 (10.7, 31.4) | 21.4 (11.7, 32.3) | 21.6 (12.0, 32.6) |
| Race-specific lines, remaining | 5.8 (−3.5, 16.2) | 16.5 (6.5, 27.6) | 12.3 (2.6, 23.1) |
| Race-specific curves, remaining | 4.4 (−5.1, 15.0) | 16.5 (6.4, 27.4) | 12.5 (2.8, 23.3) |
| Paired shape contrast | 1.4 (0.7, 2.3) | 0.0 (−0.6, 0.8) | −0.2 (−0.5, 0.2) |
| Race × score slope, | −0.017 (−0.028, | −0.007 (−0.020, | −0.053 (−0.331, |

| Quantity | Phenotypic Age marker score | Klemera–Doubal marker sum | Homeostatic dysregulation (log) |
| --- | ---: | ---: | ---: |
| log hazard per score unit | −0.007) | 0.004) | 0.216) |
| Equal flexible curves, P | 0.035 | 0.118 | 0.741 |
| **Full minus trimmed paired shape contrast** | 9.4 (5.2, 12.9) | −1.0 (−1.9, −0.2) | 0.1 (−1.3, 1.3) |
| **Six-knot spline: paired shape contrast, all adults** | 11.6 (7.1, 15.5) | −0.2 (−1.1, 1.1) | −0.7 (−1.7, 1.4) |

Deaths per 1,000, Black minus White, whole-sample standard, from the five models of Table 2 with each clock’s score and the primary flexible form, in the adults with all markers of the three clocks. Score units differ between clocks, so slopes compare within a column. The highest 1% is each score’s own unweighted 99th percentile. Homeostatic dysregulation reference sample: 1,319 NHANES III adults (Section E methods). Intervals (95%) are percentiles of 2,000 paired survey bootstrap replicates.

**Table E12. Each Marker Term Dropped From the Score in Turn: Remaining Differences and Percentages Removed, NHANES 1999–2010**

| Term dropped | Race-specific lines, remaining | Race-specific curves, remaining | Curves, removed % | Paired shape contrast |
|---|---:|---:|---:|---:|
| None (primary score) | 13.7 | 2.4 | 90 | 11.3 |
| Red cell distribution width | 19.6 | 17.9 | 27 | 1.7 |
| Creatinine | 12.1 | 7.9 | 68 | 4.2 |
| Albumin | 15.2 | 5.7 | 77 | 9.5 |
| Alkaline phosphatase | 14.1 | 3.2 | 87 | 10.8 |
| Glucose | 16.2 | 3.2 | 87 | 13.0 |
| Log C-reactive protein | 14.4 | 3.1 | 87 | 11.4 |
| Mean cell volume | 11.7 | 0.5 | 98 | 11.2 |

| Term dropped | Race-specific lines, remaining | Race-specific curves, remaining | Curves, removed % | Paired shape contrast |
| --- | ---: | ---: | ---: | ---: |
| White cell count | 12.7 | −1.2 | 105 | 13.9 |
| Lymphocyte percentage | 12.2 | −2.1 | 108 | 14.3 |

Deaths per 1,000, Black minus White, standardised to the whole sample, full-sample point estimates, from the models of Table 2 with the stated term removed from the marker score and fractional polynomial powers chosen for each score. Rows are ordered by the percentage removed. Table E9 (panel e) gives intervals for the red cell distribution width and creatinine rows.
