## Supplementary material for "How much of the Black–White mortality gap Phenotypic Age accounts for in race-specific linear Cox models depends on fewer than 100 adults with extreme scores": Analysis Code: paired_shape_contrast.R

```
# paired_shape_contrast.R | Supplementary code | 18 December 2026
# The paired shape contrast: the difference between the group gap remaining after adjustment for a score entered as
# group-specific lines and the gap remaining with group-specific curves, on the same adults, outcome horizon, reference
# population and resampling replicates. It summarises risks already standardised by the user's own models (any survival
# or binary model); it fits nothing itself.
#
# Input: a data frame with one row per resampling replicate, replicate 0 holding the full-sample estimates, and columns
#   replicate  integer, 0 for the full sample, 1..B for paired replicates (the SAME draws for every model)
#   start      gap from the comparison model without the score (e.g. age and sex only), in the user's units
#   lines      gap remaining with group-specific linear score terms
#   curves     gap remaining with group-specific flexible (e.g. restricted cubic spline) score terms
# Column names can be passed as arguments. Missing replicates (failed fits) are dropped from all intervals together.
# Output: one-row data frame with the starting gap, both remaining gaps, the percentage of the starting gap each model
# removed, the paired shape contrast (lines minus curves) and percentile intervals for every quantity.
# Example (the primary analysis of this paper, deaths per 1,000 over 10 years, whole-sample standard):
#   r <- read.csv("shape_primary_replicates.csv")
#   paired_shape_contrast(r, start = "m0_all", lines = "SL_all", curves = "SF_all")
paired_shape_contrast <- function(d, start = "start", lines = "lines", curves = "curves", replicate = "replicate", level = 0.95) {
  stopifnot(is.data.frame(d), all(c(replicate, start, lines, curves) %in% names(d)), sum(d[[replicate]] == 0) == 1,
            !anyDuplicated(d[[replicate]]), is.numeric(level), length(level) == 1, level > 0, level < 1)
  p0 <- d[[replicate]] == 0; v <- d[, c(start, lines, curves)]; names(v) <- c("start", "lines", "curves")
  stopifnot(all(is.finite(unlist(v[p0, ]))))
  ok <- !p0 & stats::complete.cases(v); if (sum(ok) < 2) stop("need at least two complete replicates")
  q <- c((1 - level) / 2, 1 - (1 - level) / 2)
  est <- function(f) { x <- f(v); c(est = x[p0], stats::quantile(x[ok], q, names = FALSE)) }
  out <- rbind(start = est(function(z) z$start), lines_remaining = est(function(z) z$lines), curves_remaining = est(function(z) z$curves),
               lines_removed_pct = est(function(z) 100 * (z$start - z$lines) / z$start),
               curves_removed_pct = est(function(z) 100 * (z$start - z$curves) / z$start),
               paired_shape_contrast = est(function(z) z$lines - z$curves))
  colnames(out) <- c("estimate", "lower", "upper")
  res <- data.frame(quantity = rownames(out), out, row.names = NULL)
  attr(res, "replicates") <- sum(ok); attr(res, "failed_replicates") <- sum(!p0) - sum(ok)
  # a starting gap whose replicates cross zero makes the removed percentages unstable: flag it
  attr(res, "unstable_percentages") <- any(v$start[ok] <= 0) && any(v$start[ok] >= 0)
  res }
```
