## Supplementary material for "How much of the Black–White mortality gap Phenotypic Age accounts for in race-specific linear Cox models depends on fewer than 100 adults with extreme scores": Analysis Code: README.txt

Supplementary code. R programs and aggregate outputs
How much of the Black–White mortality gap Phenotypic Age accounts for in race-specific linear Cox models depends on fewer than 100 adults with extreme scores
Annals of Epidemiology. Michael J. Ireland, School of Health, Psychological, and Medical Sciences, University of Southern Queensland,
Ipswich, Queensland, Australia. michael.ireland@unisq.edu.au

No individual records are distributed. Every input is a public CDC file, downloaded on 18 December 2026 into one folder.
input_checksums.txt lists all 126 files with their MD5 checksums (md5sum format; check with md5sum -c input_checksums.txt
from the data folder). shared_marker_data.R reads every NHANES cycle from 1999-2000 to 2017-2018 into one person file, and
the analyses reported here use 1999-2010 and NHANES III only.

Software: R 4.5 or later with haven, survival, splines and parallel (base); ggplot2 for the figure. Session details are in
the *_sessioninfo.txt files.

Settings (environment variables): SM_DATA (folder of public files), SM_OUT (output folder), SM_SCRIPTS (folder holding
these scripts and kdm_parameters.csv), SM_B_G2, SM_B_G6 and SM_B_SHAPE (bootstrap replicates, default 2000), SM_CORES,
SM_SPEC (flexible form for shared_marker_shape.R and shared_marker_shape_checks.R, default S4), SM_PARTS (parts of
shared_marker_tail_clocks.R to run, default 1,2,3,4) and SM_CLOCK_SPECS (forms for the same-cohort clocks, default S4,S0).
With forked workers set OPENBLAS_NUM_THREADS=1.

Bootstrap: every script resamples primary sampling units within strata with the Rao-Wu rescaling (n_h - 1 units drawn
with replacement, weights multiplied by the count times n_h / (n_h - 1)), so with two units per stratum one unit is drawn
and its weight doubled. Seeds are fixed, so replicate i is the same draw in every shape program and paired across models.

Programs (each runs in a fresh R session and sources shared_marker_data.R, which builds the person file)
1. shared_marker_table1.R   eligibility flow and missingness (bw_flow_missingness.csv, Supplementary Table A1), Table 1
                            (bw_table1.csv) and early censoring and age top codes (bw_followup.csv). About a minute.
2. shared_marker_g2.R       NHANES III Klemera-Doubal rebuild and its training parameters (g2_nhanes3.csv and
                            g2_nhanes3_kdm_parameters.csv, Supplementary Tables C1 and C2).
3. shared_marker_g6.R       flow, excluded groups and analytic samples (g6_flow.csv, g6_excluded.csv, g6_samples.csv,
                            g6_crude.csv; Tables A2 and A3), weighted Schoenfeld tests (g6_ph.csv, Table A4), creatinine and
                            cystatin C (g6_cystatin.csv, Table B1), Levine-Crimmins hazard ratios (g6_levine_hr.csv, Table C2)
                            and g6_kdm8_check.csv, which reproduces kdm_parameters.csv (eight-marker Klemera-Doubal weights,
                            NHANES III aged 30-75) from the public files.
   Programs 1 to 3 also write files on analyses that this paper does not report; those files are not included.
4. shared_marker_spec.R     flexible score functions, sourced by programs 5 to 7: S4 (primary), a second-degree fractional
                            polynomial of score/100 with powers chosen by the common-curve partial likelihood; S0, a
                            restricted cubic spline with knots at the 1st, 25th, 50th, 75th, 95th and 99th percentiles; S1, S0
                            plus a 99.5th-percentile knot; S2 and S3, the S0 knot rule on the log score and on rank-normal scores.
5. shared_marker_shape.R    five survey-weighted Cox models (age and sex only, common and race-specific linear, common and
                            race-specific flexible), standardised to the whole sample, Black adults and White adults, with paired
                            contrasts and Wald tests (Table 2, Fig. 1, Table 3, Supplementary Tables A4 and E1 to E9): the
                            influence series with the highest 0.1%, 0.5%, 1% and 2.5% of scores removed (shape_series.csv),
                            excluding eGFR below 15, the NHANES III Klemera-Doubal age, 10-year logistic and complementary
                            log-log models in 1999-2008 with Cox models in the same adults, leave-one-cycle-out prediction
                            and the held-out comparison of logit, complementary log-log and Cox models (shape_link_prediction.csv),
                            the age-inclusive Phenotypic Age, the score without its red cell distribution width or creatinine
                            terms and with recalibrated creatinine (shape_score_variants.csv), each marker term dropped in turn
                            (shape_marker_drop.csv, Table E12), Schoenfeld tests for the
                            race-specific flexible model (shape_ph_flexible.csv) and the diagnostics of Table E9. Writes the
                            shape_*.csv files except those of program 6. About 30 minutes with two cores.
6. shared_marker_shape_checks.R  tie handling (shape_ties.csv, shape_ties_baseline_check.csv; Table E9 panel d), the
                            fitting-versus-averaging 2 x 2 for the highest 1% of scores (shape_fit_vs_average.csv, Table 3
                            block a) and shape_primary_replicates.csv (the primary standardised risk differences in every
                            replicate, replicate 0 = full sample). About 10 minutes.
7. shared_marker_tail_clocks.R  flexible forms S0 to S4 compared on withheld-cycle prediction and calibration
                            (tail_prediction.csv, tail_calibration.csv, tail_fp_powers.csv; Table E10 panel a), each form with
                            and without the highest 1% (tail_specs.csv, top1_composition_union.csv; Table E10 panel b), the
                            Phenotypic Age marker score, Klemera-Doubal marker sum and log homeostatic dysregulation in the
                            same 18,117 adults (clocks_samecohort.csv, clocks_distribution.csv, hd_reference.csv; Table 3
                            block b, Table E11) and the age-inclusive Phenotypic Age without its highest 1% (agein_top1.csv,
                            Table 3 block d). About 50 minutes with two cores.
8. shared_marker_shape_figure.R  Fig. 1 as a vector PDF (Fig1.pdf) from shape_primary.csv, shape_curves.csv,
                            shape_score_dist.csv and shape_series.csv. The TIFF (600 dpi) was rendered with pdftoppm.

Reusable function: paired_shape_contrast.R
   paired_shape_contrast(d, start, lines, curves, replicate, level) takes one row per resampling replicate (replicate 0 =
   full sample) holding the gap without the score, the gap remaining with group-specific lines and the gap remaining with
   group-specific curves, all from the same draws, and returns the starting gap, both remaining gaps, the percentages
   removed and the paired shape contrast (lines minus curves) with percentile intervals. It works with any survival or
   binary model. Example: paired_shape_contrast(read.csv("shape_primary_replicates.csv"), start = "m0_all", lines = "SL_all",
   curves = "SF_all") returns 11.3 (6.9, 14.9) deaths per 1,000.
