## Supplementary material for "How much of the Black–White mortality gap Phenotypic Age accounts for in race-specific linear Cox models depends on fewer than 100 adults with extreme scores": Analysis Code: shared_marker_data.R

```
# shared_marker_data.R | Supplementary code | 18 December 2026
# Builds the NHANES 1999-2018 person file and the shared helpers (survey bootstrap, Cox fitting, standardised risks)
# sourced by shared_marker_table1.R, shared_marker_g2.R, shared_marker_g6.R and shared_marker_example.R: the nine
# Phenotypic Age markers, the Klemera-Doubal markers (urea nitrogen, total cholesterol, HbA1c, systolic blood pressure)
# and diagnosed diabetes where the public files hold them. Inputs: public NHANES XPT files and NCHS 2019 public-use linked
# mortality files in SM_DATA (input_checksums.txt lists every file with its MD5 checksum).
suppressMessages({ library(haven); library(survival); library(splines); library(parallel) })
ROOT <- Sys.getenv("SM_ROOT", "/mnt/user-data/folders/Research/Biological Ageing - Shared Biomarkers in NHANES")
DD <- Sys.getenv("SM_DATA", file.path(ROOT, "data_public_nhanes"))
OUT <- Sys.getenv("SM_OUT", file.path(ROOT, "Shared_marker_revision_2026-12-17", "_working_outputs"))
CORES <- as.integer(Sys.getenv("SM_CORES", parallel::detectCores()))
wcsv <- function(x, f) { write.csv(x, file.path(OUT, f), row.names = FALSE); cat("wrote", f, "\n") }
rx <- function(f) as.data.frame(read_xpt(file.path(DD, paste0(f, ".xpt"))))
hasx <- function(f) !is.na(f) && file.exists(file.path(DD, paste0(f, ".xpt")))
pick <- function(d, c) { h <- intersect(c, names(d)); if (length(h)) as.numeric(d[[h[1]]]) else rep(NA_real_, nrow(d)) }
CY <- data.frame(cycle = c("1999-2000","2001-2002","2003-2004","2005-2006","2007-2008","2009-2010","2011-2012","2013-2014","2015-2016","2017-2018"),
  sfx = c("","_B","_C","_D","_E","_F","_G","_H","_I","_J"),
  bio = c("LAB18","L40_B","L40_C","BIOPRO_D","BIOPRO_E","BIOPRO_F","BIOPRO_G","BIOPRO_H","BIOPRO_I","BIOPRO_J"),
  cbc = c("LAB25","L25_B","L25_C","CBC_D","CBC_E","CBC_F","CBC_G","CBC_H","CBC_I","CBC_J"),
  crp = c("LAB11","L11_B","L11_C","CRP_D","CRP_E","CRP_F",NA,NA,"HSCRP_I","HSCRP_J"),
  glu = c("LAB10AM","L10AM_B","L10AM_C","GLU_D","GLU_E","GLU_F",NA,NA,"GLU_I","GLU_J"),
  tg  = c("LAB13AM","L13AM_B","L13AM_C","TRIGLY_D","TRIGLY_E","TRIGLY_F",NA,NA,"TRIGLY_I","TRIGLY_J"),
  ghb = c("LAB10","L10_B","L10_C","GHB_D","GHB_E","GHB_F",NA,NA,"GHB_I","GHB_J"),
  mort = c("1999_2000","2001_2002","2003_2004","2005_2006","2007_2008","2009_2010",NA,NA,NA,NA), stringsAsFactors = FALSE)
one_cycle <- function(i) { r <- CY[i, ]
  dm <- rx(paste0("DEMO", r$sfx)); bp <- rx(r$bio); cb <- rx(r$cbc)
  L <- list(data.frame(SEQN = dm$SEQN, cycle = r$cycle, age = dm$RIDAGEYR, sex = dm$RIAGENDR, race = dm$RIDRETH1, preg = pick(dm, "RIDEXPRG"),
      psu = dm$SDMVPSU, strata = dm$SDMVSTRA, wmec2 = pick(dm, "WTMEC2YR"), wmec4 = pick(dm, "WTMEC4YR"), edu = pick(dm, "DMDEDUC2"), pir = pick(dm, "INDFMPIR")),
    data.frame(SEQN = bp$SEQN, albumin = pick(bp, "LBDSALSI"), creat = pick(bp, "LBDSCRSI"), glucose = pick(bp, "LBDSGLSI"), alp = pick(bp, c("LBXSAPSI","LBDSAPSI")),
               bun = pick(bp, "LBXSBU"), tchol = pick(bp, "LBXSCH")),
    data.frame(SEQN = cb$SEQN, lymph = pick(cb, "LBXLYPCT"), mcv = pick(cb, "LBXMCVSI"), rdw = pick(cb, "LBXRDW"), wbc = pick(cb, "LBXWBCSI"), hgb = pick(cb, "LBXHGB")))
  if (!is.na(r$crp)) { z <- rx(r$crp)   # mg/dL; 2015-2018 high-sensitivity CRP is reported in mg/L
    L[[length(L) + 1]] <- data.frame(SEQN = z$SEQN, crp = if ("LBXHSCRP" %in% names(z)) z$LBXHSCRP / 10 else z$LBXCRP) }
  if (!is.na(r$glu)) { z <- rx(r$glu); L[[length(L) + 1]] <- data.frame(SEQN = z$SEQN, fpg = pick(z, "LBXGLU"), wsaf2 = pick(z, "WTSAF2YR"), wsaf4 = pick(z, "WTSAF4YR"))
    z <- rx(r$tg); L[[length(L) + 1]] <- data.frame(SEQN = z$SEQN, trig = pick(z, "LBXTR")) }
  if (i <= 6 || i >= 9) { z <- rx(paste0("SMQ", r$sfx)); L[[length(L) + 1]] <- data.frame(SEQN = z$SEQN, smq020 = pick(z, "SMQ020"), smq040 = pick(z, "SMQ040"))
    z <- rx(paste0("BMX", r$sfx)); L[[length(L) + 1]] <- data.frame(SEQN = z$SEQN, bmi = pick(z, "BMXBMI")) }
  if (hasx(r$ghb)) { z <- rx(r$ghb); L[[length(L) + 1]] <- data.frame(SEQN = z$SEQN, a1c = pick(z, "LBXGH")) }
  if (hasx(paste0("BPX", r$sfx))) { z <- rx(paste0("BPX", r$sfx)); s <- sapply(paste0("BPXSY", 1:4), function(v) pick(z, v)); s[!is.na(s) & s == 0] <- NA
    sb <- rowMeans(s, na.rm = TRUE); sb[is.nan(sb)] <- NA; L[[length(L) + 1]] <- data.frame(SEQN = z$SEQN, sbp = sb) }
  if (hasx(paste0("DIQ", r$sfx))) { z <- rx(paste0("DIQ", r$sfx)); L[[length(L) + 1]] <- data.frame(SEQN = z$SEQN, diq010 = pick(z, "DIQ010")) }
  if (!is.na(r$mort)) { Lm <- readLines(file.path(DD, paste0("NHANES_", r$mort, "_MORT_2019_PUBLIC.dat")))
    num <- function(a, b) suppressWarnings(as.numeric(substr(Lm, a, b)))
    L[[length(L) + 1]] <- data.frame(SEQN = num(1, 6), eligstat = num(15, 15), mortstat = num(16, 16), permth_exm = num(46, 48)) }
  out <- Reduce(function(x, y) merge(x, y, by = "SEQN", all.x = TRUE), L)
  for (v in c("crp","fpg","wsaf2","wsaf4","trig","smq020","smq040","bmi","a1c","sbp","diq010","eligstat","mortstat","permth_exm")) if (!v %in% names(out)) out[[v]] <- NA_real_
  out }
keepv <- c("SEQN","cycle","age","sex","race","preg","psu","strata","wmec2","wmec4","edu","pir","albumin","creat","glucose","alp","bun","tchol","lymph","mcv","rdw","wbc","hgb",
           "crp","fpg","wsaf2","wsaf4","trig","smq020","smq040","bmi","a1c","sbp","diq010","eligstat","mortstat","permth_exm")
ALL <- do.call(rbind, lapply(seq_len(nrow(CY)), function(i) one_cycle(i)[, keepv]))
MK <- c("albumin","creat","glucose","lncrp","lymph","mcv","rdw","alp","wbc")
# Phenotypic Age (Levine et al. 2018; corrected glucose coefficient): years per unit of each marker = coefficient / 0.09165 (divisor as printed in the 2019 correction, Liu et al. PLoS Med 2019;16:e1002760)
bP <- c(albumin = -0.0336, creat = 0.0095, glucose = 0.1953, lncrp = 0.0954, lymph = -0.0120, mcv = 0.0268, rdw = 0.3306, alp = 0.00188, wbc = 0.0554) / 0.09165
PA_CONST <- 141.50225 + (log(0.00553) + log((exp(120 * 0.0076927) - 1) / 0.0076927) - 19.9067) / 0.09165
PA_AGE <- 0.0804 / 0.09165
ALL$lncrp <- ifelse(ALL$crp > 0, log(ALL$crp), NA)
ALL$early <- ALL$cycle %in% CY$cycle[1:6]; ALL$late <- ALL$cycle %in% CY$cycle[9:10]
# combined weights (NCHS rules): 1999-2010 uses 4-year weights x 4/12 for 1999-2002 and 2-year weights x 2/12 after; 2015-2018 2-year x 1/2
ALL$wexam <- ifelse(ALL$cycle %in% CY$cycle[1:2], ALL$wmec4 * 4/12, ifelse(ALL$early, ALL$wmec2 * 2/12, ifelse(ALL$late, ALL$wmec2 / 2, NA)))
ALL$wfast <- ifelse(ALL$cycle %in% CY$cycle[1:2], ALL$wsaf4 * 4/12, ifelse(ALL$early, ALL$wsaf2 * 2/12, ifelse(ALL$late, ALL$wsaf2 / 2, NA)))
ALL$bw <- ifelse(ALL$race == 4, 1L, ifelse(ALL$race == 3, 0L, NA)); ALL$female <- as.integer(ALL$sex == 2)
ALL$tt <- pmin(ALL$permth_exm, 120); ALL$ev <- as.integer(ALL$mortstat %in% 1 & ALL$permth_exm <= 120)
ALL$smk <- ifelse(ALL$smq020 == 2, "never", ifelse(ALL$smq020 == 1 & ALL$smq040 %in% 1:2, "current", ifelse(ALL$smq020 == 1 & ALL$smq040 == 3, "former", NA)))
ALL$educ <- ifelse(ALL$edu %in% 1:5, ALL$edu, NA)
base <- ALL$age >= 20 & !(ALL$preg %in% 1); full9 <- complete.cases(ALL[, MK]); bwr <- !is.na(ALL$bw)
mortok <- ALL$eligstat %in% 1 & !is.na(ALL$mortstat) & !is.na(ALL$permth_exm)
tgok <- !is.na(ALL$trig) & ALL$trig > 0 & !is.na(ALL$fpg) & ALL$fpg > 0
pos <- function(v) !is.na(v) & v > 0
S <- list(
  exam_9910_mort = base & full9 & ALL$early & pos(ALL$wexam) & bwr & mortok,          # primary population
  exam_9910      = base & full9 & ALL$early & pos(ALL$wexam) & bwr,
  fast_9910      = base & full9 & ALL$early & pos(ALL$wfast) & tgok & mortok & bwr,   # fasting sensitivity sample
  exam_1518      = base & full9 & ALL$late & pos(ALL$wexam) & bwr,                    # replication
  fast_1518      = base & full9 & ALL$late & pos(ALL$wfast) & tgok & bwr)
TPm <- function(d) { M <- sweep(as.matrix(d[, MK]), 2, bP, "*"); colnames(M) <- paste0("t_", MK); M }
pheno <- function(d) PA_CONST + rowSums(TPm(d)) + PA_AGE * d$age
wq <- function(x, w, p) { o <- order(x); cw <- cumsum(w[o]) / sum(w); x[o][min(which(cw >= p))] }
egfr <- function(d) { scr <- d$creat / 88.4; fem <- d$sex == 2; k <- ifelse(fem, .7, .9); al <- ifelse(fem, -.241, -.302)
  142 * pmin(scr / k, 1)^al * pmax(scr / k, 1)^-1.2 * .9938^d$age * ifelse(fem, 1.012, 1) }
# PSU-level survey bootstrap: PSUs resampled within strata (n_h - 1 draws, Rao-Wu rescaling). Rows of Mp index PSUs,
# columns replicates; a person's multiplier is Mp[idx[person], b].
psu_boot <- function(strata, psu, B, seed) { set.seed(seed)
  key <- paste(strata, psu, sep = ":"); ug <- unique(data.frame(strata, key, stringsAsFactors = FALSE)); ug <- ug[order(ug$strata, ug$key), ]
  sl <- split(seq_len(nrow(ug)), ug$strata)
  Mp <- replicate(B, { m <- numeric(nrow(ug)); for (j in sl) { n <- length(j); m[j] <- tabulate(sample.int(n, n - 1, replace = TRUE), n) * n / (n - 1) }; m })
  list(Mp = matrix(Mp, nrow = nrow(ug)), idx = match(key, ug$key), keys = ug$key, npsu = nrow(ug), nstrata = length(sl)) }
ctl <- coxph.control(iter.max = 100)
cfit <- function(X, y, w) { k <- w > 0
  f <- if (ncol(y) == 2) survival::coxph.fit(X[k, , drop = FALSE], y[k], strata = NULL, offset = NULL, init = NULL, control = ctl, weights = w[k],
                                             method = "efron", rownames = NULL, resid = FALSE)
       else survival::agreg.fit(X[k, , drop = FALSE], y[k], strata = NULL, offset = NULL, init = NULL, control = ctl, weights = w[k],
                                method = "efron", rownames = NULL, resid = FALSE)
  b <- f$coefficients; names(b) <- colnames(X); b }
row_ci <- function(label, v, ...) data.frame(..., stat = label, est = v[1], lo = unname(quantile(v[-1], .025, na.rm = TRUE)), hi = unname(quantile(v[-1], .975, na.rm = TRUE)), row.names = NULL)
spl <- function(T9, logcreat = TRUE) do.call(cbind, lapply(MK, function(m) { v <- T9[, paste0("t_", m)]; if (m == "creat" && logcreat) v <- log(v)
  b <- ns(v, df = 3); colnames(b) <- paste0("s_", m, 1:3); b }))
# marginal standardised 10-year risk by group from a Cox fit (Breslow baseline at 120 months, weighted)
std_risk <- function(X, b, tt, ev, w) { k <- w > 0; X <- X[k, , drop = FALSE]; w <- w[k]; tt <- tt[k]; ev <- ev[k]
  r <- exp(drop(X %*% b)); ut <- sort(unique(tt[ev == 1 & tt <= 120]))
  o <- order(tt); cs <- rev(cumsum(rev((w * r)[o]))); first <- match(ut, tt[o])
  num <- tapply(w[ev == 1 & tt <= 120], tt[ev == 1 & tt <= 120], sum)[as.character(ut)]
  H0 <- sum(num / cs[first])
  Xb <- X; Xb[, "bw"] <- 1; Xw <- X; Xw[, "bw"] <- 0
  rB <- weighted.mean(1 - exp(-H0 * exp(drop(Xb %*% b))), w); rW <- weighted.mean(1 - exp(-H0 * exp(drop(Xw %*% b))), w)
  c(black = 100 * rB, white = 100 * rW, diff1000 = 1000 * (rB - rW)) }
cat("person file:", nrow(ALL), "records; primary population", sum(S$exam_9910_mort), "\n")
```
