## Supplementary material for "How much of the Black–White mortality gap Phenotypic Age accounts for in race-specific linear Cox models depends on fewer than 100 adults with extreme scores": Analysis Code: shared_marker_g2.R

```
# shared_marker_g2.R | Supplementary code | 18 December 2026
# Other measures of the creatinine and red cell distribution width (RDW) terms of Phenotypic Age, and the Klemera-Doubal
# age rebuilt in NHANES III. Sources shared_marker_data.R (NHANES 1999-2010 person file and survey bootstrap).
#
# Analyses (all survey-weighted; intervals are percentiles of B_G2 paired PSU bootstrap replicates, Rao-Wu rescaling,
# except the DXA analyses, which combine the five DXA imputations by Rubin's rules with bootstrap within-imputation variance):
#  1. Creatinine against lean mass: NHANES 1999-2006 DXA appendicular lean mass (five imputations).
#  2. RDW against haemoglobin, mean cell volume (MCV), serum iron, ferritin and transferrin saturation; exclusion of
#     anaemia (haemoglobin < 13 g/dL men, < 12 g/dL women), iron deficiency (ferritin < 15 ng/mL or transferrin
#     saturation < 16%) and microcytosis without iron deficiency (MCV < 80 fL); weighted prevalence of each.
#  3. NHANES III: Klemera-Doubal biological age with the 10 markers of Levine and Crimmins 2014 (CMV IgG serostatus in place
#     of CMV optical density, which the public files hold for too few participants), trained in the analytic sample
#     (Black and White adults aged 30 to 89), and its Black-White gap by term.
# The cystatin C analyses and every mortality model are in shared_marker_g6.R.
# Outputs in SM_OUT: g2_creatinine.csv (Supplementary Table B1), g2_rdw.csv and g2_prevalence.csv (Table B3, Fig. B1),
#   g2_nhanes3.csv (Table C1), g2_nhanes3_kdm_parameters.csv (Table C2), g2_sessioninfo.txt
# Settings: SM_B_G2 (default 2000), SM_CORES.
SCR <- Sys.getenv("SM_SCRIPTS", Sys.getenv("SM_OUT", file.path(Sys.getenv("SM_ROOT", "/mnt/user-data/folders/Research/Biological Ageing - Shared Biomarkers in NHANES"), "Shared_marker_revision_2026-12-17", "_working_outputs")))
source(file.path(SCR, "shared_marker_data.R"))
B <- as.integer(Sys.getenv("SM_B_G2", "2000")); t_start <- Sys.time()
HB <- c("hgb","mcv","lnsfe","lnferr","tsat"); HB3 <- c("hgb","mcv","lnsfe")
qlo <- function(v) unname(quantile(v, .025, na.rm = TRUE)); qhi <- function(v) unname(quantile(v, .975, na.rm = TRUE))
ci <- function(v, ...) data.frame(..., est = v[1], lo = qlo(v[-1]), hi = qhi(v[-1]), row.names = NULL)
runB <- function(f) { R <- do.call(rbind, mclapply(0:B, f, mc.cores = CORES, mc.preschedule = TRUE)); stopifnot(!anyNA(R[1, ])); R }

# ---------------------------------------------------------------- haematology definitions
haem <- function(d) { d$anaemia <- (d$sex == 1 & d$hgb < 13) | (d$sex == 2 & d$hgb < 12)
  d$irondef <- ifelse(is.na(d$ferr) | is.na(d$tsat), NA, d$ferr < 15 | d$tsat < 16)
  d$microNoID <- d$mcv < 80 & d$irondef %in% FALSE; d$lnsfe <- log(d$sfe); d$lnferr <- log(d$ferr); d }
rdw_resid <- function(d, covs, w) { X <- cbind(1, bw = d$bw, age = d$age, female = d$female, as.matrix(d[, covs]))
  b <- lm.wfit(X, d$rdw, w)$coefficients[covs]; mu <- colSums(as.matrix(d[, covs]) * w) / sum(w)
  d$rdw - drop(sweep(as.matrix(d[, covs]), 2, mu) %*% b) }
bwdiff <- function(d, Y, w, covs = NULL) { X <- cbind(1, bw = d$bw, age = d$age, female = d$female)
  if (length(covs)) X <- cbind(X, as.matrix(d[, covs, drop = FALSE]))
  lm.wfit(X, Y, w)$coefficients["bw", ] }

# ---------------------------------------------------------------- 1999-2010 person file with iron markers
add <- do.call(rbind, lapply(1:6, function(i) { r <- CY[i, ]; b <- rx(r$bio); m <- rx(paste0("BMX", r$sfx))
  merge(data.frame(SEQN = b$SEQN, sfe = pick(b, "LBXSIR")), data.frame(SEQN = m$SEQN, ht = pick(m, "BMXHT"), wt = pick(m, "BMXWT")), all = TRUE) }))
l06 <- rx("LAB06"); f6b <- rx("L06_B"); f40b <- rx("L40FE_B"); f6c <- rx("L06TFR_C"); f40c <- rx("L40FE_C"); fd <- rx("FERTIN_D"); fdt <- rx("FETIB_D")
fer <- rbind(data.frame(SEQN = l06$SEQN, ferr = l06$LBXFER, tsat = l06$LBXPCT),
  merge(data.frame(SEQN = f6b$SEQN, ferr = f6b$LBXFER), data.frame(SEQN = f40b$SEQN, tsat = f40b$LBDPCT), all = TRUE),
  merge(data.frame(SEQN = f6c$SEQN, ferr = f6c$LBDFER), data.frame(SEQN = f40c$SEQN, tsat = f40c$LBDPCT), all = TRUE),
  merge(data.frame(SEQN = fd$SEQN, ferr = fd$LBXFER), data.frame(SEQN = fdt$SEQN, tsat = fdt$LBDPCT), all = TRUE),
  data.frame(SEQN = rx("FERTIN_E")$SEQN, ferr = rx("FERTIN_E")$LBXFER, tsat = NA), data.frame(SEQN = rx("FERTIN_F")$SEQN, ferr = rx("FERTIN_F")$LBXFER, tsat = NA))
x <- Reduce(function(a, b) merge(a, b, by = "SEQN", all.x = TRUE), list(ALL[S$exam_9910_mort, ], add, fer))
x$tt[x$tt <= 0] <- 0.5; x$src <- x$cycle; x <- haem(x)
cat("primary population", nrow(x), "\n")
bt <- psu_boot(x$strata, x$psu, B, 20261217); stopifnot(!anyNA(bt$Mp))    # same seed and scheme as shared_marker_g6.R
wrep <- function(d, w, i, bt) if (i == 0) w else w * bt$Mp[match(paste(d$strata, d$psu, sep = ":"), bt$keys), i]

# ---------------------------------------------------------------- 1. Creatinine against DXA lean mass (1999-2006)
dxa <- do.call(rbind, lapply(c("dxx","dxx_b","dxx_c","dxx_d"), function(f) { d <- rx(f)
  data.frame(SEQN = d$SEQN, imp = d[["_MULT_"]], alm = (d$DXDLALE + d$DXDRALE + d$DXDLLLE + d$DXDRLLE) / 1000, tlm = d$DXDTOLE / 1000) }))
xd <- merge(x, dxa, by = "SEQN"); xd <- xd[!is.na(xd$alm) & !is.na(xd$tlm) & !is.na(xd$ht) & !is.na(xd$wt), ]
ids <- Reduce(intersect, lapply(1:5, function(m) xd$SEQN[xd$imp == m])); xd <- xd[xd$SEQN %in% ids, ]
cat("DXA population", length(ids), "with all five imputations\n")
yv <- c("score","t_creat","t_rdw")
dxa_one <- function(i) { out <- c()
  for (m in 1:5) { d <- xd[xd$imp == m, ]; w <- wrep(d, d$wexam, i, bt); T <- TPm(d); Y <- cbind(score = rowSums(T), t_creat = T[, "t_creat"], t_rdw = T[, "t_rdw"])
    for (a in c("base","alm","alm_ht_wt","tlm_ht_wt")) { cv <- switch(a, base = NULL, alm = "alm", alm_ht_wt = c("alm","ht","wt"), tlm_ht_wt = c("tlm","ht","wt"))
      g <- bwdiff(d, Y, w, cv); out[paste(m, a, names(g), sep = ".")] <- g } }
  out }
RD <- runB(dxa_one)
rubin <- function(f, label, ...) { est <- sapply(1:5, function(m) f(RD[1, , drop = FALSE], m)); W <- sapply(1:5, function(m) var(f(RD[-1, , drop = FALSE], m), na.rm = TRUE))
  Tv <- mean(W) + (1 + 1/5) * var(est); data.frame(..., stat = label, est = mean(est), lo = mean(est) - 1.96 * sqrt(Tv), hi = mean(est) + 1.96 * sqrt(Tv), row.names = NULL) }
g <- function(a, v) function(R, m) R[, paste(m, a, v, sep = ".")]
crt <- list()
for (a in c("base","alm","alm_ht_wt","tlm_ht_wt")) crt[[a]] <- rbind(
  rubin(g(a, "t_creat"), "creatinine term contribution (years)", analysis = "DXA lean mass 1999-2006", adjustment = a),
  rubin(function(R, m) 100 * R[, paste(m, a, "t_creat", sep = ".")] / R[, paste(m, "base", "score", sep = ".")], "creatinine term, % of unadjusted gap", analysis = "DXA lean mass 1999-2006", adjustment = a),
  rubin(function(R, m) 100 * R[, paste(m, a, "t_creat", sep = ".")] / R[, paste(m, "base", "t_creat", sep = ".")], "creatinine term retained (%)", analysis = "DXA lean mass 1999-2006", adjustment = a),
  rubin(g(a, "t_rdw"), "RDW term contribution (years)", analysis = "DXA lean mass 1999-2006", adjustment = a))
crt <- do.call(rbind, crt)
crt <- rbind(crt, rubin(g("base", "score"), "Black-White Phenotypic Age gap (years)", analysis = "DXA lean mass 1999-2006", adjustment = "base"))
crt$n <- length(ids); crt$deaths <- sum(xd$ev[xd$imp == 1]); crt$replicates <- B; crt$imputations <- 5
cat("DXA done", format(Sys.time() - t_start), "\n")

# ---------------------------------------------------------------- NHANES III person file
sas_pos <- function(f) { L <- gsub("\r", "", readLines(file.path(DD, f), warn = FALSE)); L <- L[(grep("^\\s*INPUT", L)[1] + 1):length(L)]
  m <- regmatches(L, regexec("^\\s+([A-Z0-9_]+)\\s+([0-9]+)(-([0-9]+))?\\s*$", L)); m <- m[lengths(m) > 0]
  d <- do.call(rbind, lapply(m, function(z) data.frame(v = z[2], a = as.integer(z[3]), b = ifelse(z[5] == "", as.integer(z[3]), as.integer(z[5])))))
  d[!duplicated(d$v), ] }
rdat <- function(f, sasf, vars) { P <- sas_pos(sasf); P <- P[match(vars, P$v), ]; stopifnot(!anyNA(P$a))
  L <- readLines(file.path(DD, f)); x <- as.data.frame(lapply(seq_len(nrow(P)), function(i) suppressWarnings(as.numeric(substr(L, P$a[i], P$b[i])))))
  names(x) <- vars; x }
lab3 <- rdat("lab.dat", "lab.sas", c("SEQN","HSAGEIR","HSSEX","DMARETHN","SDPPSU6","SDPSTRA6","WTPFEX6","AMP","CEP","SGP","CRP","LMPPCNT","MVPSI","RWP","APPSI","WCP","GHP","BUP","TCP","FRP","FEP","PXP","HGP"))
ex3 <- rdat("exam.dat", "exam.sas", c("SEQN","PEPMNK1R","SPPFEV1"))
Lm <- readLines(file.path(DD, "NHANES_III_MORT_2019_PUBLIC.dat")); n3m <- function(a, b) suppressWarnings(as.numeric(substr(Lm, a, b)))
m3 <- data.frame(SEQN = n3m(1, 5), eligstat = n3m(15, 15), mortstat = n3m(16, 16), ucod = n3m(17, 19), permth_exm = n3m(46, 48))
cmv <- as.data.frame(haven::read_xpt(file.path(DD, "cmv.xpt")))
n3 <- Reduce(function(a, b) merge(a, b, by = "SEQN", all.x = TRUE), list(lab3, ex3, m3, data.frame(SEQN = cmv$SEQN, cmvpos = ifelse(cmv$CVP_IGG == 1, 1, ifelse(cmv$CVP_IGG == 2, 0, NA)))))
nh <- function(v, cut) ifelse(v >= cut, NA, v)
n3 <- within(n3, { age <- HSAGEIR; sex <- HSSEX; bw <- ifelse(DMARETHN == 2, 1, ifelse(DMARETHN == 1, 0, NA)); female <- as.integer(sex == 2)
  psu <- SDPPSU6; strata <- SDPSTRA6 + 1000; wexam <- WTPFEX6
  albumin <- 10 * nh(AMP, 88); creat <- 88.4 * nh(CEP, 88); glucose <- nh(SGP, 888) / 18.016; crp <- nh(CRP, 88); lncrp <- log(crp)
  lymph <- nh(LMPPCNT, 888); mcv <- nh(MVPSI, 888); rdw <- nh(RWP, 888); alp <- nh(APPSI, 8888); wbc <- nh(WCP, 888)
  a1c <- nh(GHP, 88); bun <- nh(BUP, 888); tchol <- nh(TCP, 888); sbp <- nh(PEPMNK1R, 888); fev1 <- nh(SPPFEV1, 8888)
  hgb <- nh(HGP, 888); sfe <- nh(FEP, 888); tsat <- nh(PXP, 888); ferr <- nh(FRP, 8888); src <- "NHANES III" })
n3 <- haem(n3)
pop3 <- n3$bw %in% 0:1 & n3$age >= 30 & n3$age <= 89 & n3$eligstat %in% 1 & n3$wexam > 0
# two NHANES III pseudo-strata hold one pseudo-PSU among these adults: each is collapsed with the adjacent stratum (PSU labels kept distinct)
np <- tapply(n3$psu[pop3], n3$strata[pop3], function(v) length(unique(v))); one_psu <- as.numeric(names(np)[np == 1])
n3$psu <- n3$strata * 10 + n3$psu
for (s1 in one_psu) { nb <- setdiff(as.numeric(names(np)), one_psu); n3$strata[n3$strata == s1] <- nb[which.min(abs(nb - s1))] }
cat("NHANES III strata collapsed:", length(one_psu), "\n")
bt3 <- psu_boot(n3$strata[pop3], n3$psu[pop3], B, 19881994); stopifnot(!anyNA(bt3$Mp))

# ---------------------------------------------------------------- 2. RDW against haematology (1999-2010, 1999-2002, NHANES III)
p3 <- n3[pop3 & complete.cases(n3[, MK]), ]
rdw_one <- function(d, i, bts) { w <- wrep(d, d$wexam, i, bts); T <- TPm(d); Y <- cbind(score = rowSums(T), t_rdw = T[, "t_rdw"]); out <- c()
  for (a in names(ADJ)) { cv <- ADJ[[a]]; k <- complete.cases(d[, cv, drop = FALSE]); gg <- bwdiff(d[k, ], Y[k, , drop = FALSE], w[k], cv); out[paste0(a, ".", names(gg))] <- gg }
  for (e in names(EXC)) { k <- EXC[[e]](d); gg <- bwdiff(d[k, ], Y[k, , drop = FALSE], w[k]); out[paste0(e, ".", names(gg))] <- gg }
  out }
EXC <- list(no_anaemia_no_microcytosis = function(d) !d$anaemia & d$mcv >= 80,
            replete = function(d) !d$anaemia & d$irondef %in% FALSE & !d$microNoID)
rdw_rows <- list()
for (s in c("primary 1999-2010", "1999-2002 (iron markers measured in all)", "NHANES III aged 30-89")) {
  d <- switch(s, "primary 1999-2010" = x, "1999-2002 (iron markers measured in all)" = x[x$cycle %in% CY$cycle[1:2] & complete.cases(x[, HB]), ], p3[complete.cases(p3[, HB]), ])
  ADJ <- if (s == "primary 1999-2010") list(none = character(), hgb = "hgb", hgb_mcv = c("hgb","mcv"), hgb_mcv_iron = HB3) else
         list(none = character(), hgb = "hgb", hgb_mcv = c("hgb","mcv"), hgb_mcv_iron = HB3, full = HB)
  if (s == "primary 1999-2010") d <- d[complete.cases(d[, HB3]), ]
  E <- if (s == "primary 1999-2010") EXC[1] else EXC
  EXC0 <- EXC; EXC <- E
  R <- runB(function(i) rdw_one(d, i, if (grepl("NHANES III", s)) bt3 else bt)); EXC <- EXC0
  for (a in c(names(ADJ), names(E))) {
    nn <- if (a %in% names(E)) sum(E[[a]](d)) else nrow(d)
    rdw_rows[[paste(s, a)]] <- rbind(ci(R[, paste0(a, ".t_rdw")], sample = s, analysis = a, stat = "RDW term contribution (years)", n = nn),
      ci(R[, paste0(a, ".score")], sample = s, analysis = a, stat = "Black-White Phenotypic Age gap (years)", n = nn),
      ci(100 * R[, paste0(a, ".t_rdw")] / R[, paste0(a, ".score")], sample = s, analysis = a, stat = "RDW term, % of gap in the same adults", n = nn),
      ci(100 * R[, paste0(a, ".t_rdw")] / R[, "none.t_rdw"], sample = s, analysis = a, stat = "RDW term retained (%)", n = nn)) }
  cat("RDW:", s, format(Sys.time() - t_start), "\n") }
rdw_rows <- do.call(rbind, rdw_rows); rdw_rows$replicates <- B
prev <- do.call(rbind, lapply(list(`1999-2002` = x[x$cycle %in% CY$cycle[1:2] & complete.cases(x[, HB]), ], `NHANES III aged 30-89` = p3[complete.cases(p3[, HB]), ]), function(d)
  do.call(rbind, lapply(c("anaemia","irondef","microNoID"), function(v) data.frame(item = v, black = 100 * weighted.mean(d[[v]][d$bw == 1], d$wexam[d$bw == 1]),
    white = 100 * weighted.mean(d[[v]][d$bw == 0], d$wexam[d$bw == 0]), n = nrow(d))))))
prev$sample <- rep(c("1999-2002", "NHANES III aged 30-89"), each = 3)

# ---------------------------------------------------------------- 3. NHANES III: Levine-Crimmins Klemera-Doubal age and Phenotypic Age
K10 <- c("lncrp","creat","a1c","sbp","albumin","tchol","cmvpos","alp","fev1","bun")
kdm_train <- function(tr, mk) { fk <- t(sapply(mk, function(v) { f <- lm(tr[[v]] ~ tr$age); c(q = coef(f)[[1]], k = coef(f)[[2]], s = sigma(f), r = cor(tr[[v]], tr$age)) }))
  wK <- fk[, "k"] / fk[, "s"]^2; den0 <- sum((fk[, "k"] / fk[, "s"])^2)
  BAE <- as.vector(sweep(as.matrix(tr[, mk]), 2, fk[, "q"]) %*% wK) / den0
  rchar <- sum(fk[, "r"]^2 / sqrt(1 - fk[, "r"]^2)) / sum(abs(fk[, "r"]) / sqrt(1 - fk[, "r"]^2))
  sBA2 <- var(BAE - tr$age) - ((1 - rchar^2) / rchar^2) * ((max(tr$age) - min(tr$age))^2 / (12 * length(mk))); den <- den0 + 1 / sBA2
  list(mk = mk, fit = fk, w = wK / den, a = 1 / (sBA2 * den), c0 = -sum(fk[, "q"] * wK) / den, sBA2 = sBA2) }
kterms <- function(d, K) { M <- sweep(as.matrix(d[, K$mk]), 2, K$w, "*"); colnames(M) <- paste0("t_", K$mk); M }
d3 <- n3[pop3 & complete.cases(n3[, K10]), ]; K <- kdm_train(d3, K10)
wcsv(data.frame(marker = K10, intercept = K$fit[, "q"], age_slope = K$fit[, "k"], rmse = K$fit[, "s"], r_age = K$fit[, "r"], weight_per_unit = K$w, sBA2 = K$sBA2, age_weight = K$a, constant = K$c0), "g2_nhanes3_kdm_parameters.csv")
nh3_gap <- function(d, T, i) { w <- wrep(d, d$wexam, i, bt3); G <- bwdiff(d, cbind(score = rowSums(T), T), w); out <- c(); out[paste0("gap.", names(G))] <- G; out }
nh3 <- list()
for (cl in c("KDM10", "Phenotypic Age")) {
  d <- if (cl == "Phenotypic Age") n3[pop3 & complete.cases(n3[, MK]), ] else d3
  T <- if (cl == "Phenotypic Age") TPm(d) else kterms(d, K)
  R <- runB(function(i) nh3_gap(d, T, i))
  gp <- do.call(rbind, lapply(colnames(T), function(v) rbind(ci(R[, paste0("gap.", v)], clock = cl, model = v, stat = "contribution to Black-White gap (years)"),
    ci(100 * R[, paste0("gap.", v)] / R[, "gap.score"], clock = cl, model = v, stat = "share of gap (%)"))))
  z <- rbind(ci(R[, "gap.score"], clock = cl, model = "all", stat = "Black-White gap (years)"), gp)
  z$n <- nrow(d); z$n_black <- sum(d$bw == 1); z$replicates <- B
  nh3[[cl]] <- z; cat("NHANES III:", cl, format(Sys.time() - t_start), "\n") }
nh3 <- do.call(rbind, nh3)

wcsv(crt, "g2_creatinine.csv"); wcsv(rdw_rows, "g2_rdw.csv"); wcsv(nh3, "g2_nhanes3.csv"); wcsv(prev, "g2_prevalence.csv")
writeLines(capture.output(sessionInfo()), file.path(OUT, "g2_sessioninfo.txt"))
```
