## Supplementary material for "How much of the Black–White mortality gap Phenotypic Age accounts for in race-specific linear Cox models depends on fewer than 100 adults with extreme scores": Analysis Code: shared_marker_g6.R

```
# shared_marker_g6.R | Supplementary code | 18 December 2026
# Analyses for the paper's mortality and decomposition results, self-contained (repeats the data set-up of shared_marker_g2.R
# without its bootstrap sections). Survey-weighted throughout, 2,000 paired PSU bootstrap replicates (SM_B_G6), Rao-Wu
# rescaling within strata (m_h = n_h - 1: with two PSUs one is drawn and its weight doubled).
# The marker groups (haematology: RDW, MCV, white cell count, lymphocyte %; kidney: creatinine; metabolic and inflammatory:
# albumin, glucose, log CRP, alkaline phosphatase) were set by system after an earlier analysis of the RDW and creatinine terms.
#  1. Flow into every analytic sample, with the Hispanic and other adults excluded (g6_flow.csv, g6_excluded.csv, g6_samples.csv).
#  2. Score decomposition by term and by group, net and absolute shares, gap without each group, in 1999-2010 (examination and
#     inverse-probability weights), 2015-2018 and NHANES III (g6_decomposition.csv).
#  3. Mortality. Estimand: standardised Black-White risk difference per 1,000 by 10 years. Specifications for each score:
#     common-coefficient model (Cox, baseline hazard by race, one coefficient each for age, sex and score); slope-only model
#     (the same plus score x Black); separate models (a Cox model in each race); and, for the clocks, the common-coefficient and
#     slope-only models on attained age with a baseline hazard by race and sex. Score coefficients by race, the change in 10-year
#     risk per score year by race, paired contrasts, and a Shapley split of the clock's reduction among the three groups
#     (g6_mortality.csv, g6_shapley.csv). Weighted Schoenfeld tests (g6_ph.csv). Crude risks and follow-up (g6_crude.csv).
#  4. Inverse-probability weights for complete markers and mortality linkage (sections 2 and 3).
#  5. Creatinine term with measured and cystatin-equivalent creatinine, paired (g6_cystatin.csv).
#  6. Levine-Crimmins specification in the NHANES III rebuild: proportional hazards with race as a covariate, and the race x
#     clock interaction (g6_levine_hr.csv).
#  7. Reproduction of kdm_parameters.csv (g6_kdm8_check.csv).
SCR <- Sys.getenv("SM_SCRIPTS", ".")
source(file.path(SCR, "shared_marker_data.R"))
B <- as.integer(Sys.getenv("SM_B_G6", "2000")); t_start <- Sys.time()
HB <- c("hgb","mcv","lnsfe","lnferr","tsat"); HB3 <- c("hgb","mcv","lnsfe")
qlo <- function(v) unname(quantile(v, .025, na.rm = TRUE)); qhi <- function(v) unname(quantile(v, .975, na.rm = TRUE))
ci <- function(v, ...) data.frame(..., est = v[1], lo = qlo(v[-1]), hi = qhi(v[-1]), row.names = NULL)
FAILED <- c()   # replicates whose fits failed are set to missing and counted, never silently dropped
runB <- function(f, label = deparse(substitute(f))) {
  L <- mclapply(0:B, function(i) tryCatch(f(i), error = function(e) NULL), mc.cores = CORES, mc.preschedule = TRUE)
  ok <- vapply(L, function(v) is.numeric(v) && !inherits(v, "try-error"), logical(1)); stopifnot(ok[1]); nm <- names(L[[1]])
  R <- t(vapply(seq_along(L), function(j) if (ok[j]) unname(L[[j]][nm]) else rep(NA_real_, length(nm)), numeric(length(nm)))); colnames(R) <- nm
  stopifnot(!anyNA(R[1, ])); FAILED[label] <<- sum(!ok); cat("replicates failed:", label, sum(!ok), "of", B, "\n"); R }
# ---------------------------------------------------------------- kidney equations and calibrations
egfr_cys <- function(cys, age, fem) 133 * pmin(cys / 0.8, 1)^-0.499 * pmax(cys / 0.8, 1)^-1.328 * 0.996^age * ifelse(fem, 0.932, 1)
egfr_cr21 <- function(scr, age, fem) { k <- ifelse(fem, .7, .9); a <- ifelse(fem, -.241, -.302)
  142 * pmin(scr / k, 1)^a * pmax(scr / k, 1)^-1.2 * .9938^age * ifelse(fem, 1.012, 1) }
inv_cr21 <- function(g, age, fem) { k <- ifelse(fem, .7, .9); a <- ifelse(fem, -.241, -.302)   # creatinine (mg/dL) with eGFR g
  r <- g / (142 * .9938^age * ifelse(fem, 1.012, 1)); k * ifelse(r >= 1, r^(1 / a), r^(-1 / 1.2)) }
stopifnot(max(abs(inv_cr21(egfr_cr21(c(.5, .9, 1.4, 3), c(30, 50, 70, 80), c(TRUE, FALSE, TRUE, FALSE)), c(30, 50, 70, 80), c(TRUE, FALSE, TRUE, FALSE)) - c(.5, .9, 1.4, 3))) < 1e-9)
std_cr <- function(raw, src) ifelse(src == "1999-2000", 1.013 * raw + 0.147, ifelse(src == "NHANES III", 0.960 * raw - 0.184, raw))
raw_cr <- function(std, src) ifelse(src == "1999-2000", (std - 0.147) / 1.013, ifelse(src == "NHANES III", (std + 0.184) / 0.960, std))
cys_ifcc <- function(raw, src) ifelse(src == "NHANES III", 1.12 * (0.022 + 0.80 * raw), 1.12 * (raw - 0.12))
kidney <- function(d) { d$fem <- d$sex == 2; d$cys <- cys_ifcc(d$cys_raw, d$src)
  d$egfrcys <- egfr_cys(d$cys, d$age, d$fem); d$egfrcr <- egfr_cr21(std_cr(d$creat / 88.4, d$src), d$age, d$fem)
  d$creat_cys <- 88.4 * raw_cr(inv_cr21(d$egfrcys, d$age, d$fem), d$src); d }
haem <- function(d) { d$anaemia <- (d$sex == 1 & d$hgb < 13) | (d$sex == 2 & d$hgb < 12)
  d$irondef <- ifelse(is.na(d$ferr) | is.na(d$tsat), NA, d$ferr < 15 | d$tsat < 16)
  d$microNoID <- d$mcv < 80 & d$irondef %in% FALSE; d$lnsfe <- log(d$sfe); d$lnferr <- log(d$ferr); d }
TPs <- function(d, cr = d$creat, rd = d$rdw) { d$creat <- cr; d$rdw <- rd; TPm(d) }
rdw_resid <- function(d, covs, w) { X <- cbind(1, bw = d$bw, age = d$age, female = d$female, as.matrix(d[, covs]))
  b <- lm.wfit(X, d$rdw, w)$coefficients[covs]; mu <- colSums(as.matrix(d[, covs]) * w) / sum(w)
  d$rdw - drop(sweep(as.matrix(d[, covs]), 2, mu) %*% b) }
bwdiff <- function(d, Y, w, covs = NULL) { X <- cbind(1, bw = d$bw, age = d$age, female = d$female)
  if (length(covs)) X <- cbind(X, as.matrix(d[, covs, drop = FALSE]))
  lm.wfit(X, Y, w)$coefficients["bw", ] }

# ---------------------------------------------------------------- 1999-2010 person file with iron, cystatin C and DXA
add <- do.call(rbind, lapply(1:6, function(i) { r <- CY[i, ]; b <- rx(r$bio); m <- rx(paste0("BMX", r$sfx))
  merge(data.frame(SEQN = b$SEQN, sfe = pick(b, "LBXSIR")), data.frame(SEQN = m$SEQN, ht = pick(m, "BMXHT"), wt = pick(m, "BMXWT")), all = TRUE) }))
l06 <- rx("LAB06"); f6b <- rx("L06_B"); f40b <- rx("L40FE_B"); f6c <- rx("L06TFR_C"); f40c <- rx("L40FE_C"); fd <- rx("FERTIN_D"); fdt <- rx("FETIB_D")
fer <- rbind(data.frame(SEQN = l06$SEQN, ferr = l06$LBXFER, tsat = l06$LBXPCT),
  merge(data.frame(SEQN = f6b$SEQN, ferr = f6b$LBXFER), data.frame(SEQN = f40b$SEQN, tsat = f40b$LBDPCT), all = TRUE),
  merge(data.frame(SEQN = f6c$SEQN, ferr = f6c$LBDFER), data.frame(SEQN = f40c$SEQN, tsat = f40c$LBDPCT), all = TRUE),
  merge(data.frame(SEQN = fd$SEQN, ferr = fd$LBXFER), data.frame(SEQN = fdt$SEQN, tsat = fdt$LBDPCT), all = TRUE),
  data.frame(SEQN = rx("FERTIN_E")$SEQN, ferr = rx("FERTIN_E")$LBXFER, tsat = NA), data.frame(SEQN = rx("FERTIN_F")$SEQN, ferr = rx("FERTIN_F")$LBXFER, tsat = NA))
cys <- rbind(as.data.frame(rx("SSCYST_A")[, c("SEQN","SSCYPC","WTSCY4YR")]), as.data.frame(rx("SSCYST_B")[, c("SEQN","SSCYPC","WTSCY4YR")])); names(cys) <- c("SEQN","cys_raw","wcys")
x <- Reduce(function(a, b) merge(a, b, by = "SEQN", all.x = TRUE), list(ALL[S$exam_9910_mort, ], add, fer, cys))
x$tt[x$tt <= 0] <- 0.5; x$src <- x$cycle; x <- haem(x)
cat("primary population", nrow(x), "\n")
bt <- psu_boot(x$strata, x$psu, B, 20261217); stopifnot(!anyNA(bt$Mp))    # same seed and scheme as shared_marker_g2.R
wrep <- function(d, w, i, bt) if (i == 0) w else w * bt$Mp[match(paste(d$strata, d$psu, sep = ":"), bt$keys), i]

# ---------------------------------------------------------------- NHANES III person file
sas_pos <- function(f) { L <- gsub("\r", "", readLines(file.path(DD, f), warn = FALSE)); L <- L[(grep("^\\s*INPUT", L)[1] + 1):length(L)]
  m <- regmatches(L, regexec("^\\s+([A-Z0-9_]+)\\s+([0-9]+)(-([0-9]+))?\\s*$", L)); m <- m[lengths(m) > 0]
  d <- do.call(rbind, lapply(m, function(z) data.frame(v = z[2], a = as.integer(z[3]), b = ifelse(z[5] == "", as.integer(z[3]), as.integer(z[5])))))
  d[!duplicated(d$v), ] }
rdat <- function(f, sasf, vars) { P <- sas_pos(sasf); P <- P[match(vars, P$v), ]; stopifnot(!anyNA(P$a))
  L <- readLines(file.path(DD, f)); x <- as.data.frame(lapply(seq_len(nrow(P)), function(i) suppressWarnings(as.numeric(substr(L, P$a[i], P$b[i])))))
  names(x) <- vars; x }
lab3 <- rdat("lab.dat", "lab.sas", c("SEQN","HSAGEIR","HSSEX","DMARETHN","SDPPSU6","SDPSTRA6","WTPFEX6","AMP","CEP","SGP","CRP","LMPPCNT","MVPSI","RWP","APPSI","WCP","GHP","BUP","TCP","FRP","FEP","PXP","HGP"))
ex3 <- rdat("exam.dat", "exam.sas", c("SEQN","PEPMNK1R","SPPFEV1","SPPFVC","BMPHT"))
Lm <- readLines(file.path(DD, "NHANES_III_MORT_2019_PUBLIC.dat")); n3m <- function(a, b) suppressWarnings(as.numeric(substr(Lm, a, b)))
m3 <- data.frame(SEQN = n3m(1, 5), eligstat = n3m(15, 15), mortstat = n3m(16, 16), ucod = n3m(17, 19), permth_exm = n3m(46, 48))
cmv <- as.data.frame(haven::read_xpt(file.path(DD, "cmv.xpt"))); cy3 <- as.data.frame(haven::read_xpt(file.path(DD, "sscystat.xpt")))
n3 <- Reduce(function(a, b) merge(a, b, by = "SEQN", all.x = TRUE), list(lab3, ex3, m3, data.frame(SEQN = cmv$SEQN, cmvpos = ifelse(cmv$CVP_IGG == 1, 1, ifelse(cmv$CVP_IGG == 2, 0, NA))),
  data.frame(SEQN = cy3$SEQN, cys_raw = cy3$SSCYSTAT, wcys = cy3$WTCYPEX6)))
nh <- function(v, cut) ifelse(v >= cut, NA, v)
n3 <- within(n3, { age <- HSAGEIR; sex <- HSSEX; bw <- ifelse(DMARETHN == 2, 1, ifelse(DMARETHN == 1, 0, NA)); female <- as.integer(sex == 2)
  psu <- SDPPSU6; strata <- SDPSTRA6 + 1000; wexam <- WTPFEX6
  albumin <- 10 * nh(AMP, 88); creat <- 88.4 * nh(CEP, 88); glucose <- nh(SGP, 888) / 18.016; crp <- nh(CRP, 88); lncrp <- log(crp)
  lymph <- nh(LMPPCNT, 888); mcv <- nh(MVPSI, 888); rdw <- nh(RWP, 888); alp <- nh(APPSI, 8888); wbc <- nh(WCP, 888)
  a1c <- nh(GHP, 88); bun <- nh(BUP, 888); tchol <- nh(TCP, 888); sbp <- nh(PEPMNK1R, 888); fev1 <- nh(SPPFEV1, 8888); fvc <- nh(SPPFVC, 88888); height <- nh(BMPHT, 8888)
  hgb <- nh(HGP, 888); sfe <- nh(FEP, 888); tsat <- nh(PXP, 888); ferr <- nh(FRP, 8888); src <- "NHANES III" })
n3 <- haem(n3)
pop3 <- n3$bw %in% 0:1 & n3$age >= 30 & n3$age <= 89 & n3$eligstat %in% 1 & n3$wexam > 0
n3$tt <- pmax(pmin(n3$permth_exm, 216), 0.5); n3$ev <- as.integer(n3$mortstat %in% 1 & n3$permth_exm <= 216 & !(n3$ucod %in% 4))   # Levine-Crimmins specification
n3$tt10 <- pmax(pmin(n3$permth_exm, 120), 0.5); n3$ev10 <- as.integer(n3$mortstat %in% 1 & n3$permth_exm <= 120)                # this paper's specification
# two NHANES III pseudo-strata hold one pseudo-PSU among these adults: each is collapsed with the adjacent stratum (PSU labels kept distinct)
np <- tapply(n3$psu[pop3], n3$strata[pop3], function(v) length(unique(v))); one_psu <- as.numeric(names(np)[np == 1])
n3$psu <- n3$strata * 10 + n3$psu
for (s1 in one_psu) { nb <- setdiff(as.numeric(names(np)), one_psu); n3$strata[n3$strata == s1] <- nb[which.min(abs(nb - s1))] }
cat("NHANES III strata collapsed:", length(one_psu), "\n")
bt3 <- psu_boot(n3$strata[pop3], n3$psu[pop3], B, 19881994); stopifnot(!anyNA(bt3$Mp))

xc <- kidney(x[!is.na(x$cys_raw) & (x$wcys > 0) %in% TRUE & complete.cases(x[, HB]), ])
pc <- n3[pop3 & complete.cases(n3[, MK]) & !is.na(n3$cys_raw) & (n3$wcys > 0) %in% TRUE & complete.cases(n3[, HB]), ]; pc$tt <- pc$tt10; pc$ev <- pc$ev10; pc <- kidney(pc)
pl <- rbind(xc[, intersect(names(xc), names(pc))], pc[, intersect(names(xc), names(pc))]); pl$survey <- ifelse(pl$src == "NHANES III", "NHANES III", "1999-2002")
cat("cystatin samples: 1999-2002", nrow(xc), "(deaths", sum(xc$ev), ") NHANES III", nrow(pc), "(deaths", sum(pc$ev), ")\n")
p3 <- n3[pop3 & complete.cases(n3[, MK]), ]
K10 <- c("lncrp","creat","a1c","sbp","albumin","tchol","cmvpos","alp","fev1","bun")
kdm_train <- function(tr, mk) { fk <- t(sapply(mk, function(v) { f <- lm(tr[[v]] ~ tr$age); c(q = coef(f)[[1]], k = coef(f)[[2]], s = sigma(f), r = cor(tr[[v]], tr$age)) }))
  wK <- fk[, "k"] / fk[, "s"]^2; den0 <- sum((fk[, "k"] / fk[, "s"])^2)
  BAE <- as.vector(sweep(as.matrix(tr[, mk]), 2, fk[, "q"]) %*% wK) / den0
  rchar <- sum(fk[, "r"]^2 / sqrt(1 - fk[, "r"]^2)) / sum(abs(fk[, "r"]) / sqrt(1 - fk[, "r"]^2))
  sBA2 <- var(BAE - tr$age) - ((1 - rchar^2) / rchar^2) * ((max(tr$age) - min(tr$age))^2 / (12 * length(mk))); den <- den0 + 1 / sBA2
  list(mk = mk, fit = fk, w = wK / den, a = 1 / (sBA2 * den), c0 = -sum(fk[, "q"] * wK) / den, sBA2 = sBA2) }
kterms <- function(d, K) { M <- sweep(as.matrix(d[, K$mk]), 2, K$w, "*"); colnames(M) <- paste0("t_", K$mk); M }
d3 <- n3[pop3 & complete.cases(n3[, K10]), ]; K <- kdm_train(d3, K10); K9 <- kdm_train(d3, setdiff(K10, "cmvpos"))


# ================================================================ 1. Flow for every analytic sample
byr <- function(k, bw) c(black = sum(k & bw %in% 1), white = sum(k & bw %in% 0), all = sum(k & bw %in% 0:1))
fl <- list()
e0 <- base & ALL$early & bwr; e1 <- e0 & pos(ALL$wexam); e2 <- e1 & full9; e3 <- e2 & mortok
fl[[1]] <- data.frame(sample = "NHANES 1999-2010 primary", step = c("Black or White, aged 20+, not pregnant, interviewed", "examined", "all nine Phenotypic Age markers", "eligible for mortality linkage"), rbind(byr(e0, ALL$bw), byr(e1, ALL$bw), byr(e2, ALL$bw), byr(e3, ALL$bw)))
fl[[2]] <- data.frame(sample = "NHANES 1999-2010 primary", step = "with serum iron (haematology-adjusted RDW)", rbind(byr(complete.cases(x[, HB3]), x$bw)))
d06 <- x$cycle %in% CY$cycle[1:4]; dxa_ids <- unique(as.data.frame(rx("dxx"))$SEQN)
dxa_ids <- unique(c(dxa_ids, rx("dxx_b")$SEQN, rx("dxx_c")$SEQN, rx("dxx_d")$SEQN))
fl[[3]] <- data.frame(sample = "DXA 1999-2006", step = c("primary population 1999-2006", "with DXA record"), rbind(byr(d06, x$bw), byr(d06 & x$SEQN %in% dxa_ids, x$bw)))
d02 <- x$cycle %in% CY$cycle[1:2]
fl[[4]] <- data.frame(sample = "Cystatin C 1999-2002", step = c("primary population 1999-2002", "cystatin C measured with positive weight", "complete haemoglobin, MCV and iron markers"),
  rbind(byr(d02, x$bw), byr(d02 & !is.na(x$cys_raw) & (x$wcys > 0) %in% TRUE, x$bw), byr(d02 & !is.na(x$cys_raw) & (x$wcys > 0) %in% TRUE & complete.cases(x[, HB]), x$bw)))
q0 <- n3$bw %in% 0:1 & n3$age >= 30 & n3$age <= 89; q1 <- q0 & n3$wexam > 0; q2 <- q1 & n3$eligstat %in% 1
fl[[5]] <- data.frame(sample = "NHANES III", step = c("Black or White, aged 30-89, in the laboratory file", "positive examination weight", "eligible for mortality linkage",
  "all 10 Klemera-Doubal markers", "all nine Phenotypic Age markers", "Phenotypic Age markers and iron markers", "and cystatin C with positive weight"),
  rbind(byr(q0, n3$bw), byr(q1, n3$bw), byr(q2, n3$bw), byr(q2 & complete.cases(n3[, K10]), n3$bw), byr(q2 & complete.cases(n3[, MK]), n3$bw),
        byr(q2 & complete.cases(n3[, c(MK, HB)]), n3$bw), byr(q2 & complete.cases(n3[, c(MK, HB)]) & !is.na(n3$cys_raw) & (n3$wcys > 0) %in% TRUE, n3$bw)))
l0 <- base & ALL$late & bwr; l1 <- l0 & pos(ALL$wexam)
fl[[6]] <- data.frame(sample = "NHANES 2015-2018", step = c("Black or White, aged 20+, not pregnant, interviewed", "examined", "all nine Phenotypic Age markers"),
  rbind(byr(l0, ALL$bw), byr(l1, ALL$bw), byr(l1 & full9, ALL$bw)))
wcsv(do.call(rbind, fl), "g6_flow.csv")


# excluded race and ethnicity groups (interviewed adults aged 20 or over, not pregnant; NHANES III aged 30-89 in the laboratory file)
rx_lab <- c("1" = "Mexican American", "2" = "Other Hispanic", "5" = "Other race, including multiracial")
exc <- do.call(rbind, lapply(names(rx_lab), function(k) data.frame(sample = c("NHANES 1999-2010", "NHANES 2015-2018"), group = rx_lab[[k]],
  n = c(sum(base & ALL$early & ALL$race %in% as.numeric(k)), sum(base & ALL$late & ALL$race %in% as.numeric(k))))))
q0x <- n3$age >= 30 & n3$age <= 89
exc <- rbind(exc, data.frame(sample = "NHANES III", group = c("Mexican American", "Other"), n = c(sum(q0x & n3$DMARETHN %in% 3), sum(q0x & n3$DMARETHN %in% 4))))
wcsv(exc, "g6_excluded.csv")
# every analytic sample: n, Black n, deaths within 10 years where followed
an <- function(sample, d, ev = d$ev) data.frame(sample = sample, n = nrow(d), n_black = sum(d$bw == 1), deaths = if (is.null(ev)) NA else sum(ev), deaths_black = if (is.null(ev)) NA else sum(ev[d$bw == 1]))
xa <- ALL[S$exam_9910_mort, ]; x15 <- ALL[S$exam_1518, ]
xi <- x[complete.cases(x[, HB3]), ]; xi02 <- x[x$cycle %in% CY$cycle[1:2] & complete.cases(x[, HB]), ]
n3i <- n3[pop3 & complete.cases(n3[, c(MK, HB)]), ]
SMP <- rbind(an("1999-2010 primary population", xa), an("1999-2008, complete 10-year follow-up", xa[xa$cycle %in% CY$cycle[1:5], ]),
  an("1999-2010 with serum iron", xi), an("1999-2010 with serum iron, excluding anaemia and MCV below 80 fL", xi[!xi$anaemia & !(xi$mcv < 80), ]),
  an("1999-2002 with iron markers", xi02), an("1999-2002 with iron markers, excluding anaemia and MCV below 80 fL", xi02[!xi02$anaemia & !(xi02$mcv < 80), ]),
  an("1999-2002 with iron markers, excluding anaemia, iron deficiency and microcytosis without iron deficiency", xi02[!xi02$anaemia & !(xi02$irondef %in% TRUE) & !xi02$microNoID, ]),
  an("1999-2002 with cystatin C and iron markers", xc), an("2015-2018 with all nine markers", x15, NULL),
  an("NHANES III, Klemera-Doubal sample (10 markers and forced vital capacity)", d3, d3$ev10), an("NHANES III, Phenotypic Age sample", p3, p3$ev10),
  an("NHANES III, Phenotypic Age and iron markers", n3i, n3i$ev10), an("NHANES III, Phenotypic Age and iron markers, excluding anaemia and MCV below 80 fL", n3i[!n3i$anaemia & !(n3i$mcv < 80), ], n3i$ev10[!n3i$anaemia & !(n3i$mcv < 80)]),
  an("NHANES III, Phenotypic Age and iron markers, excluding anaemia, iron deficiency and microcytosis without iron deficiency", n3i[!n3i$anaemia & !(n3i$irondef %in% TRUE) & !n3i$microNoID, ], n3i$ev10[!n3i$anaemia & !(n3i$irondef %in% TRUE) & !n3i$microNoID]),
  an("NHANES III with cystatin C and iron markers", pc))
wcsv(SMP, "g6_samples.csv")


# ================================================================ helpers
gapf <- function(d, s, w) lm.wfit(cbind(1, bw = d$bw, age = d$age, female = d$female), s, w)$coefficients[["bw"]]
cox1 <- function(X, y, w, strata = NULL) { k <- w > 0
  f <- if (ncol(y) == 2) survival::coxph.fit(X[k, , drop = FALSE], y[k], strata = if (is.null(strata)) NULL else strata[k], offset = NULL, init = NULL, control = ctl, weights = w[k], method = "efron", rownames = NULL, resid = FALSE)
       else survival::agreg.fit(X[k, , drop = FALSE], y[k], strata = if (is.null(strata)) NULL else strata[k], offset = NULL, init = NULL, control = ctl, weights = w[k], method = "efron", rownames = NULL, resid = FALSE)
  b <- f$coefficients; names(b) <- colnames(X); b }
# weighted Breslow cumulative baseline hazard on time since examination, from members of one group with their own linear predictor
breslow <- function(lp, tt, ev, w, times) { o <- order(tt); ts <- tt[o]; es <- ev[o]; ws <- (w * exp(lp))[o]; wd <- w[o]
  cs <- rev(cumsum(rev(ws))); ut <- sort(unique(ts[es == 1])); first <- match(ut, ts)
  dd <- tapply(wd[es == 1], ts[es == 1], sum)[as.character(ut)]; inc <- dd / cs[first]; vapply(times, function(h) sum(inc[ut <= h]), 0) }
# the same with delayed entry (attained age as the time scale): returns a step function H(t)
breslow_lt <- function(lp, t0, t1, ev, w) { r <- w * exp(lp); ut <- sort(unique(t1[ev == 1]))
  o1 <- order(t1); s1 <- rev(cumsum(rev(r[o1]))); o0 <- order(t0); s0 <- rev(cumsum(rev(r[o0])))
  at1 <- s1[findInterval(ut, sort(t1), left.open = TRUE) + 1]; i0 <- findInterval(ut, sort(t0), left.open = TRUE) + 1; at0 <- ifelse(i0 > length(t0), 0, s0[pmin(i0, length(t0))])
  dd <- tapply(w[ev == 1], t1[ev == 1], sum)[as.character(ut)]; inc <- dd / (at1 - at0); H <- cumsum(inc)
  function(t) { j <- findInterval(t, ut); ifelse(j == 0, 0, H[pmax(j, 1)]) } }
TIMES <- c(24, 120)
# four specifications for one score s (NULL = age and sex only), standardised to the whole sample (and to Black adults):
#  C, common-coefficient model: baseline hazard by race, one coefficient each for age, sex and the score
#  S, slope-only model: as C plus score x Black, so only the score coefficient differs by race
#  R, separate models: a Cox model in each race (baseline and all coefficients differ by race)
spec_one <- function(d, w, s, tt, ev) { y <- Surv(tt, ev); X <- cbind(age = d$age, female = d$female); kb <- d$bw == 1; out <- c()
  # C
  Xc <- if (is.null(s)) X else cbind(X, s = s); bc <- cox1(Xc, y, w, d$bw); lp <- drop(Xc %*% bc); R <- list()
  for (g in c(1, 0)) { k <- d$bw == g & w > 0; H <- breslow(lp[k], tt[k], ev[k], w[k], 120); R[[as.character(g)]] <- 1 - exp(-H * exp(lp)) }
  out["rdC"] <- 1000 * weighted.mean(R[["1"]] - R[["0"]], w); out["rdCB"] <- 1000 * weighted.mean((R[["1"]] - R[["0"]])[kb], w[kb])
  if (is.null(s)) { out["rdS"] <- out[["rdC"]]; out["rdSB"] <- out[["rdCB"]] }
  if (!is.null(s)) {
    # S
    Xs <- cbind(Xc, sB = s * d$bw); bs <- cox1(Xs, y, w, d$bw); X1 <- Xs; X1[, "sB"] <- s; X0 <- Xs; X0[, "sB"] <- 0; lpa <- drop(Xs %*% bs); R <- list(); A <- list()
    for (g in c(1, 0)) { k <- d$bw == g & w > 0; H <- breslow(lpa[k], tt[k], ev[k], w[k], 120); lpg <- drop((if (g == 1) X1 else X0) %*% bs)
      sl <- bs[["s"]] + (if (g == 1) bs[["sB"]] else 0); R[[as.character(g)]] <- 1 - exp(-H * exp(lpg))
      kg <- d$bw == g; A[[as.character(g)]] <- 1000 * weighted.mean((1 - exp(-H * exp(lpg + sl))) - (1 - exp(-H * exp(lpg))), w * kg) }
    out["rdS"] <- 1000 * weighted.mean(R[["1"]] - R[["0"]], w); out["rdSB"] <- 1000 * weighted.mean((R[["1"]] - R[["0"]])[kb], w[kb])
    out["slopeS_B"] <- bs[["s"]] + bs[["sB"]]; out["slopeS_W"] <- bs[["s"]]; out["absS_B"] <- A[["1"]]; out["absS_W"] <- A[["0"]] }
  # R
  Xr <- if (is.null(s)) X else cbind(X, s = s); R <- list(); R2 <- list()
  for (g in c(1, 0)) { k <- d$bw == g & w > 0; b <- cox1(Xr[k, , drop = FALSE], y[k], w[k]); H <- breslow(drop(Xr[k, , drop = FALSE] %*% b), tt[k], ev[k], w[k], TIMES)
    lpg <- drop(Xr %*% b); R[[as.character(g)]] <- 1 - exp(-H[2] * exp(lpg)); R2[[as.character(g)]] <- 1 - exp(-H[1] * exp(lpg))
    if (!is.null(s)) { kg <- d$bw == g; out[paste0("slopeR_", ifelse(g == 1, "B", "W"))] <- b[["s"]]
      out[paste0("absR_", ifelse(g == 1, "B", "W"))] <- 1000 * weighted.mean((1 - exp(-H[2] * exp(lpg + b[["s"]]))) - R[[as.character(g)]], w * kg) } }
  out["rdR"] <- 1000 * weighted.mean(R[["1"]] - R[["0"]], w); out["rdRB"] <- 1000 * weighted.mean((R[["1"]] - R[["0"]])[kb], w[kb]); out["rd2R"] <- 1000 * weighted.mean(R2[["1"]] - R2[["0"]], w)
  out }
# attained age as the time scale, baseline hazard by race and sex: common score coefficient (CA) and race-specific score coefficient (SA)
aa_one <- function(d, w, s, tt, ev) { t0 <- d$age + 0.5; t1 <- t0 + tt / 12; y <- Surv(t0, t1, ev); st <- 2 * d$bw + d$female; out <- c()
  for (sp in c("CA", "SA")) { if (is.null(s) && sp == "SA") next
    X <- if (is.null(s)) NULL else if (sp == "CA") cbind(s = s) else cbind(s = s, sB = s * d$bw)
    b <- if (is.null(X)) NULL else cox1(X, y, w, st); lp <- if (is.null(X)) rep(0, nrow(d)) else drop(X %*% b); R <- list()
    for (g in c(1, 0)) { r <- numeric(nrow(d))
      lpg <- if (is.null(X)) rep(0, nrow(d)) else if (sp == "CA") lp else drop(cbind(s, s * g) %*% b)
      for (sx in 0:1) { k <- d$bw == g & d$female == sx & w > 0; Hf <- breslow_lt(lp[k], t0[k], t1[k], ev[k], w[k]); m <- d$female == sx
        r[m] <- 1 - exp(-(Hf(t0[m] + 10) - Hf(t0[m])) * exp(lpg[m])) }
      R[[as.character(g)]] <- r }
    out[paste0("rd", sp)] <- 1000 * weighted.mean(R[["1"]] - R[["0"]], w)
    if (sp == "SA") { out["slopeSA_B"] <- b[["s"]] + b[["sB"]]; out["slopeSA_W"] <- b[["s"]] } }
  if (is.null(s)) out["rdSA"] <- out[["rdCA"]]
  out }
mort_block <- function(d, w, SC, tt = d$tt, ev = d$ev, aa = character(0)) { out <- c()
  for (m in c("m0", colnames(SC))) { s <- if (m == "m0") NULL else SC[, m]
    a <- spec_one(d, w, s, tt, ev); names(a) <- paste0(m, ".", names(a)); out <- c(out, a)
    if (m == "m0" || m %in% aa) { z <- aa_one(d, w, s, tt, ev); names(z) <- paste0(m, ".", names(z)); out <- c(out, z) } }
  out }
pa_groups <- function(d) { T <- TPm(d); g <- function(v) rowSums(T[, paste0("t_", v), drop = FALSE])
  H <- c("rdw","mcv","wbc","lymph"); C <- "creat"; M <- c("albumin","glucose","lncrp","alp")
  cbind(clock = rowSums(T), rdw = g("rdw"), haem = g(H), creat = g(C), metab = g(M), haem_creat = g(c(H, C)), haem_metab = g(c(H, M)), creat_metab = g(c(C, M))) }
GRP <- list(haem = c("rdw","mcv","wbc","lymph"), kidney = "creat", metab = c("albumin","glucose","lncrp","alp"))
# Shapley split of the clock's reduction (age-and-sex risk difference minus the risk difference with the score) among the three groups;
# the three shares sum to the whole clock's reduction
shapley <- function(R, sp) { v <- function(m) if (m == "none") 0 else R[, paste0("m0.", sp)] - R[, paste0(m, ".", sp)]
  full <- v("clock"); list(
    haem = v("haem") / 3 + (v("haem_creat") - v("creat")) / 6 + (v("haem_metab") - v("metab")) / 6 + (full - v("creat_metab")) / 3,
    creat = v("creat") / 3 + (v("haem_creat") - v("haem")) / 6 + (v("creat_metab") - v("metab")) / 6 + (full - v("haem_metab")) / 3,
    metab = v("metab") / 3 + (v("haem_metab") - v("haem")) / 6 + (v("creat_metab") - v("creat")) / 6 + (full - v("haem_creat")) / 3, clock = full) }
dec_one <- function(d, w) { T <- TPm(d); G <- vapply(colnames(T), function(v) gapf(d, T[, v], w), 0); names(G) <- sub("^t_", "", names(G)); net <- sum(G); A <- sum(abs(G))
  out <- c(net = net, abs_sum = A, G, setNames(100 * G / net, paste0("net%.", names(G))), setNames(100 * abs(G) / A, paste0("abs%.", names(G))))
  for (k in names(GRP)) { v <- sum(G[GRP[[k]]]); out[paste0("grp.", k)] <- v; out[paste0("grpnet%.", k)] <- 100 * v / net; out[paste0("grpabs%.", k)] <- 100 * sum(abs(G[GRP[[k]]])) / A
    out[paste0("without.", k)] <- net - v }
  out }
summarise_dec <- function(R, sample, n, nb) { z <- do.call(rbind, lapply(colnames(R), function(v) ci(R[, v], sample = sample, quantity = v))); z$n <- n; z$n_black <- nb; z }
ST6 <- c(rdC = "risk difference, common-coefficient model", rdCB = "risk difference, common-coefficient model, Black standard", rdS = "risk difference, slope-only model", rdSB = "risk difference, slope-only model, Black standard",
         rdR = "risk difference, separate models", rdRB = "risk difference, separate models, Black standard", rd2R = "risk difference by 2 years, separate models",
         rdCA = "risk difference, common-coefficient model, attained age", rdSA = "risk difference, slope-only model, attained age")
summarise_mort <- function(R, sample, models, n, nb, deaths, db, pairs = list()) { L <- list(); add <- function(z) L[[length(L) + 1]] <<- z
  for (m in c("m0", models)) for (k in names(ST6)) { cn <- paste0(m, ".", k); if (!cn %in% colnames(R)) next
    add(ci(R[, cn], sample = sample, model = m, stat = ST6[[k]]))
    if (m != "m0" && paste0("m0.", k) %in% colnames(R) && k != "rd2R") add(ci(R[, paste0("m0.", k)] - R[, cn], sample = sample, model = m, stat = paste("reduction,", sub("risk difference, ", "", ST6[[k]])))) }
  for (m in models) { for (k in c("slopeS", "slopeR", "slopeSA", "absS", "absR")) if (paste0(m, ".", k, "_B") %in% colnames(R)) {
      add(ci(R[, paste0(m, ".", k, "_B")], sample = sample, model = m, stat = paste(k, "Black"))); add(ci(R[, paste0(m, ".", k, "_W")], sample = sample, model = m, stat = paste(k, "White")))
      add(ci(R[, paste0(m, ".", k, "_B")] - R[, paste0(m, ".", k, "_W")], sample = sample, model = m, stat = paste(k, "Black minus White"))) }
    add(ci(R[, paste0(m, ".rdS")] - R[, paste0(m, ".rdC")], sample = sample, model = m, stat = "slope-only minus common-coefficient risk difference"))
    add(ci(R[, paste0(m, ".rdR")] - R[, paste0(m, ".rdC")], sample = sample, model = m, stat = "separate-models minus common-coefficient risk difference"))
    add(ci(R[, paste0(m, ".rdSB")] - R[, paste0(m, ".rdCB")], sample = sample, model = m, stat = "slope-only minus common-coefficient risk difference, Black standard"))
    if (paste0(m, ".rdSA") %in% colnames(R)) add(ci(R[, paste0(m, ".rdSA")] - R[, paste0(m, ".rdCA")], sample = sample, model = m, stat = "slope-only minus common-coefficient risk difference, attained age")) }
  for (p in pairs) for (k in c("rdS", "rdR", "rdC")) add(ci(R[, paste0(p[1], ".", k)] - R[, paste0(p[2], ".", k)], sample = sample, model = paste(p[1], "minus", p[2]), stat = paste("paired difference,", sub("risk difference, ", "", ST6[[k]]))))
  z <- do.call(rbind, L); z$n <- n; z$n_black <- nb; z$deaths <- deaths; z$deaths_black <- db; z }
shapley_rows <- function(R, sample) do.call(rbind, lapply(c(rdS = "slope-only model", rdR = "separate models", rdC = "common-coefficient model"), function(sp) {
  k <- names(which(c(rdS = "slope-only model", rdR = "separate models", rdC = "common-coefficient model") == sp)); S <- shapley(R, k)
  do.call(rbind, lapply(names(S), function(g) ci(S[[g]], sample = sample, model = g, stat = paste("Shapley share of the clock's reduction,", sp)))) }))
PAM <- colnames(pa_groups(x[1:5, ]))
PAIRS <- list(c("rdw", "clock"), c("haem", "clock"), c("creat", "clock"), c("metab", "clock"), c("haem", "rdw"))

# ================================================================ 2 and 4. Decomposition (examination weights and inverse-probability weights)
ex <- ALL[e1, ]; ex$R <- as.numeric(full9[e1] & mortok[e1])
ex$educf <- factor(ifelse(is.na(ex$educ), 9, ex$educ)); ex$pirc <- cut(ifelse(is.na(ex$pir), -1, ex$pir), c(-2, -0.5, 1, 2, 4, 6), labels = c("missing", "<1", "1-2", "2-4", "4+"))
ex$smkf <- factor(ifelse(is.na(ex$smk), "missing", ex$smk)); ex$cyc <- factor(ex$cycle)
PX <- model.matrix(~ bw * splines::ns(age, 4) + female + cyc + educf + pirc + smkf, ex)
kx <- match(paste(ex$strata, ex$psu, sep = ":"), bt$keys); stopifnot(!anyNA(kx))
dI <- ex[ex$R == 1, ]; dI$tt[dI$tt <= 0] <- 0.5
stopifnot(identical(sort(dI$SEQN), sort(x$SEQN)))
ipw_w <- function(i) { w0 <- if (i == 0) ex$wexam else ex$wexam * bt$Mp[kx, i]
  p <- glm.fit(PX, ex$R, weights = w0 / mean(w0), family = quasibinomial())$fitted.values; list(w = (w0 / p)[ex$R == 1], p = p) }
w_i0 <- ipw_w(0); cat("IPW check: weights differ from examination weights by a median factor of", median(w_i0$w / dI$wexam), "range", range(w_i0$w / dI$wexam), "\n")
RD1 <- runB(function(i) dec_one(x, wrep(x, x$wexam, i, bt)), "decomposition 1999-2010")
RDI <- runB(function(i) { z <- ipw_w(i); c(dec_one(dI, z$w), pmin = min(z$p), pmax = max(z$p)) }, "decomposition 1999-2010 IPW")
bt2 <- psu_boot(x15$strata, x15$psu, B, 171226); stopifnot(!anyNA(bt2$Mp))   # fixed seed for the 2015-2018 replicates
RD2 <- runB(function(i) dec_one(x15, wrep(x15, x15$wexam, i, bt2)), "decomposition 2015-2018")
RD3 <- runB(function(i) dec_one(p3, wrep(p3, p3$wexam, i, bt3)), "decomposition NHANES III")
DEC <- rbind(summarise_dec(RD1, "1999-2010", nrow(x), sum(x$bw)), summarise_dec(RDI, "1999-2010, inverse-probability weighted", nrow(dI), sum(dI$bw)),
  summarise_dec(RD2, "2015-2018", nrow(x15), sum(x15$bw)), summarise_dec(RD3, "NHANES III, Phenotypic Age sample", nrow(p3), sum(p3$bw)))
DEC$replicates <- B; wcsv(DEC, "g6_decomposition.csv"); cat("decomposition done", format(Sys.time() - t_start), "\n")


# ================================================================ 3 and 4. Mortality
MO <- list(); SH <- list()
RP <- runB(function(i) mort_block(x, wrep(x, x$wexam, i, bt), pa_groups(x), aa = "clock"), "mortality 1999-2010")
MO[[1]] <- summarise_mort(RP, "1999-2010", PAM, nrow(x), sum(x$bw), sum(x$ev), sum(x$ev[x$bw == 1]), PAIRS); SH[[1]] <- shapley_rows(RP, "1999-2010")
x8 <- x[x$cycle %in% CY$cycle[1:5], ]
R8 <- runB(function(i) mort_block(x8, wrep(x8, x8$wexam, i, bt), pa_groups(x8)), "mortality 1999-2008")
MO[[2]] <- summarise_mort(R8, "1999-2008, complete 10-year follow-up", PAM, nrow(x8), sum(x8$bw), sum(x8$ev), sum(x8$ev[x8$bw == 1]), PAIRS)
RI <- runB(function(i) { z <- ipw_w(i); mort_block(dI, z$w, pa_groups(dI)) }, "mortality 1999-2010 IPW")
MO[[3]] <- summarise_mort(RI, "1999-2010, inverse-probability weighted", PAM, nrow(dI), sum(dI$bw), sum(dI$ev), sum(dI$ev[dI$bw == 1]), PAIRS)
cat("primary mortality done", format(Sys.time() - t_start), "\n")
d3$fvcL <- d3$fvc / 1000; stopifnot(!anyNA(d3$fvcL))
kd_groups <- function(d) { T <- kterms(d, K); o8 <- setdiff(colnames(T), c("t_fev1", "t_sbp"))
  cbind(kdm10 = rowSums(T), nocmv = rowSums(T) - T[, "t_cmvpos"], fev1 = T[, "t_fev1"], sbp = T[, "t_sbp"], cmv = T[, "t_cmvpos"], other8 = rowSums(T[, o8]), fvc = d$fvcL) }
KDM_M <- c("kdm10", "nocmv", "fev1", "sbp", "cmv", "other8", "fvc")
R3 <- runB(function(i) mort_block(d3, wrep(d3, d3$wexam, i, bt3), kd_groups(d3), d3$tt10, d3$ev10, aa = "kdm10"), "mortality NHANES III Klemera-Doubal")
MO[[4]] <- summarise_mort(R3, "NHANES III, Klemera-Doubal sample", KDM_M, nrow(d3), sum(d3$bw), sum(d3$ev10), sum(d3$ev10[d3$bw == 1]), list(c("fev1", "kdm10"), c("fvc", "kdm10"), c("other8", "fev1")))
R3p <- runB(function(i) mort_block(p3, wrep(p3, p3$wexam, i, bt3), pa_groups(p3), p3$tt10, p3$ev10), "mortality NHANES III Phenotypic Age")
MO[[5]] <- summarise_mort(R3p, "NHANES III, Phenotypic Age sample", PAM, nrow(p3), sum(p3$bw), sum(p3$ev10), sum(p3$ev10[p3$bw == 1]), PAIRS); SH[[2]] <- shapley_rows(R3p, "NHANES III, Phenotypic Age sample")
MOR <- do.call(rbind, MO); MOR$replicates <- B; wcsv(MOR, "g6_mortality.csv")
SHR <- do.call(rbind, SH); SHR$replicates <- B; wcsv(SHR, "g6_shapley.csv"); cat("mortality done", format(Sys.time() - t_start), "\n")

# Levine-Crimmins specification in the rebuild: proportional hazards with race as a covariate (one baseline hazard), age, sex and the clock,
# 216 months, accidental deaths censored; and the race x clock interaction in the same model
lc_one <- function(d, w, SC) { y <- Surv(d$tt, d$ev); out <- c()
  for (m in c("m0", colnames(SC))) { X <- cbind(bw = d$bw, female = d$female, age = d$age); if (m != "m0") X <- cbind(X, s = SC[, m]); out[m] <- suppressWarnings(cfit(X, y, w))[["bw"]] }
  X <- cbind(bw = d$bw, female = d$female, age = d$age, s = SC[, "kdm10"], sB = SC[, "kdm10"] * d$bw); out["kdm10_interaction"] <- suppressWarnings(cfit(X, y, w))[["sB"]]
  out }
RL <- runB(function(i) lc_one(d3, wrep(d3, d3$wexam, i, bt3), kd_groups(d3)), "NHANES III Levine-Crimmins specification")
HL <- rbind(do.call(rbind, lapply(setdiff(colnames(RL), "kdm10_interaction"), function(m) ci(exp(RL[, m]), model = m, stat = "hazard ratio, Levine-Crimmins specification"))),
  ci(RL[, "kdm10_interaction"], model = "kdm10", stat = "race x clock interaction, log hazard per clock year, Levine-Crimmins specification"))
HL$n <- nrow(d3); HL$deaths <- sum(d3$ev); HL$replicates <- B; wcsv(HL, "g6_levine_hr.csv")

# proportional-hazards diagnostics (weighted Schoenfeld tests, Kaplan-Meier transform, whole-sample weights, no bootstrap) for the
# separate models (each race fitted alone), the slope-only model and the attained-age slope-only model
zph <- function(f) { z <- survival::cox.zph(f, transform = "km")$table; data.frame(term = rownames(z), chisq = z[, "chisq"], df = z[, "df"], p = z[, "p"], row.names = NULL) }
ph_rows <- function(d, w, SC, tt, ev, sample, aa = character(0)) { L <- list(); dd0 <- data.frame(tt = tt, ev = ev, age = d$age, female = d$female, bw = d$bw, w = w / mean(w), t0 = d$age + 0.5)
  dd0$t1 <- dd0$t0 + tt / 12; dd0$st <- 2 * d$bw + d$female
  for (m in c("m0", colnames(SC))) { dd <- dd0; if (m != "m0") { dd$s <- SC[, m]; dd$sB <- dd$s * dd$bw }
    for (g in c(1, 0)) { k <- dd$bw == g
      f <- survival::coxph(as.formula(paste("Surv(tt, ev) ~ age + female", if (m != "m0") "+ s" else "")), data = dd[k, ], weights = w, robust = TRUE)
      L[[length(L) + 1]] <- cbind(sample = sample, model = m, specification = paste("separate model,", ifelse(g == 1, "Black", "White")), zph(f)) }
    if (m != "m0") { f <- survival::coxph(Surv(tt, ev) ~ age + female + s + sB + strata(bw), data = dd, weights = w, robust = TRUE)
      L[[length(L) + 1]] <- cbind(sample = sample, model = m, specification = "slope-only model", zph(f))
      if (m %in% aa) { dd$id <- seq_len(nrow(dd)); f <- survival::coxph(Surv(t0, t1, ev) ~ s + sB + strata(st), data = dd, weights = w, cluster = id)
        L[[length(L) + 1]] <- cbind(sample = sample, model = m, specification = "slope-only model, attained age", zph(f)) } } }
  do.call(rbind, L) }
PH <- rbind(ph_rows(x, x$wexam, pa_groups(x)[, c("clock", "rdw", "haem", "creat", "metab")], x$tt, x$ev, "1999-2010", "clock"),
  ph_rows(d3, d3$wexam, kd_groups(d3)[, c("kdm10", "fev1", "fvc")], d3$tt10, d3$ev10, "NHANES III, Klemera-Doubal sample", "kdm10"),
  ph_rows(p3, p3$wexam, pa_groups(p3)[, c("clock", "rdw", "haem", "creat", "metab")], p3$tt10, p3$ev10, "NHANES III, Phenotypic Age sample"))
wcsv(PH, "g6_ph.csv")

# crude weighted Kaplan-Meier 10-year risk by race and follow-up
km10 <- function(tt, ev, w) { o <- order(tt); ts <- tt[o]; es <- ev[o]; ws <- w[o]; cs <- rev(cumsum(rev(ws))); ut <- sort(unique(ts[es == 1 & ts <= 120])); first <- match(ut, ts)
  dd <- tapply(ws[es == 1 & ts <= 120], ts[es == 1 & ts <= 120], sum)[as.character(ut)]; 1 - prod(1 - dd / cs[first]) }
crude_one <- function(d, w, tt, ev) { kb <- d$bw == 1; c(B = 1000 * km10(tt[kb], ev[kb], w[kb]), W = 1000 * km10(tt[!kb], ev[!kb], w[!kb]), D = 1000 * (km10(tt[kb], ev[kb], w[kb]) - km10(tt[!kb], ev[!kb], w[!kb]))) }
RC1 <- runB(function(i) crude_one(x, wrep(x, x$wexam, i, bt), x$tt, x$ev), "crude 1999-2010")
RC3 <- runB(function(i) crude_one(d3, wrep(d3, d3$wexam, i, bt3), d3$tt10, d3$ev10), "crude NHANES III")
fu <- function(tt, ev) c(person_years = sum(tt) / 12, median_followup_survivors_months = median(tt[ev == 0]), q1 = unname(quantile(tt[ev == 0], .25)))
CR <- rbind(ci(RC1[, "B"], sample = "1999-2010", stat = "crude 10-year risk per 1,000, Black"), ci(RC1[, "W"], sample = "1999-2010", stat = "crude 10-year risk per 1,000, White"),
  ci(RC1[, "D"], sample = "1999-2010", stat = "crude 10-year risk difference per 1,000"),
  ci(RC3[, "B"], sample = "NHANES III, Klemera-Doubal sample", stat = "crude 10-year risk per 1,000, Black"), ci(RC3[, "W"], sample = "NHANES III, Klemera-Doubal sample", stat = "crude 10-year risk per 1,000, White"),
  ci(RC3[, "D"], sample = "NHANES III, Klemera-Doubal sample", stat = "crude 10-year risk difference per 1,000"))
F1 <- fu(x$tt, x$ev); F3 <- fu(d3$tt10, d3$ev10)
CR <- rbind(CR, data.frame(sample = rep(c("1999-2010", "NHANES III, Klemera-Doubal sample"), each = 3), stat = rep(names(F1), 2), est = c(F1, F3), lo = NA, hi = NA))
wcsv(CR, "g6_crude.csv")

# ================================================================ 5. Creatinine term with cystatin-equivalent creatinine, paired
cys_one <- function(d, w) { T0 <- TPm(d); T1 <- TPs(d, cr = d$creat_cys); a <- gapf(d, T0[, "t_creat"], w); b <- gapf(d, T1[, "t_creat"], w)
  e0 <- gapf(d, d$egfrcr, w); e1 <- gapf(d, d$egfrcys, w); c(measured = a, cystatin = b, change = b - a, egfr_cr = e0, egfr_cys = e1, egfr_diff = e1 - e0) }
RCa <- runB(function(i) cys_one(xc, wrep(xc, xc$wcys, i, bt)), "cystatin 1999-2002")
RCb <- runB(function(i) cys_one(pc, wrep(pc, pc$wcys, i, bt3)), "cystatin NHANES III")
CYS <- rbind(do.call(rbind, lapply(colnames(RCa), function(v) ci(RCa[, v], sample = "1999-2002", quantity = v))), do.call(rbind, lapply(colnames(RCb), function(v) ci(RCb[, v], sample = "NHANES III", quantity = v))))
CYS$n <- rep(c(nrow(xc), nrow(pc)), each = ncol(RCa)); CYS$replicates <- B; wcsv(CYS, "g6_cystatin.csv"); cat("cystatin done", format(Sys.time() - t_start), "\n")

# ================================================================ 7. Klemera-Doubal training in NHANES III (8 markers), reproduction of kdm_parameters.csv
tr8 <- n3[n3$age >= 30 & n3$age <= 75, ]; tr8$albumin <- tr8$albumin; KM8 <- c("albumin","alp","bun","creat","lncrp","a1c","sbp","tchol")
tr8 <- tr8[complete.cases(tr8[, c(KM8, "age")]), ]; K8 <- kdm_train(tr8, KM8)
kp <- read.csv(file.path(SCR, "kdm_parameters.csv"))
kpm <- kp[match(KM8, kp$marker), ]
chk <- data.frame(marker = KM8, intercept_reproduced = K8$fit[, "q"], intercept_file = kpm$intercept, slope_reproduced = K8$fit[, "k"], slope_file = kpm$age_slope,
  rmse_reproduced = K8$fit[, "s"], rmse_file = kpm$rmse, weight_reproduced = K8$w, weight_file = kpm$weight_per_unit, sBA2 = K8$sBA2, n_train = nrow(tr8))
chk$max_abs_diff <- max(abs(c(chk$intercept_reproduced - chk$intercept_file, chk$slope_reproduced - chk$slope_file, chk$rmse_reproduced - chk$rmse_file, chk$weight_reproduced - chk$weight_file))); wcsv(chk, "g6_kdm8_check.csv")
wcsv(data.frame(block = names(FAILED), failed_replicates = FAILED, replicates = B), "g6_failed_replicates.csv")
writeLines(capture.output(sessionInfo()), file.path(OUT, "g6_sessioninfo.txt"))
cat("All done", format(Sys.time() - t_start), "\n")
```
