## Supplementary material for "How much of the Black–White mortality gap Phenotypic Age accounts for in race-specific linear Cox models depends on fewer than 100 adults with extreme scores": Analysis Code: shared_marker_shape.R

```
# shared_marker_shape.R | Supplementary code | 18 December 2026
# Shape of the association between the Phenotypic Age marker score and 10-year mortality, and its consequence for the
# standardised Black-White risk difference. Sources shared_marker_data.R. Same survey bootstrap (Rao-Wu, PSUs within strata,
# seeds as in shared_marker_g6.R, so replicates are paired with that program's), SM_B_SHAPE replicates (default 2000).
# Score s: the sum of the nine Phenotypic Age marker terms (years) without the age term; age and sex enter every model.
# Flexible form (SM_SPEC, shared_marker_spec.R): primary S4, a second-degree fractional polynomial of score/100 with powers
# chosen in the analysed sample by the common-curve partial likelihood (and within the training cycles for prediction),
# fixed across replicates and, for the marker score, across its subsamples (eGFR, 1999-2008). S0, the restricted cubic spline with knots at the 1st, 25th, 50th, 75th, 95th and 99th
# percentiles, and the other specifications are compared in shared_marker_tail_clocks.R.
# Five Cox models, each with a baseline hazard for each race: age and sex only (m0); common linear (CL); race-specific
# linear (SL: CL plus s x Black); common flexible (CF); race-specific flexible (SF: CF plus every flexible term x Black).
# Estimand: standardised 10-year Black-White risk difference per 1,000, averaged over the whole sample, Black adults and
# White adults. Outputs in SM_OUT:
#   shape_primary.csv       1999-2010: risk differences, shares removed, paired contrasts, slopes, Wald tests
#   shape_curves.csv        fitted log relative hazard by race over the score range (race-specific flexible model), with intervals
#   shape_score_dist.csv    score percentiles by race (for Fig. 1b)
#   shape_egfr15.csv        the same excluding adults with creatinine-based eGFR below 15, and the counts excluded
#   shape_series.csv        influence series: the five models with the highest 0.1%, 0.5%, 1% and 2.5% of scores removed (paired)
#   shape_link_prediction.csv  1999-2008: held-out log loss of logit, complementary log-log and Cox models
#   shape_score_variants.csv   the score without its red cell distribution width or creatinine terms, and with recalibrated creatinine
#   shape_ph_flexible.csv   Schoenfeld tests in the race-specific flexible model
#   shape_marker_drop.csv   each of the nine marker terms dropped from the score in turn (point estimates)
#   shape_kdm.csv           NHANES III rebuilt Klemera-Doubal age (marker sum), the same five models
#   shape_logistic.csv      1999-2008 (complete 10-year follow-up): direct 10-year survey-weighted logistic models
#   shape_prediction.csv    1999-2008: leave-one-cycle-out prediction (log loss, Brier) with PSU-bootstrap intervals
#   shape_cox0108.csv       1999-2008: the five Cox models in the logistic models' adults, and the paired Cox minus logistic contrast
#   shape_ageinclusive.csv  1999-2010: the five models with the age-inclusive Phenotypic Age as the score
#   shape_upper_tail_share.csv  weighted percentage of each race above the upper outer knot
#   shape_failed_replicates.csv, shape_sessioninfo.txt
SCR <- Sys.getenv("SM_SCRIPTS", ".")
source(file.path(SCR, "shared_marker_data.R")); source(file.path(SCR, "shared_marker_spec.R"))
SPEC <- Sys.getenv("SM_SPEC", "S4")   # flexible specification (shared_marker_spec.R); S4 primary, chosen on held-out log loss
B <- as.integer(Sys.getenv("SM_B_SHAPE", "2000")); t_start <- Sys.time()
qlo <- function(v) unname(quantile(v, .025, na.rm = TRUE)); qhi <- function(v) unname(quantile(v, .975, na.rm = TRUE))
ci <- function(v, ...) data.frame(..., est = v[1], lo = qlo(v[-1]), hi = qhi(v[-1]), row.names = NULL)
FAILED <- c()
runB <- function(f, label) {
  L <- mclapply(0:B, function(i) tryCatch(f(i), error = function(e) NULL), mc.cores = CORES, mc.preschedule = TRUE)
  ok <- vapply(L, function(v) is.numeric(v), logical(1)); stopifnot(ok[1]); nm <- names(L[[1]])
  R <- t(vapply(seq_along(L), function(j) if (ok[j]) unname(L[[j]][nm]) else rep(NA_real_, length(nm)), numeric(length(nm)))); colnames(R) <- nm
  FAILED[label] <<- sum(!ok); cat("replicates failed:", label, sum(!ok), "of", B, format(Sys.time() - t_start), "\n"); R }
haem <- function(d) { d$anaemia <- (d$sex == 1 & d$hgb < 13) | (d$sex == 2 & d$hgb < 12)
  d$irondef <- ifelse(is.na(d$ferr) | is.na(d$tsat), NA, d$ferr < 15 | d$tsat < 16)
  d$microNoID <- d$mcv < 80 & d$irondef %in% FALSE; d$lnsfe <- log(d$sfe); d$lnferr <- log(d$ferr); d }
# ---------------------------------------------------------------- 1999-2010 primary population and NHANES III (as in shared_marker_g6.R)
x <- ALL[S$exam_9910_mort, ]; x$tt[x$tt <= 0] <- 0.5
cat("primary population", nrow(x), "\n")
bt <- psu_boot(x$strata, x$psu, B, 20261217); stopifnot(!anyNA(bt$Mp))
wrep <- function(d, w, i, bt) if (i == 0) w else w * bt$Mp[match(paste(d$strata, d$psu, sep = ":"), bt$keys), i]
sas_pos <- function(f) { L <- gsub("\r", "", readLines(file.path(DD, f), warn = FALSE)); L <- L[(grep("^\\s*INPUT", L)[1] + 1):length(L)]
  m <- regmatches(L, regexec("^\\s+([A-Z0-9_]+)\\s+([0-9]+)(-([0-9]+))?\\s*$", L)); m <- m[lengths(m) > 0]
  d <- do.call(rbind, lapply(m, function(z) data.frame(v = z[2], a = as.integer(z[3]), b = ifelse(z[5] == "", as.integer(z[3]), as.integer(z[5])))))
  d[!duplicated(d$v), ] }
rdat <- function(f, sasf, vars) { P <- sas_pos(sasf); P <- P[match(vars, P$v), ]; stopifnot(!anyNA(P$a))
  L <- readLines(file.path(DD, f)); x <- as.data.frame(lapply(seq_len(nrow(P)), function(i) suppressWarnings(as.numeric(substr(L, P$a[i], P$b[i])))))
  names(x) <- vars; x }
lab3 <- rdat("lab.dat", "lab.sas", c("SEQN","HSAGEIR","HSSEX","DMARETHN","SDPPSU6","SDPSTRA6","WTPFEX6","AMP","CEP","SGP","CRP","LMPPCNT","MVPSI","RWP","APPSI","WCP","GHP","BUP","TCP","FRP","FEP","PXP","HGP"))
ex3 <- rdat("exam.dat", "exam.sas", c("SEQN","PEPMNK1R","SPPFEV1","SPPFVC","BMPHT"))
Lm <- readLines(file.path(DD, "NHANES_III_MORT_2019_PUBLIC.dat")); n3m <- function(a, b) suppressWarnings(as.numeric(substr(Lm, a, b)))
m3 <- data.frame(SEQN = n3m(1, 5), eligstat = n3m(15, 15), mortstat = n3m(16, 16), ucod = n3m(17, 19), permth_exm = n3m(46, 48))
cmv <- as.data.frame(haven::read_xpt(file.path(DD, "cmv.xpt"))); cy3 <- as.data.frame(haven::read_xpt(file.path(DD, "sscystat.xpt")))
n3 <- Reduce(function(a, b) merge(a, b, by = "SEQN", all.x = TRUE), list(lab3, ex3, m3, data.frame(SEQN = cmv$SEQN, cmvpos = ifelse(cmv$CVP_IGG == 1, 1, ifelse(cmv$CVP_IGG == 2, 0, NA))),
  data.frame(SEQN = cy3$SEQN, cys_raw = cy3$SSCYSTAT, wcys = cy3$WTCYPEX6)))
nh <- function(v, cut) ifelse(v >= cut, NA, v)
n3 <- within(n3, { age <- HSAGEIR; sex <- HSSEX; bw <- ifelse(DMARETHN == 2, 1, ifelse(DMARETHN == 1, 0, NA)); female <- as.integer(sex == 2)
  psu <- SDPPSU6; strata <- SDPSTRA6 + 1000; wexam <- WTPFEX6
  albumin <- 10 * nh(AMP, 88); creat <- 88.4 * nh(CEP, 88); glucose <- nh(SGP, 888) / 18.016; crp <- nh(CRP, 88); lncrp <- log(crp)
  lymph <- nh(LMPPCNT, 888); mcv <- nh(MVPSI, 888); rdw <- nh(RWP, 888); alp <- nh(APPSI, 8888); wbc <- nh(WCP, 888)
  a1c <- nh(GHP, 88); bun <- nh(BUP, 888); tchol <- nh(TCP, 888); sbp <- nh(PEPMNK1R, 888); fev1 <- nh(SPPFEV1, 8888); fvc <- nh(SPPFVC, 88888); height <- nh(BMPHT, 8888)
  hgb <- nh(HGP, 888); sfe <- nh(FEP, 888); tsat <- nh(PXP, 888); ferr <- nh(FRP, 8888); src <- "NHANES III" })
n3 <- haem(n3)
pop3 <- n3$bw %in% 0:1 & n3$age >= 30 & n3$age <= 89 & n3$eligstat %in% 1 & n3$wexam > 0
n3$tt <- pmax(pmin(n3$permth_exm, 216), 0.5); n3$ev <- as.integer(n3$mortstat %in% 1 & n3$permth_exm <= 216 & !(n3$ucod %in% 4))   # Levine-Crimmins specification
n3$tt10 <- pmax(pmin(n3$permth_exm, 120), 0.5); n3$ev10 <- as.integer(n3$mortstat %in% 1 & n3$permth_exm <= 120)                # this paper's specification
# two NHANES III pseudo-strata hold one pseudo-PSU among these adults: each is collapsed with the adjacent stratum (PSU labels kept distinct)
np <- tapply(n3$psu[pop3], n3$strata[pop3], function(v) length(unique(v))); one_psu <- as.numeric(names(np)[np == 1])
n3$psu <- n3$strata * 10 + n3$psu
for (s1 in one_psu) { nb <- setdiff(as.numeric(names(np)), one_psu); n3$strata[n3$strata == s1] <- nb[which.min(abs(nb - s1))] }
cat("NHANES III strata collapsed:", length(one_psu), "\n")
bt3 <- psu_boot(n3$strata[pop3], n3$psu[pop3], B, 19881994); stopifnot(!anyNA(bt3$Mp))
K10 <- c("lncrp","creat","a1c","sbp","albumin","tchol","cmvpos","alp","fev1","bun")
kdm_train <- function(tr, mk) { fk <- t(sapply(mk, function(v) { f <- lm(tr[[v]] ~ tr$age); c(q = coef(f)[[1]], k = coef(f)[[2]], s = sigma(f), r = cor(tr[[v]], tr$age)) }))
  wK <- fk[, "k"] / fk[, "s"]^2; den0 <- sum((fk[, "k"] / fk[, "s"])^2)
  BAE <- as.vector(sweep(as.matrix(tr[, mk]), 2, fk[, "q"]) %*% wK) / den0
  rchar <- sum(fk[, "r"]^2 / sqrt(1 - fk[, "r"]^2)) / sum(abs(fk[, "r"]) / sqrt(1 - fk[, "r"]^2))
  sBA2 <- var(BAE - tr$age) - ((1 - rchar^2) / rchar^2) * ((max(tr$age) - min(tr$age))^2 / (12 * length(mk))); den <- den0 + 1 / sBA2
  list(mk = mk, fit = fk, w = wK / den, a = 1 / (sBA2 * den), c0 = -sum(fk[, "q"] * wK) / den, sBA2 = sBA2) }
kterms <- function(d, K) { M <- sweep(as.matrix(d[, K$mk]), 2, K$w, "*"); colnames(M) <- paste0("t_", K$mk); M }
d3 <- n3[pop3 & complete.cases(n3[, K10]), ]; K <- kdm_train(d3, K10); K9 <- kdm_train(d3, setdiff(K10, "cmvpos"))
gapf <- function(d, s, w) lm.wfit(cbind(1, bw = d$bw, age = d$age, female = d$female), s, w)$coefficients[["bw"]]
cox1 <- function(X, y, w, strata = NULL) { k <- w > 0
  f <- if (ncol(y) == 2) survival::coxph.fit(X[k, , drop = FALSE], y[k], strata = if (is.null(strata)) NULL else strata[k], offset = NULL, init = NULL, control = ctl, weights = w[k], method = "efron", rownames = NULL, resid = FALSE)
       else survival::agreg.fit(X[k, , drop = FALSE], y[k], strata = if (is.null(strata)) NULL else strata[k], offset = NULL, init = NULL, control = ctl, weights = w[k], method = "efron", rownames = NULL, resid = FALSE)
  b <- f$coefficients; names(b) <- colnames(X); b }
# weighted Breslow cumulative baseline hazard on time since examination, from members of one group with their own linear predictor
breslow <- function(lp, tt, ev, w, times) { o <- order(tt); ts <- tt[o]; es <- ev[o]; ws <- (w * exp(lp))[o]; wd <- w[o]
  cs <- rev(cumsum(rev(ws))); ut <- sort(unique(ts[es == 1])); first <- match(ut, ts)
  dd <- tapply(wd[es == 1], ts[es == 1], sum)[as.character(ut)]; inc <- dd / cs[first]; vapply(times, function(h) sum(inc[ut <= h]), 0) }

# ================================================================ spline basis and the five models
# standardised 10-year risk difference per 1,000 for one fitted model. f1, f0: each adult's score contribution to the linear
# predictor if Black and if White; base: age and sex part. Baselines (weighted Breslow, by race) use each race's own predictor.
rd3 <- function(d, w, base, f1, f0, tt, ev, aw = w, base1 = base, base0 = base) { R <- list()   # aw: averaging weights; base1, base0: age and sex part if Black, if White
  for (g in c(1, 0)) { k <- d$bw == g & w > 0; own <- base + ifelse(d$bw == 1, f1, f0)
    H <- breslow(own[k], tt[k], ev[k], w[k], 120); R[[as.character(g)]] <- 1 - exp(-H * exp(if (g == 1) base1 + f1 else base0 + f0)) }
  dif <- R[["1"]] - R[["0"]]; kb <- d$bw == 1; kw <- d$bw == 0
  1000 * c(all = weighted.mean(dif, aw), black = weighted.mean(dif[kb], aw[kb]), white = weighted.mean(dif[kw], aw[kw])) }
shape_one <- function(d, w, s, Z, tt, ev, grid = NULL, aw = w, X = cbind(age = d$age, female = d$female), X1 = X, X0 = X) { y <- Surv(tt, ev); out <- c(); nx <- ncol(X)
  bx <- function(b) structure(drop(X %*% b[1:nx]), b = b[1:nx])   # age and sex part of the predictor, with its coefficients
  rdx <- function(base, f1, f0) { b <- attr(base, "b"); rd3(d, w, base, f1, f0, tt, ev, aw, drop(X1 %*% b), drop(X0 %*% b)) }
  b0 <- cox1(X, y, w, d$bw); base0 <- bx(b0); r <- rdx(base0, 0, 0); out[paste0("m0.", names(r))] <- r
  # common linear
  b <- cox1(cbind(X, s = s), y, w, d$bw); f <- b[["s"]] * s; r <- rdx(bx(b), f, f); out[paste0("CL.", names(r))] <- r
  # race-specific linear
  b <- cox1(cbind(X, s = s, sB = s * d$bw), y, w, d$bw); r <- rdx(bx(b), (b[["s"]] + b[["sB"]]) * s, b[["s"]] * s)
  out[paste0("SL.", names(r))] <- r; out["SL.slopeB"] <- b[["s"]] + b[["sB"]]; out["SL.slopeW"] <- b[["s"]]; out["SL.inter"] <- b[["sB"]]
  # common flexible
  b <- cox1(cbind(X, Z), y, w, d$bw); f <- drop(Z %*% b[colnames(Z)]); r <- rdx(bx(b), f, f); out[paste0("CF.", names(r))] <- r
  # race-specific flexible
  ZB <- Z * d$bw; colnames(ZB) <- paste0(colnames(Z), "B"); b <- cox1(cbind(X, Z, ZB), y, w, d$bw)
  bw0 <- b[colnames(Z)]; bw1 <- bw0 + b[colnames(ZB)]
  r <- rdx(bx(b), drop(Z %*% bw1), drop(Z %*% bw0)); out[paste0("SF.", names(r))] <- r
  out[paste0("SF.bW.", colnames(Z))] <- bw0; out[paste0("SF.bI.", colnames(Z))] <- b[colnames(ZB)]
  if (!is.null(grid)) { G <- grid$Z; ref <- grid$ref   # log relative hazard against the median score, by race
    out[paste0("curveW.", seq_len(nrow(G)))] <- drop(G %*% bw0) - drop(ref %*% bw0)
    out[paste0("curveB.", seq_len(nrow(G)))] <- drop(G %*% bw1) - drop(ref %*% bw1) }
  out }
wald <- function(R, cols, A = diag(length(cols))) { est <- drop(A %*% R[1, cols, drop = TRUE]); V <- A %*% cov(R[-1, cols, drop = FALSE], use = "complete.obs") %*% t(A)
  X2 <- tryCatch(drop(t(est) %*% solve(V, est)), error = function(e) NA_real_); c(chisq = X2, df = length(est), p = pchisq(X2, length(est), lower.tail = FALSE)) }
summarise_shape <- function(R, sample, n, nb, deaths) { L <- list(); add <- function(z) L[[length(L) + 1]] <<- z
  for (m in c("m0", "CL", "SL", "CF", "SF")) for (st in c("all", "black", "white")) {
    add(ci(R[, paste0(m, ".", st)], sample = sample, model = m, standard = st, stat = "risk difference per 1,000"))
    if (m != "m0") { add(ci(R[, paste0("m0.", st)] - R[, paste0(m, ".", st)], sample = sample, model = m, standard = st, stat = "reduction per 1,000"))
      add(ci(100 * (R[, paste0("m0.", st)] - R[, paste0(m, ".", st)]) / R[, paste0("m0.", st)], sample = sample, model = m, standard = st, stat = "removed, %")) } }
  for (st in c("all", "black", "white")) { g <- function(m) R[, paste0(m, ".", st)]
    add(ci(g("SL") - g("CL"), sample = sample, model = "SL minus CL", standard = st, stat = "paired contrast per 1,000"))
    add(ci(g("SF") - g("CF"), sample = sample, model = "SF minus CF", standard = st, stat = "paired contrast per 1,000"))
    add(ci((g("SL") - g("CL")) - (g("SF") - g("CF")), sample = sample, model = "(SL minus CL) minus (SF minus CF)", standard = st, stat = "paired contrast per 1,000"))
    add(ci(g("SL") - g("SF"), sample = sample, model = "SL minus SF", standard = st, stat = "paired contrast per 1,000")) }
  add(ci(100 * ((R[, "m0.black"] - R[, "SL.black"]) / R[, "m0.black"] - (R[, "m0.all"] - R[, "SL.all"]) / R[, "m0.all"]), sample = sample, model = "SL",
         standard = "black minus all", stat = "removed, percentage points"))
  for (k in c("SL.slopeB", "SL.slopeW", "SL.inter")) add(ci(R[, k], sample = sample, model = "SL", standard = "", stat = k))
  W <- grep("^SF\\.bW\\.", colnames(R), value = TRUE); I <- grep("^SF\\.bI\\.", colnames(R), value = TRUE); nl <- W[-1]; nlI <- I[-1]
  A1 <- cbind(diag(length(nl)), diag(length(nl)))   # Black nonlinear terms = White + interaction
  tests <- rbind(c(test = "equal linear slopes", wald(R, "SL.inter")), c(test = "equal flexible curves", wald(R, I)))
  if (SPEC %in% c("S0", "S1")) tests <- rbind(c(test = "nonlinearity, White adults", wald(R, nl)), c(test = "nonlinearity, Black adults", wald(R, c(nl, nlI), A1)),
                 c(test = "nonlinearity, both", wald(R, c(nl, nlI), rbind(cbind(diag(length(nl)), 0 * diag(length(nl))), A1))), tests)
  T <- data.frame(sample = sample, model = "Wald", standard = "", stat = tests[, "test"], est = as.numeric(tests[, "chisq"]), lo = as.numeric(tests[, "df"]), hi = as.numeric(tests[, "p"]))
  z <- rbind(do.call(rbind, L), T); z$n <- n; z$n_black <- nb; z$deaths <- deaths; z$replicates <- B; z }
setup <- function(s, d, w = d$wexam, tt = d$tt, ev = d$ev, powers = NULL) { f <- make_spec(SPEC, s, d, w, tt, ev, powers); list(kn = unname(quantile(s, KQ)), Z = f(s), f = f, powers = attr(f, "powers")) }

# ================================================================ 1. Primary population, 1999-2010
s <- rowSums(TPm(x)); sp <- setup(s, x); P0 <- sp$powers; cat("primary flexible specification", SPEC, "powers", sp$powers, "\n")   # P0: fixed for the same score in subsamples
gs <- seq(sp$kn[1], unname(quantile(s, .999)), length.out = 61); grid <- list(Z = sp$f(gs), ref = sp$f(median(s)))   # 1st to 99.9th percentile of the pooled score
RP <- runB(function(i) shape_one(x, wrep(x, x$wexam, i, bt), s, sp$Z, x$tt, x$ev, grid), "primary 1999-2010")
RES <- summarise_shape(RP, "1999-2010", nrow(x), sum(x$bw == 1), sum(x$ev))
cur <- do.call(rbind, lapply(c("W", "B"), function(g) do.call(rbind, lapply(seq_along(gs), function(j)
  ci(RP[, paste0("curve", g, ".", j)], race = ifelse(g == "B", "Black", "White"), score = gs[j])))))
wcsv(cur, "shape_curves.csv")
pd <- do.call(rbind, lapply(c(1, 0), function(g) { k <- x$bw == g; data.frame(race = ifelse(g == 1, "Black", "White"), p = c(.01, .05, .10, .25, .50, .75, .90, .95, .99, .999),
  score = sapply(c(.01, .05, .10, .25, .50, .75, .90, .95, .99, .999), function(p) wq(s[k], x$wexam[k], p))) }))
pd <- rbind(pd, data.frame(race = "knots", p = KQ, score = sp$kn)); wcsv(pd, "shape_score_dist.csv")
wcsv(RES, "shape_primary.csv")

# ================================================================ 2. Excluding creatinine-based eGFR below 15 (kidney failure range)
# eGFR from creatinine recalibrated as NCHS recommends (1999-2000: 1.013 x + 0.147 mg/dL; 2005-2006: 0.978 x - 0.016 mg/dL),
# as in Table 1. The score itself uses creatinine as released.
xc_ <- x; crm <- x$creat / 88.4
crm <- ifelse(x$cycle == "1999-2000", 1.013 * crm + 0.147, ifelse(x$cycle == "2005-2006", 0.978 * crm - 0.016, crm)); xc_$creat <- 88.4 * crm
x$egfr <- egfr(xc_); rm(xc_, crm); kx <- x$egfr >= 15; xe <- x[kx, ]; se <- s[kx]; spe <- setup(se, xe, powers = P0)
cat("eGFR < 15:", sum(!kx), "(Black", sum(!kx & x$bw == 1), ")\n")
RE <- runB(function(i) shape_one(xe, wrep(xe, xe$wexam, i, bt), se, spe$Z, xe$tt, xe$ev), "eGFR 15 or more")
EG <- summarise_shape(RE, "1999-2010, eGFR 15 or more", nrow(xe), sum(xe$bw == 1), sum(xe$ev))
cnt <- data.frame(sample = "1999-2010", model = "excluded, eGFR below 15", standard = c("black", "white", "all"), stat = "count",
  est = c(sum(!kx & x$bw == 1), sum(!kx & x$bw == 0), sum(!kx)), lo = c(sum(!kx & x$bw == 1 & x$ev == 1), sum(!kx & x$bw == 0 & x$ev == 1), sum(!kx & x$ev == 1)), hi = NA,
  n = nrow(x), n_black = sum(x$bw == 1), deaths = sum(x$ev), replicates = B)
wcsv(rbind(EG, cnt), "shape_egfr15.csv")

# ================================================================ 3. Influence series: highest 0.1%, 0.5%, 1% and 2.5% of scores removed
# from fitting and averaging, flexible terms fixed at the primary ones, paired with section 1 (same replicates)
CUTS <- c(.001, .005, .01, .025); KEEP <- sapply(CUTS, function(p) as.numeric(s <= quantile(s, 1 - p)))
RT <- runB(function(i) { w <- wrep(x, x$wexam, i, bt); o <- c()
  for (j in seq_along(CUTS)) { wk <- w * KEEP[, j]; r <- shape_one(x, wk, s, sp$Z, x$tt, x$ev, aw = wk); o[paste0("c", j, ".", names(r))] <- r }
  o }, "influence series 1999-2010")
SR <- list(); add <- function(z) SR[[length(SR) + 1]] <<- z
for (j in 0:length(CUTS)) { g <- function(q) if (j == 0) RP[, q] else RT[, paste0("c", j, ".", q)]
  rem <- if (j == 0) rep(FALSE, nrow(x)) else KEEP[, j] == 0
  meta <- data.frame(top_removed_pct = if (j == 0) 0 else 100 * CUTS[j], n_removed = sum(rem), black_removed = sum(rem & x$bw == 1), deaths_removed = sum(rem & x$ev == 1),
                     threshold = if (j == 0) NA else unname(quantile(s, 1 - CUTS[j])))
  for (st in c("all", "black", "white")) {
    for (m in c("m0", "CL", "SL", "CF", "SF")) add(cbind(meta, ci(g(paste0(m, ".", st)), standard = st, quantity = m)))
    add(cbind(meta, ci(g(paste0("SL.", st)) - g(paste0("SF.", st)), standard = st, quantity = "SL minus SF")))
    add(cbind(meta, ci(g(paste0("SL.", st)) - g(paste0("CL.", st)), standard = st, quantity = "SL minus CL")))
    add(cbind(meta, ci(g(paste0("CL.", st)) - g(paste0("CF.", st)), standard = st, quantity = "CL minus CF")))
    if (j > 0) { add(cbind(meta, ci((RP[, paste0("SL.", st)] - RP[, paste0("SF.", st)]) - (g(paste0("SL.", st)) - g(paste0("SF.", st))), standard = st, quantity = "SL minus SF, full minus trimmed")))
      add(cbind(meta, ci(RP[, paste0("CL.", st)] - g(paste0("CL.", st)), standard = st, quantity = "CL, full minus trimmed"))) } }
  add(cbind(meta, ci(g("SL.inter"), standard = "", quantity = "SL.inter")))
  wt <- wald(if (j == 0) RP else RT, if (j == 0) grep("^SF\\.bI\\.", colnames(RP), value = TRUE) else grep(paste0("^c", j, "\\.SF\\.bI\\."), colnames(RT), value = TRUE))
  add(cbind(meta, data.frame(est = wt[["chisq"]], lo = wt[["df"]], hi = wt[["p"]], standard = "", quantity = "Wald equal flexible curves: chisq, df, P"))) }
wcsv(do.call(rbind, SR), "shape_series.csv")

# ================================================================ 4. NHANES III rebuilt Klemera-Doubal age (marker sum), 10-year follow-up
sk <- rowSums(kterms(d3, K)); spk <- setup(sk, d3, d3$wexam, d3$tt10, d3$ev10)
RK <- runB(function(i) shape_one(d3, wrep(d3, d3$wexam, i, bt3), sk, spk$Z, d3$tt10, d3$ev10), "NHANES III Klemera-Doubal")
wcsv(summarise_shape(RK, "NHANES III, Klemera-Doubal sample", nrow(d3), sum(d3$bw == 1), sum(d3$ev10)), "shape_kdm.csv")

# ================================================================ 5. Direct 10-year logistic models, 1999-2008 (complete 10-year follow-up)
x8 <- x[x$cycle %in% CY$cycle[1:5], ]; s8 <- rowSums(TPm(x8)); sp8 <- setup(s8, x8, powers = P0); y8 <- x8$ev
lg <- function(X, w, link = "logit") { X <- cbind(1, X); w <- w / mean(w)   # weights scaled to mean 1 for stable fitting
  b <- suppressWarnings(glm.fit(X, y8, weights = w, family = quasibinomial())$coefficients); if (link == "logit") return(b)
  # complementary log-log: Newton-Raphson with step halving from the logistic estimates (glm.fit's IRLS fails to converge here)
  ll <- function(b) { m <- exp(drop(X %*% b)); sum(w * ifelse(y8 == 1, log(-expm1(-m)), -m)) }
  gh <- function(b) { m <- exp(drop(X %*% b)); r <- ifelse(y8 == 1, m / expm1(m), 0); h1 <- ifelse(y8 == 1, r - r^2 * exp(m), 0) - (1 - y8) * m
    h1[!is.finite(h1)] <- 0; list(g = drop(t(X) %*% (w * (r - (1 - y8) * m))), H = t(X) %*% (X * (w * h1))) }
  for (k in 1:100) { q <- gh(b); if (max(abs(q$g)) < 1e-8) break
    st <- -solve(q$H, q$g); h <- 1; l0 <- ll(b); while (ll(b + h * st) < l0 && h > 1e-10) h <- h / 2; b <- b + h * st
    if (abs(ll(b) - l0) < 1e-12 * (abs(l0) + 0.1)) break }   # log likelihood unchanged to machine precision
  if (max(abs(gh(b)$g)) > 1e-3) stop("complementary log-log fit did not converge"); b }
lrd <- function(w, X1, X0, b, inv = plogis) { p1 <- inv(drop(cbind(1, X1) %*% b)); p0 <- inv(drop(cbind(1, X0) %*% b)); d <- p1 - p0; kb <- x8$bw == 1
  1000 * c(all = weighted.mean(d, w), black = weighted.mean(d[kb], w[kb])) }
logit_one <- function(i, link = "logit") { w <- wrep(x8, x8$wexam, i, bt); A <- cbind(age = x8$age, female = x8$female); one <- rep(1, nrow(x8)); zero <- 0 * one; out <- c()
  Zs <- sp8$Z
  mk <- function(lab, M, inter) { X <- cbind(bw = x8$bw, A, M); if (inter) X <- cbind(X, M * x8$bw); b <- lg(X, w, link)
    X1 <- cbind(bw = one, A, M); X0 <- cbind(bw = zero, A, M); if (inter) { X1 <- cbind(X1, M); X0 <- cbind(X0, M * 0) }
    r <- lrd(w, X1, X0, b, if (link == "logit") plogis else function(e) -expm1(-exp(e))); out[paste0(lab, ".", names(r))] <<- r }
  mk("m0", NULL, FALSE); mk("CL", cbind(s = s8), FALSE); mk("SL", cbind(s = s8), TRUE); mk("CF", Zs, FALSE); mk("SF", Zs, TRUE); out }
RL <- runB(logit_one, "logistic 1999-2008")
LG <- list(); for (m in c("m0", "CL", "SL", "CF", "SF")) for (st in c("all", "black")) LG[[length(LG) + 1]] <- ci(RL[, paste0(m, ".", st)], model = m, standard = st, stat = "risk difference per 1,000")
for (m in c("CL", "SL", "CF", "SF")) for (st in c("all", "black"))
  LG[[length(LG) + 1]] <- ci(100 * (RL[, paste0("m0.", st)] - RL[, paste0(m, ".", st)]) / RL[, paste0("m0.", st)], model = m, standard = st, stat = "removed, %")
for (st in c("all", "black")) { g <- function(m) RL[, paste0(m, ".", st)]
  LG[[length(LG) + 1]] <- ci(g("SL") - g("CL"), model = "SL minus CL", standard = st, stat = "paired contrast per 1,000")
  LG[[length(LG) + 1]] <- ci(g("SF") - g("CF"), model = "SF minus CF", standard = st, stat = "paired contrast per 1,000")
  LG[[length(LG) + 1]] <- ci(g("SL") - g("SF"), model = "SL minus SF", standard = st, stat = "paired contrast per 1,000") }
LG <- do.call(rbind, LG); LG$n <- nrow(x8); LG$deaths <- sum(y8); LG$replicates <- B; wcsv(LG, "shape_logistic.csv")

# ================================================================ 6. Leave-one-cycle-out prediction, 1999-2008
pred <- matrix(NA, nrow(x8), 4, dimnames = list(NULL, c("CL", "SL", "CF", "SF")))
for (cyc in CY$cycle[1:5]) { tr <- x8$cycle != cyc; te <- !tr; d <- x8[tr, ]; str <- s8[tr]; ftr <- make_spec(SPEC, str, d, d$wexam)
  Zt <- ftr(str); Ze <- ftr(s8[te]); X <- cbind(age = d$age, female = d$female); Xe <- cbind(age = x8$age[te], female = x8$female[te]); y <- Surv(d$tt, d$ev); w <- d$wexam
  fit <- function(M, Me, inter) { MM <- if (inter) cbind(M, M * d$bw) else M; b <- cox1(cbind(X, MM), y, w, d$bw); nb <- ncol(M)
    bW <- b[3:(2 + nb)]; bB <- if (inter) bW + b[(3 + nb):(2 + 2 * nb)] else bW
    own <- drop(X %*% b[1:2]) + ifelse(d$bw == 1, drop(M %*% bB), drop(M %*% bW)); p <- numeric(sum(te))
    for (g in c(1, 0)) { k <- d$bw == g; H <- breslow(own[k], d$tt[k], d$ev[k], w[k], 120); ke <- x8$bw[te] == g
      p[ke] <- 1 - exp(-H * exp(drop(Xe[ke, , drop = FALSE] %*% b[1:2]) + drop(Me[ke, , drop = FALSE] %*% (if (g == 1) bB else bW)))) }
    p }
  pred[te, "CL"] <- fit(cbind(s = str), cbind(s = s8[te]), FALSE); pred[te, "SL"] <- fit(cbind(s = str), cbind(s = s8[te]), TRUE)
  pred[te, "CF"] <- fit(Zt, Ze, FALSE); pred[te, "SF"] <- fit(Zt, Ze, TRUE) }
pc8 <- pmin(pmax(pred, 1e-6), 1 - 1e-6); LL <- -(y8 * log(pc8) + (1 - y8) * log(1 - pc8)); BR <- (y8 - pred)^2
PR <- runB(function(i) { w <- wrep(x8, x8$wexam, i, bt); o <- c()
  for (m in colnames(pred)) { o[paste0("logloss.", m)] <- weighted.mean(LL[, m], w); o[paste0("brier.", m)] <- weighted.mean(BR[, m], w) }
  for (g in c(1, 0)) { k <- x8$bw == g; for (m in colnames(pred)) o[paste0("logloss.", m, ".", ifelse(g == 1, "black", "white"))] <- weighted.mean(LL[k, m], w[k]) }
  o }, "prediction 1999-2008")
PRD <- list(); for (cn in colnames(PR)) PRD[[length(PRD) + 1]] <- ci(PR[, cn], quantity = cn)
for (sc in c("logloss", "brier")) for (pr in list(c("SF", "SL"), c("CF", "SL"), c("SF", "CF"), c("SL", "CL"))) {
  a <- PR[, paste0(sc, ".", pr[1])] - PR[, paste0(sc, ".", pr[2])]; PRD[[length(PRD) + 1]] <- ci(1000 * a, quantity = paste0(sc, " x 1000, ", pr[1], " minus ", pr[2])) }
cyc <- do.call(rbind, lapply(CY$cycle[1:5], function(cc) { k <- x8$cycle == cc; data.frame(quantity = paste("logloss by cycle", cc, colnames(pred)),
  est = sapply(colnames(pred), function(m) weighted.mean(LL[k, m], x8$wexam[k])), lo = NA, hi = NA) }))
PRD <- rbind(do.call(rbind, PRD), cyc); PRD$n <- nrow(x8); PRD$deaths <- sum(y8); PRD$replicates <- B; wcsv(PRD, "shape_prediction.csv")

# ================================================================ 7. Cox models in the same 1999-2008 adults as the logistic models (paired with them)
RC8 <- runB(function(i) shape_one(x8, wrep(x8, x8$wexam, i, bt), s8, sp8$Z, x8$tt, x8$ev), "Cox 1999-2008")
C8 <- summarise_shape(RC8, "1999-2008, Cox", nrow(x8), sum(x8$bw == 1), sum(x8$ev))
for (st in c("all", "black")) { k <- complete.cases(RC8[, c(paste0(c("SL", "SF"), ".", st))]) & complete.cases(RL[, paste0(c("SL", "SF"), ".", st)])
  v <- (RC8[, paste0("SL.", st)] - RC8[, paste0("SF.", st)]) - (RL[, paste0("SL.", st)] - RL[, paste0("SF.", st)])
  C8 <- rbind(C8, data.frame(ci(v, sample = "1999-2008, Cox minus logistic", model = "SL minus SF", standard = st, stat = "paired contrast per 1,000"),
                             n = nrow(x8), n_black = sum(x8$bw == 1), deaths = sum(x8$ev), replicates = B)) }
wcsv(C8, "shape_cox0108.csv")

# ================================================================ 8. Age-inclusive Phenotypic Age as the score, 1999-2010 (age also entered separately)
pa <- pheno(x); spa <- setup(pa, x)
RA <- runB(function(i) shape_one(x, wrep(x, x$wexam, i, bt), pa, spa$Z, x$tt, x$ev), "age-inclusive Phenotypic Age")
wcsv(summarise_shape(RA, "1999-2010, age-inclusive Phenotypic Age", nrow(x), sum(x$bw == 1), sum(x$ev)), "shape_ageinclusive.csv")

# weighted share of each race above the upper outer knot (99th percentile, shaded in Fig. 1b)
up <- do.call(rbind, lapply(c(1, 0), function(g) { k <- x$bw == g
  data.frame(race = ifelse(g == 1, "Black", "White"), knot = sp$kn[6], pct_above = 100 * sum(x$wexam[k] * (s[k] > sp$kn[6])) / sum(x$wexam[k]), n_above = sum(s[k] > sp$kn[6])) }))
wcsv(up, "shape_upper_tail_share.csv")

# ================================================================ 9. Diagnostics for the contrast between race-specific lines and curves (SL minus SF, whole-sample standard)
# 9a-9g: point estimates with full sample weights (exploratory). 9h: complementary log-log binary models with the paired bootstrap.
DG <- list(); dg <- function(block, analysis, r, n) DG[[length(DG) + 1]] <<- data.frame(block, analysis, n_fit = n,
  m0 = r[["m0.all"]], SL = r[["SL.all"]], SF = r[["SF.all"]], SL_minus_SF = r[["SL.all"]] - r[["SF.all"]])
dg("primary", "as reported", shape_one(x, x$wexam, s, sp$Z, x$tt, x$ev), nrow(x))
# 9a. highest scores excluded from averaging only, or from fitting and averaging (knots fixed or recalculated)
for (p in c(.001, .01)) { k <- s <= quantile(s, 1 - p); d <- x[k, ]; lab <- sprintf("highest %s%% of scores (%d adults)", 100 * p, sum(!k))
  dg("upper tail", paste(lab, "excluded from averaging only"), shape_one(x, x$wexam, s, sp$Z, x$tt, x$ev, aw = x$wexam * k), nrow(x))
  dg("upper tail", paste(lab, "excluded from fitting and averaging, basis fixed"), shape_one(d, d$wexam, s[k], sp$Z[k, ], d$tt, d$ev), sum(k))
  dg("upper tail", paste(lab, "excluded from fitting and averaging, basis re-chosen"), shape_one(d, d$wexam, s[k], setup(s[k], d)$Z, d$tt, d$ev), sum(k)) }
# 9b. restricted cubic splines with four, five and six knots
for (q in list(c(.05, .35, .65, .95), c(.05, .275, .50, .725, .95), KQ))
  dg("knots", sprintf("%d knots at the %s percentiles", length(q), paste(100 * q, collapse = ", ")), shape_one(x, x$wexam, s, rcs_basis(s, unname(quantile(s, q))), x$tt, x$ev), nrow(x))
# 9c. age as a restricted cubic spline (four knots), with age and sex terms differing by race
Ag <- rcs_basis(x$age, unname(quantile(x$age, c(.05, .35, .65, .95)))); colnames(Ag) <- paste0("age", 0:2)
XA <- function(b) { M <- cbind(Ag, female = x$female); MB <- M * b; colnames(MB) <- paste0(colnames(M), "B"); cbind(M, MB) }
dg("age", "age spline, age and sex terms differing by race", shape_one(x, x$wexam, s, sp$Z, x$tt, x$ev, X = XA(x$bw), X1 = XA(1), X0 = XA(0)), nrow(x))
# 9d. score composition: creatinine and red cell distribution width terms omitted (knots recalculated)
TP <- TPm(x)
for (o in list("creat", "rdw", c("creat", "rdw"))) { so <- rowSums(TP[, !colnames(TP) %in% paste0("t_", o), drop = FALSE])
  dg("score composition", paste("score without", paste(o, collapse = " and ")), shape_one(x, x$wexam, so, setup(so, x)$Z, x$tt, x$ev), nrow(x)) }
# 9e. coefficients allowed to differ between years 0-5 and 5-10 of follow-up (counting-process split at 60 months)
breslow_cp <- function(lp, t0, t1, ev, w, times) { ut <- sort(unique(t1[ev == 1])); r <- w * exp(lp)
  inc <- vapply(ut, function(u) sum(w[ev == 1 & t1 == u]) / sum(r[t0 < u & t1 >= u]), 0); vapply(times, function(h) sum(inc[ut <= h]), 0) }
tv_one <- function(d, w, s, Z, vary_adj, vary_score) { n <- nrow(d); r2 <- which(d$tt > 60)
  ii <- c(seq_len(n), r2); P2 <- rep(0:1, c(n, length(r2))); t0 <- c(rep(0, n), rep(60, length(r2))); t1 <- c(pmin(d$tt, 60), d$tt[r2])
  ev <- c(d$ev * (d$tt <= 60), d$ev[r2]); bw <- d$bw[ii]; wr <- w[ii]; y <- Surv(t0, t1, ev); A <- cbind(age = d$age, female = d$female)
  per <- function(M, vary) if (!vary) M else { a <- M * (1 - P2); b <- M * P2; colnames(a) <- paste0(colnames(M), ".1"); colnames(b) <- paste0(colnames(M), ".2"); cbind(a, b) }
  cf <- function(b, nm, vary, p) b[if (vary) paste0(nm, ".", p) else nm]
  out <- c()
  for (m in c("SL", "SF")) { M <- if (m == "SL") cbind(s = s) else Z; MB <- M * d$bw; colnames(MB) <- paste0(colnames(M), "B")
    XX <- cbind(per(A[ii, ], vary_adj), per(cbind(M, MB)[ii, ], vary_score)); b <- cox1(XX, y, wr, bw); lp <- drop(XX %*% b)
    H <- lapply(c(1, 0), function(g) { k <- bw == g & wr > 0; breslow_cp(lp[k], t0[k], t1[k], ev[k], wr[k], c(60, 120)) })
    lin <- function(g, p) drop(A %*% cf(b, colnames(A), vary_adj, p)) + drop(M %*% cf(b, colnames(M), vary_score, p)) +
      g * drop(M %*% cf(b, colnames(MB), vary_score, p))
    risk <- function(g) { h <- H[[2 - g]]; 1 - exp(-(h[1] * exp(lin(g, 1)) + (h[2] - h[1]) * exp(lin(g, 2)))) }
    out[paste0(m, ".all")] <- 1000 * weighted.mean(risk(1) - risk(0), w) }
  out[["m0.all"]] <- NA; out }
dg("follow-up period", "check: no coefficient differing (reproduces the primary estimates)", tv_one(x, x$wexam, s, sp$Z, FALSE, FALSE), nrow(x))
dg("follow-up period", "age and sex coefficients differing between years 0-5 and 5-10", tv_one(x, x$wexam, s, sp$Z, TRUE, FALSE), nrow(x))
dg("follow-up period", "all coefficients differing between years 0-5 and 5-10", tv_one(x, x$wexam, s, sp$Z, TRUE, TRUE), nrow(x))
# 9f. each primary sampling unit omitted in turn (jackknife; the other units in its stratum reweighted)
ky <- paste(x$strata, x$psu, sep = ":"); ups <- unique(ky); nps <- tapply(ups, sub(":.*", "", ups), length)
JK <- unlist(mclapply(ups, function(u) { st <- sub(":.*", "", u); w <- x$wexam * ifelse(ky == u, 0, ifelse(x$strata == as.numeric(st), nps[[st]] / (nps[[st]] - 1), 1))
  r <- shape_one(x, w, s, sp$Z, x$tt, x$ev); r[["SL.all"]] - r[["SF.all"]] }, mc.cores = CORES))
DGt <- do.call(rbind, DG)
DGt <- rbind(DGt, data.frame(block = "jackknife", analysis = sprintf("each of %d primary sampling units omitted: minimum", length(ups)), n_fit = NA, m0 = NA, SL = NA, SF = NA, SL_minus_SF = min(JK)),
                  data.frame(block = "jackknife", analysis = sprintf("each of %d primary sampling units omitted: maximum", length(ups)), n_fit = NA, m0 = NA, SL = NA, SF = NA, SL_minus_SF = max(JK)))
wcsv(DGt, "shape_diagnostics.csv")
# 9g. withheld-cycle calibration above the upper outer knot (1999-2008; predictions from section 6)
cal <- do.call(rbind, lapply(c(1, 0), function(g) { k <- x8$bw == g & s8 > sp$kn[6]; w <- x8$wexam[k]
  data.frame(race = ifelse(g == 1, "Black", "White"), knot = sp$kn[6], n = sum(k), deaths = sum(y8[k]), observed = 1000 * weighted.mean(y8[k], w),
             CL = 1000 * weighted.mean(pred[k, "CL"], w), SL = 1000 * weighted.mean(pred[k, "SL"], w), CF = 1000 * weighted.mean(pred[k, "CF"], w), SF = 1000 * weighted.mean(pred[k, "SF"], w)) }))
wcsv(cal, "shape_calibration_upper.csv")
# 9h. direct 10-year binary models with a complementary log-log link, 1999-2008, paired with the Cox and logistic replicates
RG <- runB(function(i) logit_one(i, "cloglog"), "complementary log-log 1999-2008")
CG <- list(); add <- function(z) CG[[length(CG) + 1]] <<- z
for (st in c("all", "black")) { g <- function(R, m) R[, paste0(m, ".", st)]
  for (m in c("m0", "SL", "SF")) add(ci(g(RG, m), model = m, standard = st, stat = "risk difference per 1,000"))
  for (m in c("SL", "SF")) add(ci(100 * (g(RG, "m0") - g(RG, m)) / g(RG, "m0"), model = m, standard = st, stat = "removed, %"))
  add(ci(g(RG, "SL") - g(RG, "SF"), model = "SL minus SF", standard = st, stat = "paired contrast per 1,000"))
  add(ci((g(RC8, "SL") - g(RC8, "SF")) - (g(RG, "SL") - g(RG, "SF")), model = "SL minus SF, Cox minus complementary log-log", standard = st, stat = "paired contrast per 1,000"))
  add(ci((g(RG, "SL") - g(RG, "SF")) - (g(RL, "SL") - g(RL, "SF")), model = "SL minus SF, complementary log-log minus logistic", standard = st, stat = "paired contrast per 1,000")) }
CG <- do.call(rbind, CG); CG$n <- nrow(x8); CG$deaths <- sum(y8); CG$replicates <- B; wcsv(CG, "shape_cloglog.csv")

# 9i. composition of the highest 1% of scores: adults with eGFR below 15 and mean marker terms (years), against the rest
k1 <- s > quantile(s, .99); TPk <- TPm(x)
wcsv(data.frame(group = c("highest 1%", "rest"), n = c(sum(k1), sum(!k1)), egfr_below_15 = c(sum(k1 & x$egfr < 15), sum(!k1 & x$egfr < 15)),
  rdw_15_or_more_pct = 100 * c(mean(x$rdw[k1] >= 15), mean(x$rdw[!k1] >= 15)), rbind(colMeans(TPk[k1, ]), colMeans(TPk[!k1, ]))), "shape_top1_composition.csv")

# ================================================================ 10. Link chosen on held-out fit: leave-one-cycle-out log loss, 1999-2008, for 10-year
# binary models with logit and complementary log-log links (the models of sections 5 and 9h, flexible powers re-chosen in the training
# cycles as in section 6), beside the Cox predictions of section 6; the held-out losses are resampled with the fitted models fixed
lgf <- function(X, y, w, link) { X <- cbind(1, X); w <- w / mean(w)
  b <- suppressWarnings(glm.fit(X, y, weights = w, family = quasibinomial())$coefficients); if (link == "logit") return(b)
  ll <- function(b) { m <- exp(drop(X %*% b)); sum(w * ifelse(y == 1, log(-expm1(-m)), -m)) }
  gh <- function(b) { m <- exp(drop(X %*% b)); r <- ifelse(y == 1, m / expm1(m), 0); h1 <- ifelse(y == 1, r - r^2 * exp(m), 0) - (1 - y) * m
    h1[!is.finite(h1)] <- 0; list(g = drop(t(X) %*% (w * (r - (1 - y) * m))), H = t(X) %*% (X * (w * h1))) }
  for (k in 1:100) { q <- gh(b); if (max(abs(q$g)) < 1e-8) break
    st <- -solve(q$H, q$g); h <- 1; l0 <- ll(b); while (ll(b + h * st) < l0 && h > 1e-10) h <- h / 2; b <- b + h * st
    if (abs(ll(b) - l0) < 1e-12 * (abs(l0) + 0.1)) break }
  if (max(abs(gh(b)$g)) > 1e-3) stop("complementary log-log fit did not converge"); b }
LK <- c("logit", "cloglog"); pb <- matrix(NA, nrow(x8), 8, dimnames = list(NULL, paste0(rep(c("CL", "SL", "CF", "SF"), 2), ".", rep(LK, each = 4))))
for (cyc in CY$cycle[1:5]) { tr <- x8$cycle != cyc; te <- !tr; d <- x8[tr, ]; str <- s8[tr]; ftr <- make_spec(SPEC, str, d, d$wexam)
  A <- cbind(age = d$age, female = d$female); Ae <- cbind(age = x8$age[te], female = x8$female[te])
  for (lk in LK) { inv <- if (lk == "logit") plogis else function(e) -expm1(-exp(e))
    for (m in c("CL", "SL", "CF", "SF")) { M <- if (m %in% c("CL", "SL")) cbind(s = str) else ftr(str); Me <- if (m %in% c("CL", "SL")) cbind(s = s8[te]) else ftr(s8[te])
      inter <- m %in% c("SL", "SF"); X <- cbind(bw = d$bw, A, M); Xe <- cbind(bw = x8$bw[te], Ae, Me)
      if (inter) { X <- cbind(X, M * d$bw); Xe <- cbind(Xe, Me * x8$bw[te]) }
      b <- lgf(X, d$ev, d$wexam, lk); pb[te, paste0(m, ".", lk)] <- inv(drop(cbind(1, Xe) %*% b)) } } }
PB <- cbind(pred, pb); colnames(PB)[1:4] <- paste0(colnames(pred), ".cox")
pcb <- pmin(pmax(PB, 1e-6), 1 - 1e-6); LLb <- -(y8 * log(pcb) + (1 - y8) * log(1 - pcb))
PL <- runB(function(i) { w <- wrep(x8, x8$wexam, i, bt); vapply(colnames(PB), function(m) weighted.mean(LLb[, m], w), 0) }, "link prediction 1999-2008")
LP <- list(); for (m in colnames(PB)) LP[[length(LP) + 1]] <- ci(1000 * PL[, m], model = m, quantity = "logloss x 1000")
for (m in c("CL", "SL", "CF", "SF")) { d1 <- function(a, b) ci(1000 * (PL[, paste0(m, ".", a)] - PL[, paste0(m, ".", b)]), model = paste0(m, ", ", a, " minus ", b), quantity = "logloss x 1000")
  LP[[length(LP) + 1]] <- d1("cloglog", "logit"); LP[[length(LP) + 1]] <- d1("cox", "cloglog"); LP[[length(LP) + 1]] <- d1("cox", "logit") }
LP <- do.call(rbind, LP); LP$n <- nrow(x8); LP$deaths <- sum(y8); LP$replicates <- B; wcsv(LP, "shape_link_prediction.csv")

# ================================================================ 11. Score composition and creatinine version, paired with section 1:
# the score without the red cell distribution width term, without the creatinine term, without both, and with creatinine
# recalibrated as for eGFR (powers chosen for each score in the primary population)
crr <- x$creat / 88.4; crr <- ifelse(x$cycle == "1999-2000", 1.013 * crr + 0.147, ifelse(x$cycle == "2005-2006", 0.978 * crr - 0.016, crr))
xr <- x; xr$creat <- 88.4 * crr; TPx <- TPm(x)
SV <- list(no_rdw = rowSums(TPx[, colnames(TPx) != "t_rdw"]), no_creat = rowSums(TPx[, colnames(TPx) != "t_creat"]),
           no_rdw_creat = rowSums(TPx[, !colnames(TPx) %in% c("t_rdw", "t_creat")]), creat_recalibrated = rowSums(TPm(xr)))
SZ <- lapply(SV, function(v) setup(v, x)); rm(xr)
RV <- runB(function(i) { w <- wrep(x, x$wexam, i, bt); o <- c()
  for (v in names(SV)) { r <- shape_one(x, w, SV[[v]], SZ[[v]]$Z, x$tt, x$ev); o[paste0(v, ".", names(r))] <- r }
  o }, "score composition and creatinine version")
CV <- list()
for (v in names(SV)) { g <- function(q) RV[, paste0(v, ".", q)]
  for (st in c("all", "black")) { for (m in c("m0", "CL", "SL", "CF", "SF")) CV[[length(CV) + 1]] <- ci(g(paste0(m, ".", st)), score = v, standard = st, quantity = m)
    for (m in c("SL", "SF")) CV[[length(CV) + 1]] <- ci(100 * (g(paste0("m0.", st)) - g(paste0(m, ".", st))) / g(paste0("m0.", st)), score = v, standard = st, quantity = paste(m, "removed, %"))
    CV[[length(CV) + 1]] <- ci(g(paste0("SL.", st)) - g(paste0("SF.", st)), score = v, standard = st, quantity = "SL minus SF")
    CV[[length(CV) + 1]] <- ci(g(paste0("SF.", st)) - RP[, paste0("SF.", st)], score = v, standard = st, quantity = "SF, this score minus primary")
    CV[[length(CV) + 1]] <- ci((g(paste0("SL.", st)) - g(paste0("SF.", st))) - (RP[, paste0("SL.", st)] - RP[, paste0("SF.", st)]), score = v, standard = st, quantity = "SL minus SF, this score minus primary") } }
CV <- do.call(rbind, CV); CV$powers <- sapply(SZ, function(z) paste(z$powers, collapse = ", "))[CV$score]; CV$n <- nrow(x); CV$replicates <- B
wcsv(CV, "shape_score_variants.csv")

# ================================================================ 12. Proportional hazards in the race-specific flexible model: weighted Schoenfeld tests
# with the Kaplan-Meier time transform, a baseline hazard for each race, weights scaled to mean 1 and a robust variance (as for Table A4)
ZB1 <- sp$Z * x$bw; colnames(ZB1) <- paste0(colnames(sp$Z), "B"); dfp <- data.frame(tt = x$tt, ev = x$ev, bw = x$bw, age = x$age, female = x$female, w = x$wexam / mean(x$wexam), sp$Z, ZB1)
fph <- survival::coxph(as.formula(paste("Surv(tt, ev) ~ age + female +", paste(c(colnames(sp$Z), colnames(ZB1)), collapse = " + "), "+ strata(bw)")),
  data = dfp, weights = w, robust = TRUE, ties = "efron")
zp <- survival::cox.zph(fph, transform = "km", terms = FALSE)
wcsv(data.frame(term = rownames(zp$table), chisq = zp$table[, "chisq"], df = zp$table[, "df"], p = zp$table[, "p"]), "shape_ph_flexible.csv")

# ================================================================ 13. Benchmark for the score composition: each of the nine marker terms dropped
# in turn, powers chosen for each score in the primary population, full-sample point estimates (whole-sample standard)
MD <- do.call(rbind, lapply(colnames(TPx), function(m) { so <- rowSums(TPx[, colnames(TPx) != m, drop = FALSE]); st <- setup(so, x)
  r <- shape_one(x, x$wexam, so, st$Z, x$tt, x$ev)
  data.frame(marker_dropped = sub("^t_", "", m), powers = paste(st$powers, collapse = ", "), m0 = r[["m0.all"]], CL = r[["CL.all"]], SL = r[["SL.all"]], CF = r[["CF.all"]], SF = r[["SF.all"]],
             SL_removed_pct = 100 * (r[["m0.all"]] - r[["SL.all"]]) / r[["m0.all"]], SF_removed_pct = 100 * (r[["m0.all"]] - r[["SF.all"]]) / r[["m0.all"]], SL_minus_SF = r[["SL.all"]] - r[["SF.all"]]) }))
wcsv(MD, "shape_marker_drop.csv")

wcsv(data.frame(block = names(FAILED), failed_replicates = unname(FAILED), replicates = B), "shape_failed_replicates.csv")
writeLines(capture.output(sessionInfo()), file.path(OUT, "shape_sessioninfo.txt"))
cat("All done", format(Sys.time() - t_start), "\n")
```
