## Supplementary material for "How much of the Black–White mortality gap Phenotypic Age accounts for in race-specific linear Cox models depends on fewer than 100 adults with extreme scores": Analysis Code: shared_marker_shape_checks.R

```
# shared_marker_shape_checks.R | Supplementary code | 18 December 2026
# Checks of the primary shape analysis (shared_marker_shape.R, section 1), with the same data, score, flexible basis and paired
# survey bootstrap (same seed, so replicate i here is replicate i there). Sources shared_marker_data.R.
#   1. Tie handling. The primary analysis fits Cox models with Efron's tie correction and takes each race's baseline
#      cumulative hazard from a weighted Breslow estimator. Refitted here (a) as primary, reproducing Table 2, (b) with
#      Breslow ties in both the fit and the baseline, and (c) with Efron ties in both (Efron baseline increments, as
#      survival::survfit uses after an Efron fit). The baseline functions are checked against survival::survfit.
#   2. Fitting versus averaging, 2 x 2: the race-specific lines minus race-specific curves contrast with the highest 1% of
#      scores (190 adults, unweighted 99th percentile as in Table E9) kept or removed in fitting, crossed with kept or
#      removed in the averaging population, basis fixed at the primary one. A fit without the top 1% applied to the full
#      population extrapolates beyond the fitting range.
#   3. shape_primary_replicates.csv: the primary model-standardised risk differences in every replicate (replicate 0 = full
#      sample), the input for paired_shape_contrast() in paired_shape_contrast.R.
# Outputs in SM_OUT: shape_ties.csv, shape_ties_baseline_check.csv, shape_fit_vs_average.csv,
# shape_primary_replicates.csv, shape_checks_failed_replicates.csv, shape_checks_sessioninfo.txt
SCR <- Sys.getenv("SM_SCRIPTS", ".")
source(file.path(SCR, "shared_marker_data.R")); source(file.path(SCR, "shared_marker_spec.R"))
SPEC <- Sys.getenv("SM_SPEC", "S4")
B <- as.integer(Sys.getenv("SM_B_SHAPE", "2000")); t_start <- Sys.time()
qlo <- function(v) unname(quantile(v, .025, na.rm = TRUE)); qhi <- function(v) unname(quantile(v, .975, na.rm = TRUE))
ci <- function(v, ...) data.frame(..., est = v[1], lo = qlo(v[-1]), hi = qhi(v[-1]), row.names = NULL)
FAILED <- c()
runB <- function(f, label) {
  L <- mclapply(0:B, function(i) tryCatch(f(i), error = function(e) NULL), mc.cores = CORES, mc.preschedule = TRUE)
  ok <- vapply(L, function(v) is.numeric(v), logical(1)); stopifnot(ok[1]); nm <- names(L[[1]])
  R <- t(vapply(seq_along(L), function(j) if (ok[j]) unname(L[[j]][nm]) else rep(NA_real_, length(nm)), numeric(length(nm)))); colnames(R) <- nm
  FAILED[label] <<- sum(!ok); cat("replicates failed:", label, sum(!ok), "of", B, format(Sys.time() - t_start), "\n"); R }

# ---------------------------------------------------------------- primary population and bootstrap (as in shared_marker_shape.R)
x <- ALL[S$exam_9910_mort, ]; x$tt[x$tt <= 0] <- 0.5
bt <- psu_boot(x$strata, x$psu, B, 20261217); stopifnot(!anyNA(bt$Mp))
np <- tapply(x$psu, x$strata, function(v) length(unique(v)))
cat("primary population", nrow(x), "| strata", length(np), "| fewest PSUs in a stratum", min(np), "| tied death times:",
    sum(table(x$tt[x$ev == 1]) > 1), "of", length(unique(x$tt[x$ev == 1])), "\n")
wrep <- function(d, w, i, bt) if (i == 0) w else w * bt$Mp[match(paste(d$strata, d$psu, sep = ":"), bt$keys), i]

TIES <- "primary"   # "primary": Efron fit, Breslow baseline; "breslow": Breslow fit and baseline; "efron": Efron fit and baseline
cox1 <- function(X, y, w, strata = NULL) { k <- w > 0
  f <- survival::coxph.fit(X[k, , drop = FALSE], y[k], strata = if (is.null(strata)) NULL else strata[k], offset = NULL, init = NULL,
    control = ctl, weights = w[k], method = if (TIES == "breslow") "breslow" else "efron", rownames = NULL, resid = FALSE)
  b <- f$coefficients; names(b) <- colnames(X); b }
# weighted cumulative baseline hazard at time h for one group, from its members' own linear predictor
base_haz <- function(lp, tt, ev, w, h) { r <- w * exp(lp); o <- order(tt); ts <- tt[o]; es <- ev[o]; rs <- r[o]; ws <- w[o]
  cs <- rev(cumsum(rev(rs))); ut <- sort(unique(ts[es == 1 & ts <= h])); first <- match(ut, ts)
  dk <- es == 1 & ts <= h; wd <- tapply(ws[dk], ts[dk], sum)[as.character(ut)]
  if (TIES != "efron") return(sum(wd / cs[first]))
  nd <- tapply(rep(1, sum(dk)), ts[dk], sum)[as.character(ut)]; rd <- tapply(rs[dk], ts[dk], sum)[as.character(ut)]
  sum(vapply(seq_along(ut), function(j) { d <- nd[[j]]; sum((wd[[j]] / d) / (cs[first[j]] - (0:(d - 1)) / d * rd[[j]])) }, 0)) }
# standardised 10-year risk difference per 1,000; w: fitting weights (0 = not fitted); aw: averaging weights
rd3 <- function(d, w, base, f1, f0, aw) { R <- list()
  for (g in c(1, 0)) { k <- d$bw == g & w > 0; own <- base + ifelse(d$bw == 1, f1, f0)
    H <- base_haz(own[k], d$tt[k], d$ev[k], w[k], 120); R[[as.character(g)]] <- 1 - exp(-H * exp(base + if (g == 1) f1 else f0)) }
  dif <- R[["1"]] - R[["0"]]; kb <- d$bw == 1; kw <- d$bw == 0
  1000 * c(all = weighted.mean(dif, aw), black = weighted.mean(dif[kb], aw[kb]), white = weighted.mean(dif[kw], aw[kw])) }
shape_one <- function(d, w, s, Z, aw = w) { y <- Surv(d$tt, d$ev); X <- cbind(age = d$age, female = d$female); out <- c()
  bx <- function(b) drop(X %*% b[1:2])
  b <- cox1(X, y, w, d$bw); r <- rd3(d, w, bx(b), 0, 0, aw); out[paste0("m0.", names(r))] <- r
  b <- cox1(cbind(X, s = s), y, w, d$bw); f <- b[["s"]] * s; r <- rd3(d, w, bx(b), f, f, aw); out[paste0("CL.", names(r))] <- r
  b <- cox1(cbind(X, s = s, sB = s * d$bw), y, w, d$bw); r <- rd3(d, w, bx(b), (b[["s"]] + b[["sB"]]) * s, b[["s"]] * s, aw); out[paste0("SL.", names(r))] <- r
  b <- cox1(cbind(X, Z), y, w, d$bw); f <- drop(Z %*% b[colnames(Z)]); r <- rd3(d, w, bx(b), f, f, aw); out[paste0("CF.", names(r))] <- r
  ZB <- Z * d$bw; colnames(ZB) <- paste0(colnames(Z), "B"); b <- cox1(cbind(X, Z, ZB), y, w, d$bw); bw0 <- b[colnames(Z)]; bw1 <- bw0 + b[colnames(ZB)]
  r <- rd3(d, w, bx(b), drop(Z %*% bw1), drop(Z %*% bw0), aw); out[paste0("SF.", names(r))] <- r
  out }
summ <- function(R, analysis) { L <- list()
  for (st in c("all", "black", "white")) { g <- function(m) R[, paste0(m, ".", st)]
    for (m in c("m0", "CL", "SL", "CF", "SF")) L[[length(L) + 1]] <- ci(g(m), analysis = analysis, standard = st, quantity = m)
    L[[length(L) + 1]] <- ci(g("SL") - g("CL"), analysis = analysis, standard = st, quantity = "SL minus CL")
    L[[length(L) + 1]] <- ci(g("SF") - g("CF"), analysis = analysis, standard = st, quantity = "SF minus CF")
    L[[length(L) + 1]] <- ci(g("SL") - g("SF"), analysis = analysis, standard = st, quantity = "SL minus SF") }
  do.call(rbind, L) }

s <- rowSums(TPm(x)); fZ <- make_spec(SPEC, s, x, x$wexam); Z <- fZ(s); cat("specification", SPEC, "powers", attr(fZ, "powers"), "\n")

# ================================================================ 1. Tie handling
# check of the baseline functions against survival::survfit, common linear model, full weights
chk <- do.call(rbind, lapply(c("breslow", "efron"), function(tm) { TIES <<- tm
  f <- coxph(Surv(tt, ev) ~ age + female + s + strata(bw), data = cbind(x, s = s), weights = wexam, ties = tm)
  sf <- survfit(f, newdata = data.frame(age = 0, female = 0, s = 0)); sm <- summary(sf, times = 120, extend = TRUE)
  b <- coef(f); lp <- drop(cbind(x$age, x$female, s) %*% b)
  do.call(rbind, lapply(c(1, 0), function(g) { k <- x$bw == g
    data.frame(ties = tm, race = ifelse(g == 1, "Black", "White"), survfit_cumhaz = sm$cumhaz[grep(paste0("bw=", g), sm$strata)],
               this_program = base_haz(lp[k], x$tt[k], x$ev[k], x$wexam[k], 120)) })) }))
print(chk); wcsv(chk, "shape_ties_baseline_check.csv")

TIES <- "primary"; RP <- runB(function(i) shape_one(x, wrep(x, x$wexam, i, bt), s, Z), "ties: primary (Efron fit, Breslow baseline)")
TIES <- "breslow"; RB <- runB(function(i) shape_one(x, wrep(x, x$wexam, i, bt), s, Z), "ties: Breslow fit and baseline")
TIES <- "efron"; RE <- runB(function(i) shape_one(x, wrep(x, x$wexam, i, bt), s, Z), "ties: Efron fit and baseline")
TI <- rbind(summ(RP, "primary: Efron fit, Breslow baseline"), summ(RB, "Breslow fit and baseline"), summ(RE, "Efron fit and baseline"))
for (st in c("all", "black", "white")) { con <- function(R) R[, paste0("SL.", st)] - R[, paste0("SF.", st)]
  TI <- rbind(TI, ci(con(RB) - con(RP), analysis = "Breslow fit and baseline minus primary", standard = st, quantity = "SL minus SF"),
                  ci(con(RE) - con(RP), analysis = "Efron fit and baseline minus primary", standard = st, quantity = "SL minus SF")) }
wcsv(TI, "shape_ties.csv")
rep_out <- data.frame(replicate = 0:B, RP[, c(outer(c("m0", "CL", "SL", "CF", "SF"), c("all", "black", "white"), paste, sep = "."))], check.names = FALSE)
names(rep_out) <- c("replicate", gsub("\\.", "_", names(rep_out)[-1]))
wcsv(rep_out, "shape_primary_replicates.csv")

# ================================================================ 2. Fitting versus averaging, 2 x 2
keep <- as.numeric(s <= quantile(s, .99)); cat("top 1% removed:", sum(keep == 0), "(Black", sum(keep == 0 & x$bw == 1), ")\n")
R4 <- runB(function(i) { w <- wrep(x, x$wexam, i, bt); o <- c()
  for (cell in c("FT", "TT", "TF")) { fw <- if (substr(cell, 1, 1) == "F") w else w * keep; aw <- if (substr(cell, 2, 2) == "F") w else w * keep
    r <- shape_one(x, fw, s, Z, aw); o[paste0(cell, ".", names(r))] <- r }
  o }, "fit versus averaging")
FF <- RP; colnames(FF) <- paste0("FF.", colnames(FF)); R4 <- cbind(FF, R4)
lab <- c(FF = "fit full, average full (primary)", FT = "fit full, average without top 1%", TT = "fit without top 1%, average without top 1%",
         TF = "fit without top 1%, average full (extrapolation)")
FA <- list()
for (st in c("all", "black", "white")) { con <- function(cell) R4[, paste0(cell, ".SL.", st)] - R4[, paste0(cell, ".SF.", st)]
  for (cell in names(lab)) { FA[[length(FA) + 1]] <- ci(R4[, paste0(cell, ".SL.", st)], analysis = lab[[cell]], standard = st, quantity = "SL")
    FA[[length(FA) + 1]] <- ci(R4[, paste0(cell, ".SF.", st)], analysis = lab[[cell]], standard = st, quantity = "SF")
    FA[[length(FA) + 1]] <- ci(con(cell), analysis = lab[[cell]], standard = st, quantity = "SL minus SF") }
  FA[[length(FA) + 1]] <- ci(con("FF") - con("TF"), analysis = "fit effect (full minus trimmed fit), full averaging", standard = st, quantity = "SL minus SF")
  FA[[length(FA) + 1]] <- ci(con("FT") - con("TT"), analysis = "fit effect (full minus trimmed fit), trimmed averaging", standard = st, quantity = "SL minus SF")
  FA[[length(FA) + 1]] <- ci(con("FF") - con("FT"), analysis = "averaging effect (full minus trimmed averaging), full fit", standard = st, quantity = "SL minus SF")
  FA[[length(FA) + 1]] <- ci(con("TF") - con("TT"), analysis = "averaging effect (full minus trimmed averaging), trimmed fit", standard = st, quantity = "SL minus SF") }
FA <- do.call(rbind, FA); FA$n_removed <- sum(keep == 0); wcsv(FA, "shape_fit_vs_average.csv")

wcsv(data.frame(block = names(FAILED), failed_replicates = unname(FAILED), replicates = B), "shape_checks_failed_replicates.csv")
writeLines(capture.output(sessionInfo()), file.path(OUT, "shape_checks_sessioninfo.txt"))
cat("All done", format(Sys.time() - t_start), "\n")
```
