## Supplementary material for "How much of the Black–White mortality gap Phenotypic Age accounts for in race-specific linear Cox models depends on fewer than 100 adults with extreme scores": Analysis Code: shared_marker_shape_figure.R

```
# shared_marker_shape_figure.R | Supplementary code | 18 December 2026
# Fig. 1: a, standardised 10-year Black-White risk difference remaining after five Cox models, standardised to the whole
# sample and to Black adults, with the paired shape contrast (race-specific lines minus curves) with all adults and with the highest
# 0.1%, 0.5%, 1% and 2.5% of scores removed from fitting and averaging (diamonds); b, fitted log relative hazard of death by race over the Phenotypic Age marker score
# (race-specific flexible model, against the median score, solid with 95% bands) and the race-specific linear model's
# fitted lines through the same reference (dashed), with the score distribution by race beneath (median, interquartile
# range and 5th to 95th percentiles, with the 99th and 99.9th percentiles marked); the highest 1% of the pooled score is shaded.
# Reads shape_primary.csv, shape_curves.csv, shape_score_dist.csv and shape_series.csv (shared_marker_shape.R). Writes Fig1.pdf; TIFF (600 dpi)
# and PNG (300 dpi) are rendered from it with pdftoppm. Hyphens inside labels are set as \u00ad so the PDF device does not
# print them as minus signs.
library(ggplot2); library(grid)
pr <- read.csv("shape_primary.csv"); cu <- read.csv("shape_curves.csv"); sd <- read.csv("shape_score_dist.csv")
th <- theme_classic(base_size = 8) + theme(axis.text = element_text(size = 7, colour = "black"), legend.position = "bottom",
  legend.text = element_text(size = 7), legend.title = element_blank(), plot.title = element_text(size = 8, face = "bold"),
  plot.title.position = "plot", plot.margin = margin(6, 8, 4, 4))
lab <- c(m0 = "Age and sex only", CL = "Common linear", SL = "Race\u00adspecific linear", CF = "Common flexible", SF = "Race\u00adspecific flexible")
std <- c(all = "Whole sample", black = "Black adults")
A <- pr[pr$stat == "risk difference per 1,000" & pr$standard %in% names(std) & pr$model %in% names(lab), ]
A$model <- lab[A$model]
D <- pr[pr$stat == "paired contrast per 1,000" & pr$model == "SL minus SF" & pr$standard %in% names(std), ]
D$model <- "Paired shape contrast"
se <- read.csv("shape_series.csv")   # influence series, section 3 of shared_marker_shape.R
D2 <- se[se$quantity == "SL minus SF" & se$top_removed_pct > 0 & se$standard %in% names(std), ]
D2 <- data.frame(model = sprintf("Without highest %s%%", D2$top_removed_pct), standard = D2$standard, est = D2$est, lo = D2$lo, hi = D2$hi)
lv2 <- unique(D2$model)
A <- rbind(A[, c("model", "standard", "est", "lo", "hi")], D[, c("model", "standard", "est", "lo", "hi")], D2); A$kind <- ifelse(A$model %in% c(D$model[1], lv2), "contrast", "model")
A$model <- factor(A$model, levels = rev(c(lab, D$model[1], lv2))); A$standard <- factor(std[A$standard], levels = std)
pa <- ggplot(A, aes(est, model, colour = standard, shape = interaction(standard, kind))) + geom_vline(xintercept = 0, colour = "grey50") +
  geom_hline(yintercept = 5.5, colour = "grey80", linewidth = 0.3) +
  geom_errorbar(aes(xmin = lo, xmax = hi), width = 0, orientation = "y", position = position_dodge(width = 0.55)) +
  geom_point(size = 2, position = position_dodge(width = 0.55), fill = "white") +
  scale_colour_manual(values = c("Whole sample" = "black", "Black adults" = "grey45")) + scale_shape_manual(values = c("Whole sample.model" = 16, "Black adults.model" = 21, "Whole sample.contrast" = 18, "Black adults.contrast" = 23), guide = "none") + guides(colour = guide_legend(override.aes = list(shape = c(16, 21), fill = "white"))) +
  labs(x = "Standardised 10\u00adyear risk difference,\nBlack minus White (deaths per 1,000)", y = NULL, title = "a") + th
cu$race <- factor(cu$race, levels = c("Black", "White"))
med <- sd$score[sd$race == "knots" & sd$p == 0.5]; sl <- c(Black = pr$est[pr$stat == "SL.slopeB"], White = pr$est[pr$stat == "SL.slopeW"])
ln <- do.call(rbind, lapply(names(sl), function(g) data.frame(race = g, score = range(cu$score), est = sl[[g]] * (range(cu$score) - med))))
ln$race <- factor(ln$race, levels = c("Black", "White"))
en <- do.call(rbind, lapply(levels(cu$race), function(g) { z <- cu[cu$race == g, ]; z[which.max(z$score), ] }))
k99 <- sd$score[sd$race == "knots" & abs(sd$p - 0.99) < 1e-9]   # pooled 99th percentile: the highest 1% is shaded
pb <- ggplot(cu, aes(score, est, colour = race, fill = race)) +
  annotate("rect", xmin = k99, xmax = Inf, ymin = -Inf, ymax = Inf, fill = "grey92", colour = NA) +
  annotate("text", x = k99, y = Inf, label = " Highest 1%", hjust = 0, vjust = 1.5, size = 2.4, colour = "grey30") +
  geom_hline(yintercept = 0, colour = "grey50") +
  geom_ribbon(aes(ymin = lo, ymax = hi), alpha = 0.18, colour = NA) + geom_line(linewidth = 0.6) +
  geom_line(data = ln, linetype = "22", linewidth = 0.45) +
  geom_text(data = en, aes(label = race), hjust = 1, vjust = ifelse(en$race == "Black", 3.6, -1.2), size = 2.5, show.legend = FALSE) +
  scale_colour_manual(values = c(Black = "#c55a11", White = "#1f4e79")) + scale_fill_manual(values = c(Black = "#c55a11", White = "#1f4e79")) +
  labs(x = NULL, y = "Log relative hazard of death", title = "b") + th + theme(legend.position = "none")
d <- reshape(sd[sd$race != "knots", ], idvar = "race", timevar = "p", direction = "wide")
d$race <- factor(d$race, levels = c("Black", "White")); xr <- c(10 * floor(min(cu$score) / 10), max(cu$score))
pc <- ggplot(d, aes(y = race, colour = race)) + annotate("rect", xmin = k99, xmax = Inf, ymin = -Inf, ymax = Inf, fill = "grey92", colour = NA) +
  geom_segment(aes(x = score.0.05, xend = score.0.95, yend = race), linewidth = 0.4) +
  geom_segment(aes(x = score.0.25, xend = score.0.75, yend = race), linewidth = 2.2) +
  geom_point(aes(x = score.0.5), shape = 21, fill = "white", size = 1.6) +
  geom_point(aes(x = score.0.99), shape = 17, size = 1.4) +
  geom_point(data = d[d$score.0.999 <= xr[2], ], aes(x = score.0.999), shape = 4, size = 1.4, stroke = 0.6) +
  geom_segment(data = d[d$score.0.999 > xr[2], ], aes(x = xr[2] - 0.04 * diff(xr), xend = xr[2], yend = race, y = race), linewidth = 0.4,
               arrow = arrow(length = unit(0.06, "inches"), type = "closed")) +
  geom_text(data = d[d$score.0.999 > xr[2], ], aes(x = xr[2] - 0.05 * diff(xr), label = sprintf("99.9th: %.0f", score.0.999)), hjust = 1, vjust = -0.6, size = 2.2) +
  scale_colour_manual(values = c(Black = "#c55a11", White = "#1f4e79")) + coord_cartesian(xlim = xr) +
  labs(x = "Phenotypic Age marker score (years, without the age term)", y = NULL) + th + theme(legend.position = "none")
pdf("Fig1.pdf", width = 174 / 25.4, height = 92 / 25.4, family = "Helvetica", encoding = "WinAnsi.enc", compress = TRUE)
grid.newpage(); pushViewport(viewport(layout = grid.layout(2, 2, widths = unit(c(0.52, 0.48), "npc"), heights = unit(c(0.74, 0.26), "npc"))))
print(pa, vp = viewport(layout.pos.row = 1:2, layout.pos.col = 1))
gb <- ggplotGrob(pb + scale_x_continuous(limits = xr, expand = expansion(mult = 0.02))); gc <- ggplotGrob(pc + scale_x_continuous(expand = expansion(mult = 0.02)))
wd <- unit.pmax(gb$widths, gc$widths); gb$widths <- wd; gc$widths <- wd   # same panel width and left edge, so the score axes align
pushViewport(viewport(layout.pos.row = 1, layout.pos.col = 2)); grid.draw(gb); popViewport()
pushViewport(viewport(layout.pos.row = 2, layout.pos.col = 2)); grid.draw(gc); popViewport()
dev.off()
print(A[, c("model", "standard", "est", "lo", "hi")], digits = 3)
cat("Fig. 1 written\n")
```
