## Supplementary material for "How much of the Black–White mortality gap Phenotypic Age accounts for in race-specific linear Cox models depends on fewer than 100 adults with extreme scores": Analysis Code: shared_marker_spec.R

```
# shared_marker_spec.R | Supplementary code | 18 December 2026
# Flexible score functions for the shape analyses, sourced by shared_marker_shape.R, shared_marker_shape_checks.R and
# shared_marker_tail_clocks.R. make_spec(spec, s_train, d, w, tt, ev) returns a function that maps any score vector to its
# basis, with every parameter (knots, transform, fractional polynomial powers) set from the training scores.
#   S4 (primary): second-degree fractional polynomial of u, powers from {-2, -1, -0.5, 0, 0.5, 1, 2, 3} chosen by the
#      partial likelihood of the common-curve Cox model (age, sex, a baseline hazard for each race), repeated powers
#      entering as u^p and u^p log u. u = (score - origin) / scale, origin 0 for positive scores (otherwise just below
#      the training minimum), scale a power of 10, so u = score / 100 for the Phenotypic Age marker score. With powers given,
#      the selection is skipped (the primary analysis fixes the powers chosen in the primary population for every
#      analysis of the same score in its subsamples).
#   S0: restricted cubic spline, knots at the 1st, 25th, 50th, 75th, 95th and 99th unweighted percentiles.
#   S1: S0 plus a knot at the 99.5th percentile.   S2: S0 knot rule on log(score - training minimum + 1).
#   S3: S0 knot rule on normal scores of the training ranks.
rcs_basis <- function(s, kn) { k <- length(kn); sc <- (kn[k] - kn[1])^2; p3 <- function(u) pmax(u, 0)^3
  N <- matrix(sapply(1:(k - 2), function(j) (p3(s - kn[j]) - p3(s - kn[k - 1]) * (kn[k] - kn[j]) / (kn[k] - kn[k - 1]) +
                                       p3(s - kn[k]) * (kn[k - 1] - kn[j]) / (kn[k] - kn[k - 1])) / sc), nrow = length(s))
  Z <- cbind(s, N); colnames(Z) <- paste0("z", 0:(k - 2)); Z }
KQ <- c(.01, .25, .50, .75, .95, .99)
FPP <- c(-2, -1, -.5, 0, .5, 1, 2, 3)
fpt <- function(u, p) if (p == 0) log(u) else u^p
fp_scale <- function(s_tr) { o <- if (min(s_tr) > 0) 0 else min(s_tr) - 0.01 * diff(range(s_tr)); list(o = o, sc = 10^floor(log10(max(s_tr - o)))) }
fp2_basis <- function(s, pw, fs) { u <- pmax((s - fs$o) / fs$sc, 1e-6); a <- fpt(u, pw[1])
  b <- if (pw[2] == pw[1]) fpt(u, pw[2]) * log(u) else fpt(u, pw[2]); cbind(z0 = a, z1 = b) }
fp2_select <- function(s, d, w, tt, ev) { fs <- fp_scale(s); y <- Surv(tt, ev); X <- cbind(age = d$age, female = d$female); k <- w > 0; best <- NULL
  for (i in seq_along(FPP)) for (j in i:length(FPP)) { pw <- FPP[c(i, j)]; M <- cbind(X, fp2_basis(s, pw, fs))
    ll <- tryCatch(survival::coxph.fit(M[k, , drop = FALSE], y[k], strata = d$bw[k], offset = NULL, init = NULL, control = coxph.control(iter.max = 100),
                     weights = w[k], method = "efron", rownames = NULL, resid = FALSE)$loglik[2], error = function(e) -Inf)
    if (is.finite(ll) && (is.null(best) || ll > best$ll)) best <- list(pw = pw, ll = ll) }
  list(pw = best$pw, fs = fs) }
make_spec <- function(spec, s_tr, d = NULL, w = NULL, tt = d$tt, ev = d$ev, powers = NULL) {
  if (spec == "S0") { kn <- unname(quantile(s_tr, KQ)); return(function(s) rcs_basis(s, kn)) }
  if (spec == "S1") { kn <- unname(quantile(s_tr, c(KQ, .995))); return(function(s) rcs_basis(s, kn)) }
  if (spec == "S2") { m <- min(s_tr); tf <- function(s) log(pmax(s - m, 0) + 1); kn <- unname(quantile(tf(s_tr), KQ)); return(function(s) rcs_basis(tf(s), kn)) }
  if (spec == "S3") { srt <- sort(s_tr); n <- length(srt)
    tf <- function(s) qnorm((pmin(pmax(findInterval(s, srt), 1), n) - 0.5) / n)
    kn <- unname(quantile(tf(s_tr), KQ)); return(function(s) rcs_basis(tf(s), kn)) }
  if (spec == "S4") { sel <- if (is.null(powers)) fp2_select(s_tr, d, w, tt, ev) else list(pw = powers, fs = fp_scale(s_tr)); f <- function(s) fp2_basis(s, sel$pw, sel$fs); attr(f, "powers") <- sel$pw; return(f) }
  stop("unknown specification") }
SPEC_LABEL <- c(S0 = "restricted cubic spline, 6 knots", S1 = "restricted cubic spline, 7 knots (extra knot at the 99.5th percentile)",
  S2 = "restricted cubic spline on the log score", S3 = "restricted cubic spline on the rank-normal score", S4 = "fractional polynomial, degree 2")
```
