## Supplementary material for "How much of the Black–White mortality gap Phenotypic Age accounts for in race-specific linear Cox models depends on fewer than 100 adults with extreme scores": Analysis Code: shared_marker_table1.R

```
# shared_marker_table1.R | Supplementary code | 18 December 2026
# Eligibility, missingness and Table 1 for the primary population: non-Hispanic Black and White adults aged 20 years or
# over, not recorded as pregnant, NHANES 1999-2010, examined (positive examination weight), with all nine Phenotypic Age markers and
# NCHS 2019 public-use mortality linkage. Sources shared_marker_data.R. No bootstrap; runs in about a minute.
# Outputs in SM_OUT:
#   bw_flow_missingness.csv     eligibility flow by race, marker and covariate missingness by race (Supplementary Table A1)
#   bw_table1.csv               Table 1 by race (examination-weighted means, percentages and medians)
#   bw_dxa_flow.csv             DXA analytic sample by race (Supplementary Table A2)
#   bw_followup.csv             early censoring and age top codes by race
SCR <- Sys.getenv("SM_SCRIPTS", ".")
source(file.path(SCR, "shared_marker_data.R"))

# ---------------------------------------------------------------- 1. Flow and missingness by race
f0 <- base & ALL$early & bwr; f1 <- f0 & pos(ALL$wexam); f2 <- f1 & full9; f3 <- f2 & mortok
byr <- function(k) c(black = sum(k & ALL$bw %in% 1), white = sum(k & ALL$bw %in% 0), all = sum(k))
flow <- data.frame(section = "flow", item = c("Black or White, aged 20 or over, not pregnant, interviewed 1999-2010", "examined (positive examination weight)",
  "all nine Phenotypic Age markers", "eligible for mortality linkage (primary population)"), rbind(byr(f0), byr(f1), byr(f2), byr(f3)), row.names = NULL)
mpct <- function(v, k) c(black = 100 * mean(is.na(v[k & ALL$bw %in% 1])), white = 100 * mean(is.na(v[k & ALL$bw %in% 0])), all = 100 * mean(is.na(v[k])))
miss <- data.frame(section = "missing among examined (%)", item = c(MK, "any of the nine"),
  rbind(do.call(rbind, lapply(MK, function(m) mpct(ALL[[m]], f1))), mpct(ifelse(full9, 1, NA), f1)), row.names = NULL)
miss2 <- data.frame(section = "not mortality-eligible among complete (%)", item = "mortality linkage", rbind(mpct(ifelse(mortok, 1, NA), f2)), row.names = NULL)
miss3 <- data.frame(section = "missing in primary population (%)", item = c("education","income-to-poverty ratio","smoking status","body mass index"),
  rbind(mpct(ALL$educ, f3), mpct(ALL$pir, f3), mpct(ALL$smk, f3), mpct(ALL$bmi, f3)), row.names = NULL)
wcsv(rbind(flow, miss, miss2, miss3), "bw_flow_missingness.csv")

# ---------------------------------------------------------------- 2. Table 1 by race, primary population
x <- ALL[S$exam_9910_mort, ]; x$tt[x$tt <= 0] <- 0.5   # four participants with zero months of follow-up
x$pheno <- pheno(x)
# eGFR (2021 creatinine equation) from creatinine recalibrated as NCHS recommends: 1999-2000 standard = 1.013 x + 0.147 mg/dL,
# 2005-2006 standard = 0.978 x - 0.016 mg/dL (other cycles as released). Phenotypic Age itself uses creatinine as released.
xc_ <- x; crm <- x$creat / 88.4
crm <- ifelse(x$cycle == "1999-2000", 1.013 * crm + 0.147, ifelse(x$cycle == "2005-2006", 0.978 * crm - 0.016, crm)); xc_$creat <- 88.4 * crm
x$egfr <- egfr(xc_)
wm <- function(v, w) { k <- !is.na(v); sum(v[k] * w[k]) / sum(w[k]) }
t1row <- function(label, f) data.frame(characteristic = label, black = f(x[x$bw == 1, ]), white = f(x[x$bw == 0, ]))
t1 <- rbind(
  t1row("Participants, No.", nrow), t1row("Deaths within 10 years, No.", function(d) sum(d$ev)),
  t1row("Follow-up, months, median", function(d) median(d$tt)),
  t1row("Age, years, mean", function(d) wm(d$age, d$wexam)), t1row("Women, %", function(d) 100 * wm(d$female, d$wexam)),
  t1row("Examined 1999-2002, %", function(d) 100 * wm(d$cycle %in% CY$cycle[1:2], d$wexam)),
  t1row("Examined 2003-2006, %", function(d) 100 * wm(d$cycle %in% CY$cycle[3:4], d$wexam)),
  t1row("Examined 2007-2010, %", function(d) 100 * wm(d$cycle %in% CY$cycle[5:6], d$wexam)),
  t1row("College degree, %", function(d) 100 * wm(as.numeric(d$educ == 5), d$wexam)),
  t1row("Income below poverty line, %", function(d) 100 * wm(as.numeric(d$pir < 1), d$wexam)),
  t1row("Current smoking, %", function(d) 100 * wm(as.numeric(d$smk == "current"), d$wexam)),
  t1row("Body mass index, mean", function(d) wm(d$bmi, d$wexam)),
  t1row("Diagnosed diabetes, %", function(d) 100 * wm(ifelse(d$diq010 %in% 1:2, as.numeric(d$diq010 == 1), NA), d$wexam)),
  t1row("eGFR below 60 mL/min/1.73 m2, %", function(d) 100 * wm(as.numeric(d$egfr < 60), d$wexam)),
  t1row("Anaemia, %", function(d) 100 * wm(as.numeric((d$sex == 1 & d$hgb < 13) | (d$sex == 2 & d$hgb < 12)), d$wexam)),
  t1row("Albumin, g/L, mean", function(d) wm(d$albumin, d$wexam)), t1row("Creatinine, umol/L, mean", function(d) wm(d$creat, d$wexam)),
  t1row("Glucose, mmol/L, mean", function(d) wm(d$glucose, d$wexam)), t1row("C-reactive protein, mg/dL, median", function(d) wq(d$crp, d$wexam, .5)),
  t1row("Lymphocytes, %, mean", function(d) wm(d$lymph, d$wexam)), t1row("Mean cell volume, fL, mean", function(d) wm(d$mcv, d$wexam)),
  t1row("Red cell distribution width, %, mean", function(d) wm(d$rdw, d$wexam)), t1row("Alkaline phosphatase, U/L, mean", function(d) wm(d$alp, d$wexam)),
  t1row("White cell count, 10^3/uL, mean", function(d) wm(d$wbc, d$wexam)),
  t1row("Phenotypic Age, years, mean", function(d) wm(d$pheno, d$wexam)), t1row("Phenotypic Age minus age, years, mean", function(d) wm(d$pheno - d$age, d$wexam)))
wcsv(t1, "bw_table1.csv")
# follow-up: adults censored before 10 years without a recorded death, by race and cycle; age top codes
cz <- x$ev == 0 & x$tt < 120
wcsv(data.frame(item = c("censored before 120 months without a recorded death", "of whom examined in 2009-2010", "aged at the top code (85 in 1999-2006, 80 in 2007-2010)"),
  black = c(sum(cz & x$bw == 1), sum(cz & x$bw == 1 & x$cycle == "2009-2010"), sum(x$bw == 1 & ((x$age >= 85 & x$cycle %in% CY$cycle[1:4]) | (x$age >= 80 & x$cycle %in% CY$cycle[5:6])))),
  white = c(sum(cz & x$bw == 0), sum(cz & x$bw == 0 & x$cycle == "2009-2010"), sum(x$bw == 0 & ((x$age >= 85 & x$cycle %in% CY$cycle[1:4]) | (x$age >= 80 & x$cycle %in% CY$cycle[5:6]))))), "bw_followup.csv")
# ---------------------------------------------------------------- 3. DXA analytic sample (Supplementary Table A2)
bmx <- do.call(rbind, lapply(1:4, function(i) { m <- rx(paste0("BMX", CY$sfx[i])); data.frame(SEQN = m$SEQN, ht = pick(m, "BMXHT"), wt = pick(m, "BMXWT")) }))
dxa <- do.call(rbind, lapply(c("dxx","dxx_b","dxx_c","dxx_d"), function(f) { d <- rx(f)
  data.frame(SEQN = d$SEQN, imp = d[["_MULT_"]], alm = (d$DXDLALE + d$DXDRALE + d$DXDLLLE + d$DXDRLLE) / 1000, tlm = d$DXDTOLE / 1000) }))
xp <- merge(ALL[S$exam_9910_mort, c("SEQN", "bw")], bmx, by = "SEQN", all.x = TRUE)
xd <- merge(xp, dxa, by = "SEQN"); rec <- xd[xd$imp == 1, ]
xd <- xd[!is.na(xd$alm) & !is.na(xd$tlm) & !is.na(xd$ht) & !is.na(xd$wt), ]
ids <- Reduce(intersect, lapply(1:5, function(m) xd$SEQN[xd$imp == m])); an <- xd[xd$imp == 1 & xd$SEQN %in% ids, ]
wcsv(data.frame(step = c("with DXA record", "with height, weight and DXA lean mass in all five imputations"),
  black = c(sum(rec$bw == 1), sum(an$bw == 1)), white = c(sum(rec$bw == 0), sum(an$bw == 0)), all = c(nrow(rec), nrow(an))), "bw_dxa_flow.csv")
writeLines(capture.output(sessionInfo()), file.path(OUT, "table1_sessioninfo.txt"))
```
