## Supplementary material for "How much of the Black–White mortality gap Phenotypic Age accounts for in race-specific linear Cox models depends on fewer than 100 adults with extreme scores": Analysis Code: shared_marker_tail_clocks.R

```
# shared_marker_tail_clocks.R | Supplementary code | 18 December 2026
# Sources shared_marker_data.R. Same primary population, paired survey bootstrap (same seed, so replicate i matches
# shared_marker_shape.R and shared_marker_shape_checks.R), tie rule and standardisation as the primary analysis.
#   1. Flexible specifications S0 to S4 (shared_marker_spec.R), compared on leave-one-cycle-out prediction in 1999-2008
#      (knots, transforms and powers chosen within the training cycles) and on withheld-cycle calibration above the
#      99th and 99.5th percentiles. The specification with the lowest held-out log loss (S4) is the primary one.
#   2. For each specification in 1999-2010: the five models and the paired shape contrast, with the highest 1% of scores
#      (unweighted 99th percentile) kept or removed from fitting and averaging, and the race-specific linear slopes.
#   3. Same-cohort clocks: eight-marker Klemera-Doubal age (weights in kdm_parameters.csv, trained in NHANES III aged
#      30-75, reproduced by shared_marker_g6.R) and homeostatic dysregulation (log Mahalanobis distance from a NHANES III
#      reference aged 20-30, not pregnant, every marker in its clinical reference range), projected onto the 1999-2010
#      primary population with all eight markers. The Phenotypic Age marker score, the Klemera-Doubal marker sum and log
#      homeostatic dysregulation each go through the same fixed procedure in the same adults.
#   4. The age-inclusive Phenotypic Age with the primary specification, with and without its highest 1%.
# Outputs in SM_OUT: tail_prediction.csv, tail_calibration.csv, tail_specs.csv, tail_fp_powers.csv, clocks_samecohort.csv,
# clocks_distribution.csv, hd_reference.csv, top1_composition_union.csv, agein_top1.csv (part 4), tail_clocks_failed_replicates.csv,
# tail_clocks_sessioninfo.txt
SCR <- Sys.getenv("SM_SCRIPTS", ".")
source(file.path(SCR, "shared_marker_data.R")); source(file.path(SCR, "shared_marker_spec.R"))
B <- as.integer(Sys.getenv("SM_B_SHAPE", "2000")); t_start <- Sys.time()
qlo <- function(v) unname(quantile(v, .025, na.rm = TRUE)); qhi <- function(v) unname(quantile(v, .975, na.rm = TRUE))
ci <- function(v, ...) data.frame(..., est = v[1], lo = qlo(v[-1]), hi = qhi(v[-1]), row.names = NULL)
FAILED <- c()
runB <- function(f, label) {
  L <- mclapply(0:B, function(i) tryCatch(f(i), error = function(e) NULL), mc.cores = CORES, mc.preschedule = TRUE)
  ok <- vapply(L, function(v) is.numeric(v), logical(1)); stopifnot(ok[1]); nm <- names(L[[1]])
  R <- t(vapply(seq_along(L), function(j) if (ok[j]) unname(L[[j]][nm]) else rep(NA_real_, length(nm)), numeric(length(nm)))); colnames(R) <- nm
  FAILED[label] <<- sum(!ok); cat("replicates failed:", label, sum(!ok), "of", B, format(Sys.time() - t_start), "\n"); R }
x <- ALL[S$exam_9910_mort, ]; x$tt[x$tt <= 0] <- 0.5
bt <- psu_boot(x$strata, x$psu, B, 20261217); stopifnot(!anyNA(bt$Mp))
wrep <- function(d, w, i, bt) if (i == 0) w else w * bt$Mp[match(paste(d$strata, d$psu, sep = ":"), bt$keys), i]
cox1 <- function(X, y, w, strata = NULL) { k <- w > 0
  f <- survival::coxph.fit(X[k, , drop = FALSE], y[k], strata = if (is.null(strata)) NULL else strata[k], offset = NULL, init = NULL,
    control = ctl, weights = w[k], method = "efron", rownames = NULL, resid = FALSE)
  b <- f$coefficients; names(b) <- colnames(X); attr(b, "loglik") <- f$loglik[2]; b }
base_haz <- function(lp, tt, ev, w, h) { r <- w * exp(lp); o <- order(tt); ts <- tt[o]; es <- ev[o]; rs <- r[o]; ws <- w[o]
  cs <- rev(cumsum(rev(rs))); ut <- sort(unique(ts[es == 1 & ts <= h])); first <- match(ut, ts)
  dk <- es == 1 & ts <= h; wd <- tapply(ws[dk], ts[dk], sum)[as.character(ut)]; sum(wd / cs[first]) }
rd3 <- function(d, w, base, f1, f0, aw) { R <- list()
  for (g in c(1, 0)) { k <- d$bw == g & w > 0; own <- base + ifelse(d$bw == 1, f1, f0)
    H <- base_haz(own[k], d$tt[k], d$ev[k], w[k], 120); R[[as.character(g)]] <- 1 - exp(-H * exp(base + if (g == 1) f1 else f0)) }
  dif <- R[["1"]] - R[["0"]]; kb <- d$bw == 1; kw <- d$bw == 0
  1000 * c(all = weighted.mean(dif, aw), black = weighted.mean(dif[kb], aw[kb]), white = weighted.mean(dif[kw], aw[kw])) }
shape_one <- function(d, w, s, Z, aw = w) { y <- Surv(d$tt, d$ev); X <- cbind(age = d$age, female = d$female); out <- c()
  bx <- function(b) drop(X %*% b[1:2])
  b <- cox1(X, y, w, d$bw); r <- rd3(d, w, bx(b), 0, 0, aw); out[paste0("m0.", names(r))] <- r
  b <- cox1(cbind(X, s = s), y, w, d$bw); f <- b[["s"]] * s; r <- rd3(d, w, bx(b), f, f, aw); out[paste0("CL.", names(r))] <- r
  b <- cox1(cbind(X, s = s, sB = s * d$bw), y, w, d$bw); r <- rd3(d, w, bx(b), (b[["s"]] + b[["sB"]]) * s, b[["s"]] * s, aw); out[paste0("SL.", names(r))] <- r
  out["SL.slopeB"] <- b[["s"]] + b[["sB"]]; out["SL.slopeW"] <- b[["s"]]; out["SL.inter"] <- b[["sB"]]
  b <- cox1(cbind(X, Z), y, w, d$bw); f <- drop(Z %*% b[colnames(Z)]); r <- rd3(d, w, bx(b), f, f, aw); out[paste0("CF.", names(r))] <- r
  ZB <- Z * d$bw; colnames(ZB) <- paste0(colnames(Z), "B"); b <- cox1(cbind(X, Z, ZB), y, w, d$bw); bw0 <- b[colnames(Z)]; bw1 <- bw0 + b[colnames(ZB)]
  r <- rd3(d, w, bx(b), drop(Z %*% bw1), drop(Z %*% bw0), aw); out[paste0("SF.", names(r))] <- r
  out[paste0("SF.bI.", colnames(Z))] <- b[colnames(ZB)]
  out }
wald <- function(R, cols) { est <- R[1, cols]; V <- cov(R[-1, cols, drop = FALSE], use = "complete.obs")
  X2 <- tryCatch(drop(t(est) %*% solve(V, est)), error = function(e) NA_real_); c(chisq = X2, df = length(cols), p = pchisq(X2, length(cols), lower.tail = FALSE)) }

SPECS <- c("S0", "S1", "S2", "S3", "S4")
LAB <- SPEC_LABEL

s <- rowSums(TPm(x)); up_knot <- unname(quantile(s, .99))
PARTS <- strsplit(Sys.getenv("SM_PARTS", "1,2,3,4"), ",")[[1]]
if ("1" %in% PARTS) {
# ================================================================ 1. leave-one-cycle-out prediction, 1999-2008
x8 <- x[x$cycle %in% CY$cycle[1:5], ]; s8 <- rowSums(TPm(x8)); y8 <- x8$ev
pred <- matrix(NA, nrow(x8), 2 * length(SPECS) + 2, dimnames = list(NULL, c("CL", "SL", paste0(rep(c("CF.", "SF."), length(SPECS)), rep(SPECS, each = 2)))))
FPW <- list()
for (cyc in CY$cycle[1:5]) { tr <- x8$cycle != cyc; te <- !tr; d <- x8[tr, ]; str <- s8[tr]
  X <- cbind(age = d$age, female = d$female); Xe <- cbind(age = x8$age[te], female = x8$female[te]); y <- Surv(d$tt, d$ev); w <- d$wexam
  fit <- function(M, Me, inter) { MM <- if (inter) cbind(M, M * d$bw) else M; b <- cox1(cbind(X, MM), y, w, d$bw); nb <- ncol(M)
    bW <- b[3:(2 + nb)]; bB <- if (inter) bW + b[(3 + nb):(2 + 2 * nb)] else bW
    own <- drop(X %*% b[1:2]) + ifelse(d$bw == 1, drop(M %*% bB), drop(M %*% bW)); p <- numeric(sum(te))
    for (g in c(1, 0)) { k <- d$bw == g; H <- base_haz(own[k], d$tt[k], d$ev[k], w[k], 120); ke <- x8$bw[te] == g
      p[ke] <- 1 - exp(-H * exp(drop(Xe[ke, , drop = FALSE] %*% b[1:2]) + drop(Me[ke, , drop = FALSE] %*% (if (g == 1) bB else bW)))) }
    p }
  pred[te, "CL"] <- fit(cbind(s = str), cbind(s = s8[te]), FALSE); pred[te, "SL"] <- fit(cbind(s = str), cbind(s = s8[te]), TRUE)
  for (sp in SPECS) { f <- make_spec(sp, str, d, w); if (sp == "S4") FPW[[cyc]] <- attr(f, "powers")
    pred[te, paste0("CF.", sp)] <- fit(f(str), f(s8[te]), FALSE); pred[te, paste0("SF.", sp)] <- fit(f(str), f(s8[te]), TRUE) } }
wcsv(data.frame(held_out = names(FPW), power1 = sapply(FPW, `[`, 1), power2 = sapply(FPW, `[`, 2)), "tail_fp_powers.csv")
pc8 <- pmin(pmax(pred, 1e-6), 1 - 1e-6); LL <- -(y8 * log(pc8) + (1 - y8) * log(1 - pc8)); BR <- (y8 - pred)^2
PR <- runB(function(i) { w <- wrep(x8, x8$wexam, i, bt); o <- c()
  for (m in colnames(pred)) { o[paste0("logloss.", m)] <- weighted.mean(LL[, m], w); o[paste0("brier.", m)] <- weighted.mean(BR[, m], w) }
  o }, "tail prediction 1999-2008")
TP <- list()
for (m in colnames(pred)) for (sc in c("logloss", "brier")) TP[[length(TP) + 1]] <- ci(1000 * PR[, paste0(sc, ".", m)], model = m, quantity = paste(sc, "x 1000"))
for (sp in SPECS[-1]) for (sc in c("logloss", "brier")) TP[[length(TP) + 1]] <- ci(1000 * (PR[, paste0(sc, ".SF.", sp)] - PR[, paste0(sc, ".SF.S0")]), model = paste0("SF.", sp, " minus SF.S0"), quantity = paste(sc, "x 1000"))
for (sp in SPECS) for (sc in c("logloss", "brier")) TP[[length(TP) + 1]] <- ci(1000 * (PR[, paste0(sc, ".SF.", sp)] - PR[, paste0(sc, ".SL")]), model = paste0("SF.", sp, " minus SL"), quantity = paste(sc, "x 1000"))
for (sp in SPECS) for (sc in c("logloss", "brier")) TP[[length(TP) + 1]] <- ci(1000 * (PR[, paste0(sc, ".SF.", sp)] - PR[, paste0(sc, ".CF.", sp)]), model = paste0("SF.", sp, " minus CF.", sp), quantity = paste(sc, "x 1000"))
cycs <- do.call(rbind, lapply(CY$cycle[1:5], function(cc) { k <- x8$cycle == cc
  data.frame(model = colnames(pred), quantity = paste("logloss x 1000, held out", cc), est = 1000 * sapply(colnames(pred), function(m) weighted.mean(LL[k, m], x8$wexam[k])), lo = NA, hi = NA) }))
TP <- rbind(do.call(rbind, TP), cycs); TP$n <- nrow(x8); TP$deaths <- sum(y8); wcsv(TP, "tail_prediction.csv")
# withheld-cycle calibration above the primary upper knot (99th percentile of the 1999-2010 score) and in the top 0.5%
cal <- do.call(rbind, lapply(list(c(.99, up_knot), c(.995, unname(quantile(s, .995)))), function(q) do.call(rbind, lapply(c(1, 0), function(g) {
  k <- x8$bw == g & s8 > q[2]; w <- x8$wexam[k]
  data.frame(above_percentile = q[1], threshold = q[2], race = ifelse(g == 1, "Black", "White"), n = sum(k), deaths = sum(y8[k]), model = c("observed", colnames(pred)),
             per_1000 = 1000 * c(weighted.mean(y8[k], w), sapply(colnames(pred), function(m) weighted.mean(pred[k, m], w)))) }))))
wcsv(cal, "tail_calibration.csv")
}

# ================================================================ 2. each specification in 1999-2010, full and without the top 1%
keep <- as.numeric(s <= quantile(s, .99))
if ("2" %in% PARTS) {
BAS <- lapply(SPECS, function(sp) make_spec(sp, s, x, x$wexam)(s)); names(BAS) <- SPECS
fp_full <- attr(make_spec("S4", s, x, x$wexam), "powers"); cat("FP2 powers, full sample:", fp_full, "\n")
RS <- runB(function(i) { w <- wrep(x, x$wexam, i, bt); o <- c()
  for (sp in SPECS) { r <- shape_one(x, w, s, BAS[[sp]]); o[paste0(sp, ".full.", names(r))] <- r
    r <- shape_one(x, w * keep, s, BAS[[sp]], w * keep); o[paste0(sp, ".trim.", names(r))] <- r }
  o }, "tail specifications 1999-2010")
TS <- list(); add <- function(z) TS[[length(TS) + 1]] <<- z
for (sp in SPECS) for (fit in c("full", "trim")) { g <- function(q) RS[, paste0(sp, ".", fit, ".", q)]
  for (st in c("all", "black", "white")) {
    for (m in c("m0", "CL", "SL", "CF", "SF")) add(ci(g(paste0(m, ".", st)), spec = sp, label = LAB[[sp]], fit = fit, standard = st, quantity = m))
    for (m in c("SL", "SF")) add(ci(100 * (g(paste0("m0.", st)) - g(paste0(m, ".", st))) / g(paste0("m0.", st)), spec = sp, label = LAB[[sp]], fit = fit, standard = st, quantity = paste(m, "removed, %")))
    add(ci(g(paste0("SL.", st)) - g(paste0("SF.", st)), spec = sp, label = LAB[[sp]], fit = fit, standard = st, quantity = "SL minus SF"))
    add(ci(g(paste0("SF.", st)) - g(paste0("CF.", st)), spec = sp, label = LAB[[sp]], fit = fit, standard = st, quantity = "SF minus CF")) }
  for (q in c("SL.slopeB", "SL.slopeW", "SL.inter")) add(ci(g(q), spec = sp, label = LAB[[sp]], fit = fit, standard = "", quantity = q))
  wt <- wald(RS, grep(paste0("^", sp, "\\.", fit, "\\.SF\\.bI\\."), colnames(RS), value = TRUE))
  add(data.frame(spec = sp, label = LAB[[sp]], fit = fit, standard = "", quantity = "Wald equal flexible curves: chisq, df, P", est = wt[["chisq"]], lo = wt[["df"]], hi = wt[["p"]]))
  wl <- wald(RS, paste0(sp, ".", fit, ".SL.inter"))
  add(data.frame(spec = sp, label = LAB[[sp]], fit = fit, standard = "", quantity = "Wald equal linear slopes: chisq, df, P", est = wl[["chisq"]], lo = wl[["df"]], hi = wl[["p"]])) }
for (sp in SPECS) for (st in c("all", "black", "white")) { g <- function(fit, m) RS[, paste0(sp, ".", fit, ".", m, ".", st)]
  add(ci((g("full", "SL") - g("full", "SF")) - (g("trim", "SL") - g("trim", "SF")), spec = sp, label = LAB[[sp]], fit = "full minus trim", standard = st, quantity = "SL minus SF"))
  if (sp != "S0") add(ci((g("full", "SL") - g("full", "SF")) - (RS[, paste0("S0.full.SL.", st)] - RS[, paste0("S0.full.SF.", st)]), spec = sp, label = LAB[[sp]], fit = "full, minus S0", standard = st, quantity = "SL minus SF")) }
add(ci(RS[, "S0.full.SL.inter"] - RS[, "S0.trim.SL.inter"], spec = "S0", label = LAB[["S0"]], fit = "full minus trim", standard = "", quantity = "SL.inter"))
TS <- do.call(rbind, TS); TS$fp_powers <- paste(fp_full, collapse = ", "); TS$n_removed <- sum(keep == 0); wcsv(TS, "tail_specs.csv")

# top 1%: kidney-failure-range eGFR or red cell distribution width of 15% or more (eGFR as in shared_marker_shape.R)
xc_ <- x; crm <- x$creat / 88.4; crm <- ifelse(x$cycle == "1999-2000", 1.013 * crm + 0.147, ifelse(x$cycle == "2005-2006", 0.978 * crm - 0.016, crm)); xc_$creat <- 88.4 * crm
eg <- egfr(xc_); top <- keep == 0
wcsv(data.frame(group = "highest 1%", n = sum(top), black = sum(top & x$bw == 1), deaths = sum(x$ev[top]), egfr_below_15 = sum(top & eg < 15), rdw_15_or_more = sum(top & x$rdw >= 15),
  either = sum(top & (eg < 15 | x$rdw >= 15)), neither = sum(top & !(eg < 15 | x$rdw >= 15)), egfr_below_15_all = sum(eg < 15),
  pct_black_weighted = 100 * sum(x$wexam[x$bw == 1 & top]) / sum(x$wexam[x$bw == 1]), pct_white_weighted = 100 * sum(x$wexam[x$bw == 0 & top]) / sum(x$wexam[x$bw == 0]),
  n_black_all = sum(x$bw == 1), n_white_all = sum(x$bw == 0)), "top1_composition_union.csv")
}
if ("3" %in% PARTS) {

# ================================================================ 3. same-cohort clocks
sas_pos <- function(f) { L <- gsub("\r", "", readLines(file.path(DD, f), warn = FALSE)); L <- L[(grep("^\\s*INPUT", L)[1] + 1):length(L)]
  m <- regmatches(L, regexec("^\\s+([A-Z0-9_]+)\\s+([0-9]+)(-([0-9]+))?\\s*$", L)); m <- m[lengths(m) > 0]
  d <- do.call(rbind, lapply(m, function(z) data.frame(v = z[2], a = as.integer(z[3]), b = ifelse(z[5] == "", as.integer(z[3]), as.integer(z[5])))))
  d[!duplicated(d$v), ] }
rdat <- function(f, sasf, vars) { P <- sas_pos(sasf); P <- P[match(vars, P$v), ]; stopifnot(!anyNA(P$a))
  L <- readLines(file.path(DD, f)); z <- as.data.frame(lapply(seq_len(nrow(P)), function(i) suppressWarnings(as.numeric(substr(L, P$a[i], P$b[i])))))
  names(z) <- vars; z }
nh <- function(v, cut) ifelse(v >= cut, NA, v)
lab3 <- rdat("lab.dat", "lab.sas", c("SEQN","HSAGEIR","HSSEX","AMP","CEP","CRP","APPSI","GHP","BUP","TCP"))
ex3 <- rdat("exam.dat", "exam.sas", c("SEQN","PEPMNK1R","MAPF12R"))
n3 <- merge(lab3, ex3, by = "SEQN", all.x = TRUE)
n3 <- within(n3, { age <- HSAGEIR; albumin <- 10 * nh(AMP, 88); creat <- 88.4 * nh(CEP, 88); crp <- nh(CRP, 88); lncrp <- log(crp); alp <- nh(APPSI, 8888)
  a1c <- nh(GHP, 88); bun <- nh(BUP, 888); tchol <- nh(TCP, 888); sbp <- nh(PEPMNK1R, 888); preg <- MAPF12R %in% 1 })
KM8 <- c("albumin","alp","bun","creat","lncrp","a1c","sbp","tchol")
# reference ranges for the homeostatic dysregulation reference sample (clinical reference ranges, this program's choice; C-reactive
# protein is not restricted because most NHANES III values sit at its lower reporting limit)
RNG <- list(albumin = c(35, 50), alp = c(37, 98), bun = c(2, 21), creat = c(53, 115), lncrp = c(-Inf, Inf), a1c = c(4, 5.6), sbp = c(90, 119.9), tchol = c(100, 199.9))
ref <- n3[n3$age >= 20 & n3$age <= 30 & !n3$preg & complete.cases(n3[, KM8]), ]
inr <- Reduce(`&`, lapply(KM8, function(v) ref[[v]] >= RNG[[v]][1] & ref[[v]] <= RNG[[v]][2])); ref <- ref[inr, ]
cfl <- min(n3$crp, na.rm = TRUE)   # NHANES III lower reporting limit: 1999-2010 CRP is floored there for homeostatic dysregulation
mu <- colMeans(ref[, KM8]); sdv <- apply(ref[, KM8], 2, sd); Zr <- scale(ref[, KM8], mu, sdv); Sinv <- solve(cov(Zr))
wcsv(data.frame(marker = KM8, low = sapply(RNG, `[`, 1), high = sapply(RNG, `[`, 2), mean = mu, sd = sdv, n_reference = nrow(ref), crp_floor_mg_dl = cfl), "hd_reference.csv")
kp <- read.csv(file.path(SCR, "kdm_parameters.csv")); kw <- setNames(kp$weight_per_unit, kp$marker)[KM8]
xk <- x[complete.cases(x[, KM8]), ]; cat("same-cohort sample", nrow(xk), "deaths", sum(xk$ev), "Black", sum(xk$bw == 1), "\n")
Mh <- as.matrix(xk[, KM8]); Mh[, "lncrp"] <- pmax(Mh[, "lncrp"], log(cfl)); Zh <- scale(Mh, mu, sdv)
SC <- list(PhenoAge = rowSums(TPm(xk)), KDM = drop(as.matrix(xk[, KM8]) %*% kw), HD = log(sqrt(rowSums((Zh %*% Sinv) * Zh))))
wsk <- function(v, w) { m <- weighted.mean(v, w); sdd <- sqrt(weighted.mean((v - m)^2, w)); weighted.mean(((v - m) / sdd)^3, w) }
DIS <- do.call(rbind, lapply(names(SC), function(cl) { v <- SC[[cl]]; q <- quantile(v, c(.01, .25, .5, .75, .99, .999)); top <- v > quantile(v, .99)
  data.frame(clock = cl, skewness_weighted = wsk(v, xk$wexam), p50 = q[[3]], iqr = q[[4]] - q[[2]], p99_minus_p50_over_iqr = (q[[5]] - q[[3]]) / (q[[4]] - q[[2]]),
             p999_minus_p50_over_iqr = (q[[6]] - q[[3]]) / (q[[4]] - q[[2]]), top1_n = sum(top), top1_black = sum(top & xk$bw == 1), top1_deaths = sum(xk$ev[top]),
             cor_with_phenoage = cor(v, SC$PhenoAge)) }))
wcsv(DIS, "clocks_distribution.csv")
keepk <- lapply(SC, function(v) as.numeric(v <= quantile(v, .99)))
SPC <- Sys.getenv("SM_CLOCK_SPECS", "S4,S0"); SPC <- strsplit(SPC, ",")[[1]]
BK <- list(); for (cl in names(SC)) for (sp in SPC) BK[[paste(cl, sp, sep = "_")]] <- make_spec(sp, SC[[cl]], xk, xk$wexam)(SC[[cl]])
btk <- bt   # same PSU multipliers: the same-cohort sample is a subset of the primary population
RK <- runB(function(i) { w <- wrep(xk, xk$wexam, i, btk); o <- c()
  for (cl in names(SC)) for (sp in SPC) { Z <- BK[[paste(cl, sp, sep = "_")]]
    r <- shape_one(xk, w, SC[[cl]], Z); o[paste0(cl, "_", sp, ".full.", names(r))] <- r
    r <- shape_one(xk, w * keepk[[cl]], SC[[cl]], Z, w * keepk[[cl]]); o[paste0(cl, "_", sp, ".trim.", names(r))] <- r }
  o }, "same-cohort clocks")
CK <- list(); add <- function(z) CK[[length(CK) + 1]] <<- z
for (cl in names(SC)) for (sp in SPC) { pre <- paste0(cl, "_", sp)
  for (fit in c("full", "trim")) { g <- function(q) RK[, paste0(pre, ".", fit, ".", q)]
    for (st in c("all", "black", "white")) {
      for (m in c("m0", "CL", "SL", "CF", "SF")) add(ci(g(paste0(m, ".", st)), clock = cl, spec = sp, fit = fit, standard = st, quantity = m))
      for (m in c("SL", "SF")) add(ci(100 * (g(paste0("m0.", st)) - g(paste0(m, ".", st))) / g(paste0("m0.", st)), clock = cl, spec = sp, fit = fit, standard = st, quantity = paste(m, "removed, %")))
      add(ci(g(paste0("SL.", st)) - g(paste0("SF.", st)), clock = cl, spec = sp, fit = fit, standard = st, quantity = "SL minus SF")) }
    for (q in c("SL.slopeB", "SL.slopeW", "SL.inter")) add(ci(g(q), clock = cl, spec = sp, fit = fit, standard = "", quantity = q))
    cols <- grep(paste0("^", pre, "\\.", fit, "\\.SF\\.bI\\."), colnames(RK), value = TRUE); wt <- wald(RK, cols)
    add(data.frame(clock = cl, spec = sp, fit = fit, standard = "", quantity = "Wald equal flexible curves: chisq, df, P", est = wt[["chisq"]], lo = wt[["df"]], hi = wt[["p"]]))
    wl <- wald(RK, paste0(pre, ".", fit, ".SL.inter"))
    add(data.frame(clock = cl, spec = sp, fit = fit, standard = "", quantity = "Wald equal linear slopes: chisq, df, P", est = wl[["chisq"]], lo = wl[["df"]], hi = wl[["p"]])) }
  for (st in c("all", "black", "white")) { g <- function(fit, m) RK[, paste0(pre, ".", fit, ".", m, ".", st)]
    add(ci((g("full", "SL") - g("full", "SF")) - (g("trim", "SL") - g("trim", "SF")), clock = cl, spec = sp, fit = "full minus trim", standard = st, quantity = "SL minus SF")) }
  add(ci(RK[, paste0(pre, ".full.SL.inter")] - RK[, paste0(pre, ".trim.SL.inter")], clock = cl, spec = sp, fit = "full minus trim", standard = "", quantity = "SL.inter")) }
CK <- do.call(rbind, CK); CK$n <- nrow(xk); CK$n_black <- sum(xk$bw == 1); CK$deaths <- sum(xk$ev); CK$replicates <- B; wcsv(CK, "clocks_samecohort.csv")
}
if ("4" %in% PARTS) {
# ================================================================ 4. age-inclusive Phenotypic Age: primary specification, with and without its highest 1%
pa <- pheno(x); fA <- make_spec("S4", pa, x, x$wexam); ZA <- fA(pa); keepA <- as.numeric(pa <= quantile(pa, .99))
cat("age-inclusive: powers", attr(fA, "powers"), "| top 1% removed", sum(keepA == 0), "\n")
RA4 <- runB(function(i) { w <- wrep(x, x$wexam, i, bt); o <- c()
  r <- shape_one(x, w, pa, ZA); o[paste0("full.", names(r))] <- r
  r <- shape_one(x, w * keepA, pa, ZA, w * keepA); o[paste0("trim.", names(r))] <- r; o }, "age-inclusive Phenotypic Age, top 1%")
AQ <- list(); add <- function(z) AQ[[length(AQ) + 1]] <<- z
for (fit in c("full", "trim")) { g <- function(q) RA4[, paste0(fit, ".", q)]
  for (st in c("all", "black", "white")) { for (m in c("m0", "SL", "SF")) add(ci(g(paste0(m, ".", st)), fit = fit, standard = st, quantity = m))
    add(ci(g(paste0("SL.", st)) - g(paste0("SF.", st)), fit = fit, standard = st, quantity = "SL minus SF")) }
  add(ci(g("SL.inter"), fit = fit, standard = "", quantity = "SL.inter")) }
for (st in c("all", "black", "white")) add(ci((RA4[, paste0("full.SL.", st)] - RA4[, paste0("full.SF.", st)]) - (RA4[, paste0("trim.SL.", st)] - RA4[, paste0("trim.SF.", st)]), fit = "full minus trim", standard = st, quantity = "SL minus SF"))
AQ <- do.call(rbind, AQ); AQ$powers <- paste(attr(fA, "powers"), collapse = ", "); AQ$n_removed <- sum(keepA == 0); wcsv(AQ, "agein_top1.csv")
}
wcsv(data.frame(block = names(FAILED), failed_replicates = unname(FAILED), replicates = B), paste0("tail_clocks_failed_replicates", if (identical(PARTS, "4")) "_part4" else "", ".csv"))
writeLines(capture.output(sessionInfo()), file.path(OUT, "tail_clocks_sessioninfo.txt"))
cat("All done", format(Sys.time() - t_start), "\n")
```
