## Supplementary figures and images for "How much of the Black–White mortality gap Phenotypic Age accounts for in race-specific linear Cox models depends on fewer than 100 adults with extreme scores"

### Fig1.pdf

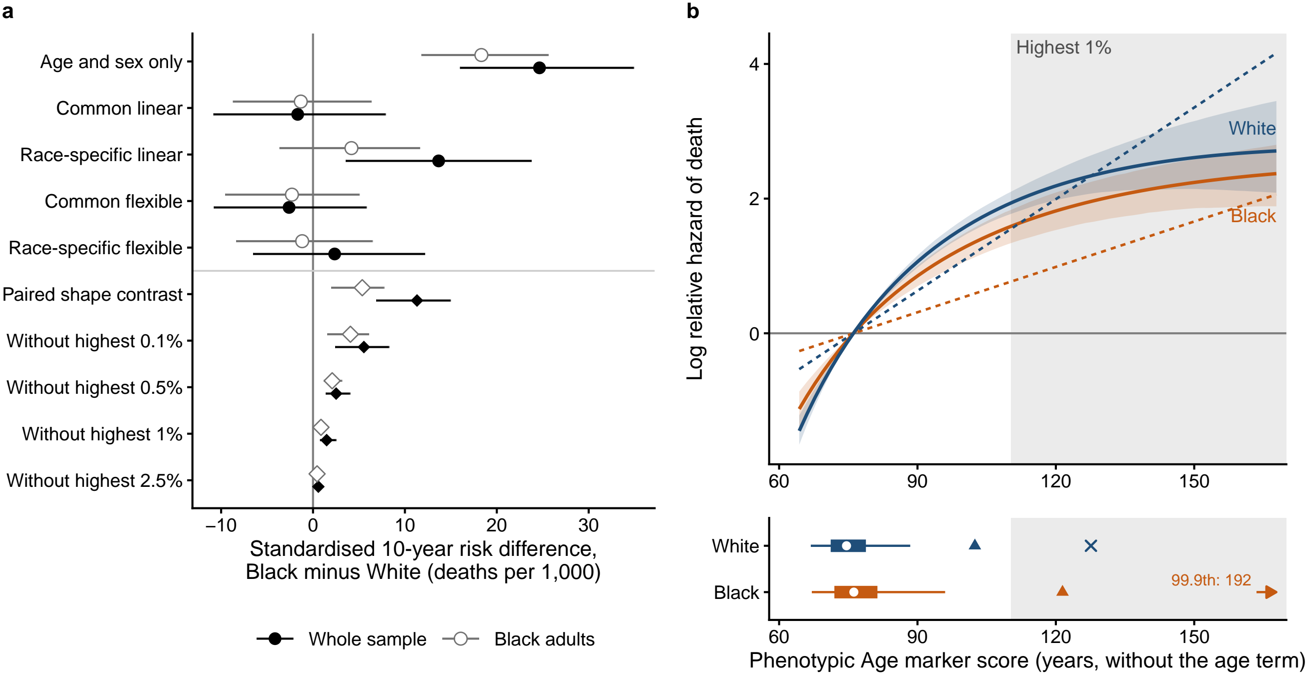

a
Age and sex only
Common linear
Race-specific linear
Common flexible
Race-specific flexible
Paired shape contrast
Without highest 0.1%
Without highest 0.5%
Without highest 1%
Without highest 2.5%
−10 0 10 20 30
Standardised 10-year risk difference,
Black minus White (deaths per 1,000)
Whole sample
Black adults
b
Log relative hazard of death
4
2
0
Highest 1%
White
Black
60 90 120 150
White
Black
99.9th: 192
60 90 120 150
Phenotypic Age marker score (years, without the age term)
